# seropredictor: an open-source tool for the joint estimation of antibody kinetics and time-since-infection from serological data

**DOI:** 10.64898/2026.12.07.26369621

**Authors:** Felicia Bongiovanni, Victor Yman, Lauren Smith, Jodie McVernon, Michael White, Jennifer A. Flegg, Ivo Mueller

**Affiliations:** The Walter and Eliza Hall Institute of Medical Research, Melbourne, Australia; Faculty of Medicine, Dentistry and Health Sciences, The University of Melbourne, Melbourne, Australia; Infectious Disease Epidemiology and Analytics Unit, Department of Global Health, Institut Pasteur, Université Paris-Cité, INSERM U1347, Paris, France; Division of Infectious Diseases, Department of Medicine Solna, Karolinska Institutet, Stockholm, Sweden; Department of Infectious Diseases, Södersjukhuset, Stockholm, Sweden; School of Mathematics and Statistics, The University of Melbourne, Melbourne, Australia; Department of Infectious Diseases, The University of Melbourne at the Peter Doherty Institute for Infection and Immunity, Melbourne, Australia; Victorian Infectious Diseases Reference Laboratory, The Royal Melbourne Hospital at the Peter Doherty Institute for Infection and Immunity, Melbourne, Australia

## Abstract

Serological measures of antibody titres can provide information on immunity to disease and allow for inference of time-since-infection (TSI). Traditional serological methods for characterising infection history do not account for individual variation in antibody titres, while current, more advanced methods can be less accessible because of complex algorithms or designs tailored to specific datasets and diseases. To address these challenges, we created an open-source R package called `seropredictor` that uses a hierarchical Bayesian framework in Stan, built on a mechanistic bi-phasic decay model to both infer antibody kinetic dynamics and estimate TSI for a cohort of individuals. Using two serological samples from patients with *Plasmodium falciparum* and typhoidal *Salmonella* infections, together with simulated data, we show that `seropredictor` reliably recovers TSI across pathogen types and different types of antibody measurement. Additionally, we outline potential sources of bias in estimates, such as sample timing, intervals between samples, and the choice of prior when predicting TSI. Our analysis outlines key considerations for users of `seropredictor` to ensure reliable TSI estimation. Our study highlights `seropredictor` as a robust and flexible tool adaptable to different diseases for accurately inferring infections even with limited serological data. This open-source framework helps users extract information on immune responses and the relationship between antibody levels and infection time, with potential applications for calculating epidemiological measures such as incidence and attack rate.

**Author summary:** Antibody levels in the blood indicate past exposure to a pathogen. By understanding the expected trajectory of antibodies over time, we can estimate, based on antibody measurements, how long ago an individual was infected. Several tools already exist to do this; however, most are tailored to specific diseases or use complex algorithms that make them less accessible. These features limit their widespread use and potential adoption in public health and infectious disease research. With this in mind, we developed an advanced statistical framework built using an industry-standard tool: Stan. Our open-source R package `seropredictor` includes this framework, along with detailed user guides, to improve access to tools that reliably estimate infection time based on antibody levels. We show that our tool is flexible and can be applied to different diseases to predict time since infection with limited data. Our framework can help researchers better understand antibody responses over time, potentially supporting vaccine scheduling, and can provide insight into disease prevalence in a population by estimating time-since-infection.

## Introduction

Serology, the study of antibody responses in the blood, is increasingly being used for diagnostics and surveillance to provide reliable clinical and epidemiological insights at the individual and population level [1–3]. Antibodies produced in response to infection can persist for months to years after a pathogen has been cleared, making them indicative of past exposure. A common use of serology is to identify seropositive individuals based on a pre-determined antibody threshold cut-off, which has been applied to the diagnosis of measles [4], hepatitis B [5], influenza [6], and Epstein-Barr virus [7]. Although a useful approach, a challenge in determining seropositivity through antibody cut-off values is that it may not account for individual-level variation in the antibody response due to factors such as age and infection history [8, 9]. Additionally, the determination of a seropositivity antibody threshold cut-off is heavily dependent on the choice of negative controls [9], which may differ between studies and result in seroprevalence estimates that are not directly comparable. Use of a single antibody threshold value can lead to missed infection cases, which has implications for treating individuals, and can also have epidemiological consequences, including underestimating past exposure or current susceptibility to a disease [10–13].

More advanced methods now account for individual-level variation in serological data and infer exposure history, going beyond binary seropositive/seronegative infection status. Time-since-infection (TSI) methods are a key advance in the literature that can quantify the probability that an individual was infected in a pre-defined discrete period of time [14–19], or estimate, in time units, how long ago an individual was likely infected [20–24]. Most TSI models inherently require some analysis of antibody kinetics after an infection event and rely on the assumption that antibody levels follow a predictable trajectory over time. A common approach to estimate TSI is supervised machine learning, particularly random forest algorithms [15, 16, 18, 19, 25–27]. Although random forest algorithms do not mechanistically model antibody kinetics over time, they do have the ability to capture complex, non-linear relationships between variables without requiring data to follow specific distribution assumptions [28, 29]. Therefore, random forest algorithms can infer the trajectory of antibody titres over time; however, this information is not explicitly provided to the user. Despite this, random forest classifiers have proven useful for identifying minimal sets of antigens that can serve as serological markers of past infection [15, 16, 18, 19, 25, 26].

Many other studies utilise Bayesian inference to infer the TSI for individuals from serological data [14, 20–24, 30–33]. A key component of all Bayesian methods of TSI inference is the mathematical modelling of antibody kinetics over time following an infection. The complexity of the antibody kinetics model differs across studies; some use simple exponential decay models, while others assume bi-phasic antibody decay, both of which provide different mechanistic insights into the antibody response. It is well-described in the literature that antibody decay follows a bi-phasic pattern [34–37], but given the challenges with model parameterisation as model complexity increases, several Bayesian methods for TSI inference tend to choose mono-phasic exponential decay models [22, 23, 30–32, 38]. This simplifies the TSI framework at the expense of biologically relevant mechanistic detail.

Great advances have been made in methods to probabilistically infer individuals’ TSI, but they are not without challenges. Some early methods for estimating TSI separated their approach into two stages: the inference of population-level model parameters to understand antibody kinetics over time and then applying population-level parameter estimates for the inference of TSI for individuals of interest [20, 33, 39]. Although this approach estimated disease incidence, it omitted the benefits of jointly estimating the two inference stages. Joint estimation, also known as joint modelling, can improve model identifiability, avoid bias from missing data or measurement error, and allow appropriate propagation of uncertainty to account for individual variation [21, 32, 40, 41], all of which can improve TSI estimation. More recent techniques utilise joint probability estimation for TSI inference [14, 21, 22, 32], many of which incorporate custom samplers to optimise efficiency. Although custom samplers can significantly improve computational efficiency [14, 21], they also limit the accessibility of TSI methods because of the expertise required to use the samplers effectively and adapt them to individual needs or data requirements. This can limit their widespread use and potential adoption to help inform public health decisions or provide epidemiological insight. Therefore, to improve the adoption of TSI methods, standardised, accessible tools are needed to provide reliable TSI inference.

Herein lies the motivation for our R package `seropredictor`. This open-source tool provides an accessible framework for the joint inference of antibody kinetics model parameters and TSI. The main approach developed in `seropredictor` uses a hierarchical Bayesian framework with a mechanistic bi-phasic decay model for the joint estimation of antibody kinetics for a longitudinal cohort and TSI for individuals of interest. Users can also use the package solely to model antibody kinetics without estimating TSI. An advantage of the joint estimation approach provided in `seropredictor` is that it offers users the ability to provide either a single serological sample or multiple serological samples for the individuals for whom they estimate the TSI, giving users flexibility when their data are limited. All approaches outlined were built using Stan [42], an industry-standard tool for probabilistic programming. We consider this a strong advantage of the `seropredictor` package; because accessibility is a key focus of the frameworks developed, Stan was an appropriate sampler given the abundance of training and online resources and its ease of use.

We use this study to introduce `seropredictor` and validate our framework through a simulation study and using two publicly available longitudinal serological datasets i) from returning travellers or migrants diagnosed with *Plasmodium falciparum* malaria in Sweden [43] and ii) from individuals infected with typhoidal *Salmonella* in Bangladesh [44]. We demonstrate the ability of `seropredictor` to recover both antibody kinetics model parameter estimates and individual TSI estimates, highlighting its potential to support reliable TSI inference.

## Methods

### Antibody kinetics modelling

Modelling of antibody kinetics is the core foundation of all `seropredictor` inference methods, as it is with all other TSI approaches based on Bayesian inference. We reason that a bi-phasic decay model [45] is best for balancing informative, mechanistic detail of immune dynamics while also ensuring parameter identifiability based on previous studies fitting the model to serological data obtained from Luminex multiplex assays [16, 25, 46, 47]. The bi-phasic decay model captures the kinetics of short-lived antibody-secreting cells (ASCs) *S*, long-lived ASCs *L*, and antibodies *A* over time *t*, measured in days. These are governed by a system of ordinary differential equations (ODEs),

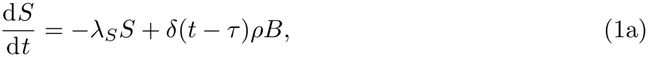

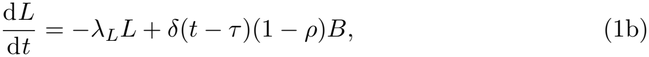

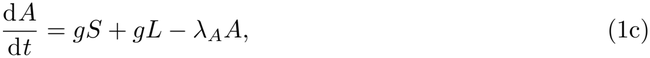

where *λ*_*S*_, *λ*_*L*_, and *λ*_*A*_ are the decay rates of short-lived ASCs, long-lived ASCs, and antibodies, respectively. The Dirac delta function *δ*(*t − τ*) represents the instantaneous production of ASCs at the time of exposure *τ* . *B* denotes the total increase in ASCs upon exposure and *ρ* is the proportion of this increase attributable to short-lived ASCs. *g* is the antibody secretion rate of both short-lived and long-lived ASCs. The decay rate for each immune component is related to its half-life by

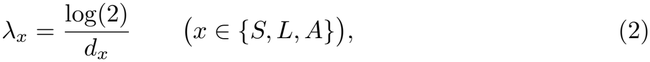

where *d*_*x*_ denotes the half-life of the component *x*. The initial conditions that accompany the ODEs (1) are

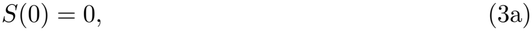

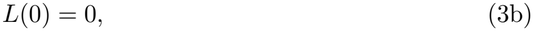

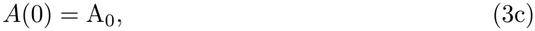

where A_0_ is the pre-existing level of antigen-specific antibodies. Solving these ODEs gives the total antibody titres through time,

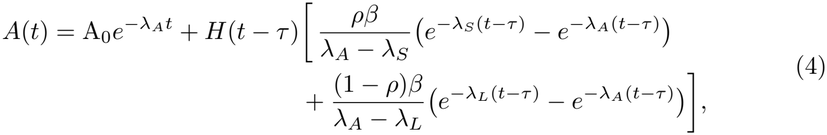

which captures the production and bi-phasic decay of antibodies. The antibody secretion rate *g* and total increase of ASCs *B* are estimated as one unit as they are not separately identifiable from the antibody data, so we define the parameter 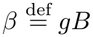.

The first term on the right-hand side of the equation, 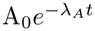, assumes that any pre-existing antibodies decay at the antibody half-life and have no ongoing production. The Heaviside function

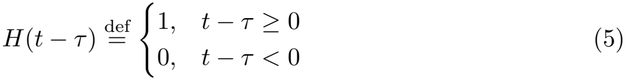

specifies that before exposure time *τ, H*(*t − τ* ) = 0, so there is only decay of any pre-existing antibodies and no new production of antibodies. We extend this to account for an individual having *E* exposures at known times *τ*_1_, …, *τ*_*E*_ and to evaluate the change in the increase of antibodies between exposures. Therefore, an individual with *E* exposures has antibody levels governed by

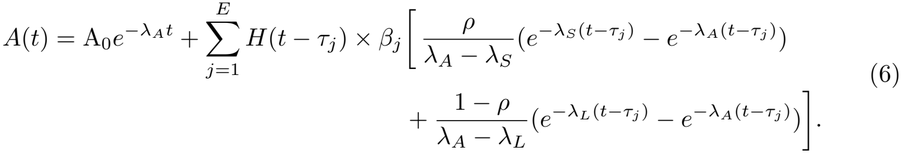

When incorporating multiple exposures into the model, we assume that there is no change in *ρ* or any half-lives between exposures, but *β* changes across exposures. It is also important to note that the model is additive for each exposure and there is no dependence on pre-existing antibodies or saturation. We make a final modification to the model. We approximate that any pre-existing antibodies that are present at *t* = 0 are maintained by long-lived ASCs, therefore assuming ongoing production by long-lived ASCs, and hence decay exponentially at rate *λ*_*L*_. To accommodate this, we modify the first term on the right-hand side of the equation in (6) to be

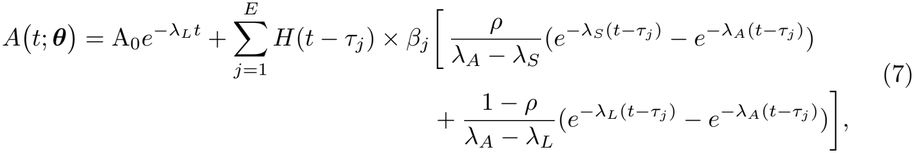

where we make the dependence on

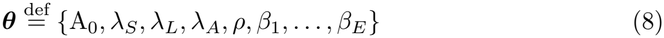

explicit.

### Fitting of model parameters to serological data

We implemented a Bayesian hierarchical modelling approach to estimate the model parameters from the bi-phasic decay model in (7) at both the population and the individual-level using observed antibody measurements to antigen *k* over known time points for *N* individuals. Let individual *i*, have *n*_*i*_ observations of antibody levels, denoted by

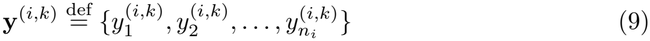

at known times

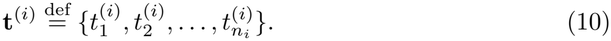

We define

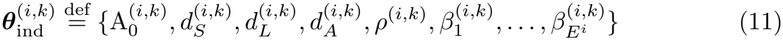

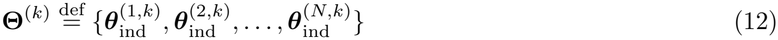

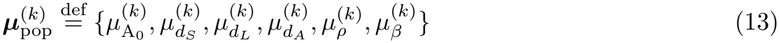

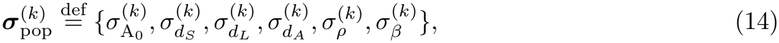

as the vectors containing the individual and population-level model parameters. The parameters *d*_*A*_, *d*_*S*_, and *d*_*L*_ are the half-lives for antibodies, short-lived ASCs, and long-lived ASCs, respectively. The descriptions of each parameter and their respective bounds can be found in S5 Table. We define the joint posterior distribution for all model parameters given the serological data of *N* individuals as

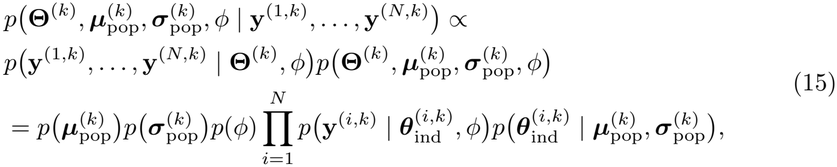

where *ϕ* represents the measurement error for the antibody titres and is jointly estimated from the data across all individuals and, in the case of multiple antigens, all antigens. It is assumed that for fixed *ϕ*, the variance of the observations is proportional to the model-predicted antibody level. That is, the larger the antibody level, the larger the variance. We also assume that antibody readings are conditionally independent and that *ϕ* is not antigen-specific.

In this first approach provided by `seropredictor`, users will be able to obtain informative mechanistic detail of the antibody response to a pathogen. This will allow for an understanding of the half-life of the antibody response, which has applications to determining the immune protection of individuals and the dynamics of humoral immunity. Users are able to set their own priors for 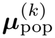 and 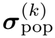 with default priors available. There are also functions available to explore key diagnostics such as effective sample size (ESS) and convergence 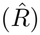 and to plot posterior estimates and posterior predictive distributions.

### Estimation of TSI from serological data

Now we consider a scenario where we have an individual, labelled individual *u*, for whom we want to estimate the TSI, *α*. We may have either one sample or multiple samples for individual *u* collected some time after an exposure event. From these samples, we assume multiple antibody measurements to multiple antigens can be obtained. We define the observed data collected for individual *u* as

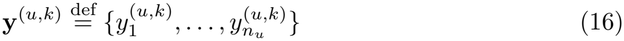

where *n*_*u*_ represents the number of samples for individual *u* which must be greater than 0. These samples are collected at known times

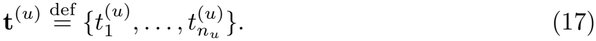

It is important to note that times **t**^(*u*)^ are relative to the time of first sample collection, not relative to the time of exposure. Therefore, in all cases, 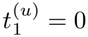 and any times thereafter are measured relative to 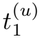. We also define individual-level model parameters of individual *u* to be

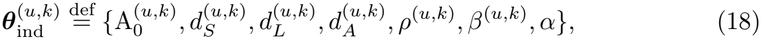

noting that we only consider one exposure for individual *u* and not multiple *β* as we are only concerned with the most recent infection. We modify the bi-phasic decay model in (7) to accommodate the estimation of *α* by adding it to the observed times to give

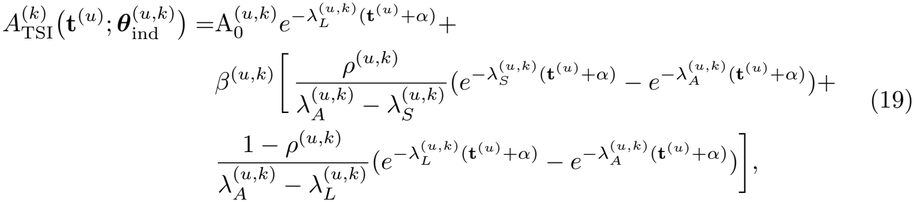

which is applied to individual *u*. Note that we also remove the Heaviside function given we assume an exposure occurs at *t* = 0 (true *t* = 0, not at the time of first sample collection). Given that individual *u* will have limited antibody data, it is necessary to have a population of *N* individuals with informative antibody data for which we estimate antibody kinetics model parameters at a population and individual-level. A key assumption when estimating the TSI for individual *u* is that they are representative of the cohort of *N* individuals with longitudinal data for which we only model the antibody kinetics. That is, if the longitudinal cohort is composed of adults infected with a specific strain of influenza, for example, we assume that individual *u* is also an adult infected with the same strain of influenza. We then jointly infer the individual-level and population-level parameters for the longitudinal cohort of *N* individuals and for individual *u* by modifying (15) as,

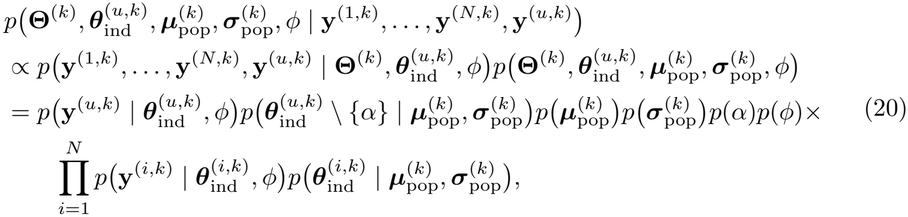

to describe the posterior distribution of all parameters for the longitudinal cohort and individual *u*. While we present (20) with TSI estimation for a single individual for clarity, this framework can be easily extended to estimate TSI for multiple individuals. The marginal distribution of *α* can then be extracted by integrating all other model parameters to give

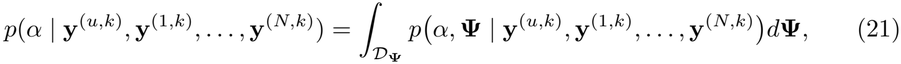

where 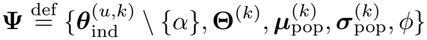 and *D*_**Ψ**_ denotes their support, which reflects the bounds of each parameter described in S5 Table. If requiring a single point estimate to report on the TSI for individual *u*, we recommend users to take the posterior median of the marginal distribution for *α*.

Using this approach, users will be able to obtain posterior estimates on antibody kinetics and TSI from the first sample collected for individual *u*. As with the modelling of antibody kinetics, users can set their own priors (with defaults available) and explore key diagnostics to check model performance. A key advantage to the Bayesian inference approaches outlined here is that it can infer mechanistic detail for individual *u* as we estimate their TSI. Therefore, we can also determine their antibody kinetics and propagate their antibody trajectory forward to forecast their immunity into the future and, potentially, determine how much longer they are protected from a disease.

An important consideration when using `seropredictor` is that, by default, we limit the estimation of TSI to be between 14 days and 730 days. We limit the lower bound to 14 days to try to ensure that we are only estimating TSI during the decay phase of the antibody response, as it is unlikely that we would capture someone during their rising phase. Additionally, given that there are two intersections of TSI along the antibody trajectory with a bi-phasic model (S2 Fig), to avoid a potentially bi-modal posterior distribution for *α*, we remove the exploration of the smallest mode. The upper limit of 730 days is chosen for identifiability of the TSI; as TSI increases, it becomes more difficult to estimate given that antibody levels will likely have completely decayed or plateaued at that point. Within our analysis we test the performance of three different priors on *α*: an uninformative, flat prior, a normal prior, and a gamma prior, as visualised in S3 Fig. We assessed the performance of TSI recovery across these priors to determine whether assuming infection history can aid TSI prediction. The normal prior and gamma prior assume that infection occurred within one year before sample collection; the normal prior is weakly informative and the gamma prior is more informative in this assumption.

### Case study: *Plasmodium falciparum* data

We utilised a publicly available dataset from Yman *et al*. (2022) [18] of individuals hospitalised at the Department of Infectious Diseases at Karolinska University Hospital in Stockholm, Sweden due to imported *Plasmodium falciparum* malaria [18]. The study population consisted of 24 individuals who experienced a primary infection with *P. falciparum* and 41 individuals who had previously been exposed to the parasite. Individuals were enrolled in the study at the time of diagnosis and were followed for up to a year with regular blood sampling at 0 and 10 days, 3 months, 6 months, and 12 months. All study participants received appropriate anti-malarial treatment. For the purposes of this study, we removed any individuals who had fewer than two samples, resulting in only 17 primary infected individuals and 30 previously exposed individuals suitable for analysis. We chose to model the primary infected and previously exposed individuals separately to account for the different exposure histories, and therefore, potential differences in immune responses.

Immunoglobulin G (IgG) antibody responses to 111 antigens were simultaneously measured using the KILchip v1.0 protein microarray [18, 48], with median fluorescent intensity (MFI) as the quantitative readout. Samples from malaria-naive adult northern European donors with no history of travel to malaria-endemic countries were included as negative controls. Of the 111 antigens used in the study, we down-selected 13 antigens based on a previous study identifying antigens informative of recent exposure to *P. falciparum* [18] and cross-referenced those with current vaccine candidates [49–52]. These antigens were GAMA, PTEX150, MSP8, PF3D7_1136200, PF3D7_0206200, MSP10, PFSEA1, PF10_0166, MSRP4, ASP, MSP1_19, EBA175, and AMA1.

For each individual in the naive and previously exposed *P. falciparum* cohorts, we randomly selected two time points greater than 14 days from their longitudinal data to estimate TSI. We tested on sample times greater than 14 days to ensure that the antibody response was in its decay phase, as it is unlikely to capture individuals in the rising phase of their antibody response in reality. For the down-selected antigens above, we tested on combinations of 1, 2, 4, 6, 8, 10, 12, 13 antigens and assessed their accuracy in estimating TSI with a single sample. For combinations of 4, 6, 8, 10, 12 antigens, we extended upon the top 10 antigen combinations from the previous combination (e.g., for combinations of four antigens, we took the top 10 of two antigen combinations and then added onto those) based on the median absolute error of TSI inference. This was to assist with computational efficiency, as the number of model runs reached *>* 15, 000 for some combinations (S6 Table, S7 Table). For each model run, we used a leave-one-out approach and removed one individual from the study population and used one or both of their randomly selected time points to estimate the TSI, so we then had *N −* 1 individuals in the longitudinal cohort.

For the modelling of antibody kinetics of the *N −* 1 individuals in the longitudinal cohort, we assume 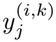—the *j*-th antibody measurement observation to antigen *k* of the *i*-th individual at time 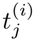—follows a LogNormal distribution [18] with a location and scale parameterisation, having a likelihood of

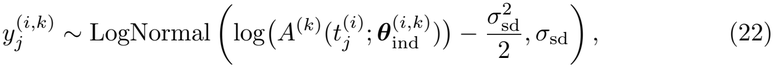

where 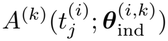 is the model-predicted antibody titre from (7) and *σ*_sd_ is the log-scale standard deviation jointly estimated from the data. The term 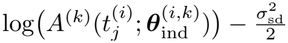 ensures that the model-predicted antibody titre is equal to 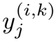 the arithmetic mean of *y*_*j*_^(*i,k*)^. As part of the joint probability estimation approach, we concurrently calculate the likelihood of obtaining the observed data for individual *u* that we are estimating TSI for. Here, we also assume a LogNormal distribution, with the likelihood for the *j*-th antibody measurement for antigen *k* being

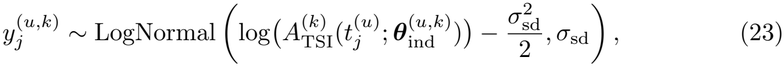

where 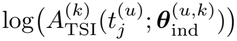 is the model-predicted antibody level derived from (19). We can incorporate these assumptions about the likelihood into our joint probability distribution in (20) to give

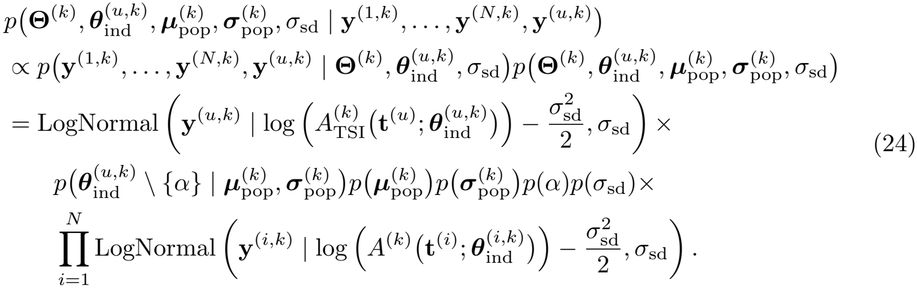

When using the antibody response to *K* antigens, the joint distribution in (24) is extended to become,

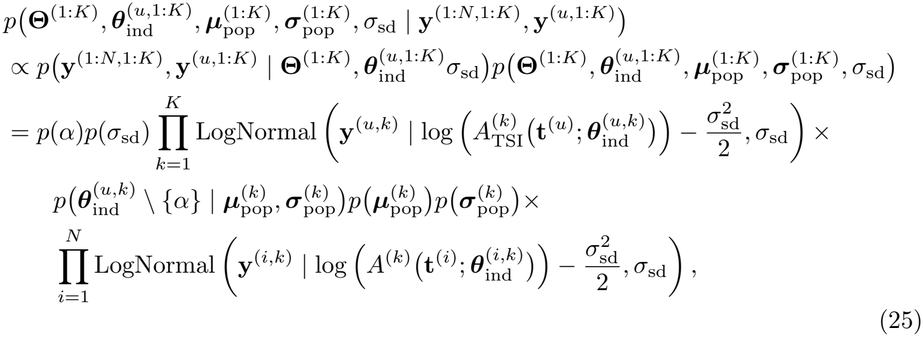

noting that *α* and *σ*_sd_ are the only two parameters that are not antigen or individual-specific. The priors chosen for each of the model parameters for the *P. falciparum* analysis are listed in S8 Table.

### Case study: typhoidal *Salmonella* data

We utilised a publicly available dataset from Aiemjoy *et al*. (2022) [44] that contains longitudinal studies for cohorts with blood-culture confirmed typhoidal *Salmonella* infections from Bangladesh, Nepal, Pakistan, and Ghana. For the purposes of this study we only used data from Bangladesh and we only considered samples of *Salmonella enterica* serovar Typhi (*S*. Typhi), not *Salmonella enterica* serovar paratyphi A. These choices were made purely for the purposes of efficiency. This gave us a study population of 351 individuals, of which 160 were under the age of 5, 189 were 5–15 years old, and two were over 15 years of age. Patients were enrolled in the study at Dhaka Shishu Hospital in Dhaka, Bangladesh, upon diagnosis of blood culture-confirmed enteric fever [44]. Samples were collected at enrolment and then at 28 days, 3 months, 6 months, 12 months, and 18 months post-enrolment [44]. Available in the data is both IgG and immunoglobulin A (IgA) antibody responses to the two antigens haemolysin E (HlyE) and *S*. Typhi lipopolysaccharide (LPS) which were quantified using enzyme-linked immunosorbent assays (ELISAs) and measured in optical density [44].

To ensure we had sufficient longitudinal data for each individual to inform antibody kinetics, we removed any individuals that had fewer than three samples collected during the study period. Following the protocol by Aiemjoy *et al*. (2022) [44], we removed any individuals that had a suspected reinfection during the study period based on a 3-fold increase in antibody titre across either both antigens or both antibody classes. This left us with a remaining 70 individuals under the age of 5, 82 individuals aged 5–15 years old, and only one individual over 15 years old. We considered it important to model the antibody kinetics for individuals stratified by age group (*<* 5 years old, 5–15 years old, *>* 15 years old) given the repertoire and maturation of key cell populations that contribute to humoral immunity varies across age which could result in differences in the antibody response across the groups [53, 53–55]. Given there was only one individual over 15 years old we did not find it feasible to model their kinetics. Therefore, for our longitudinal cohort, we had a final count of 152 individuals spread across the two age groups.

To extract our samples to estimate TSI with, we followed the same filtering procedure for the Bangladesh *Salmonella* Typhi serotype data as previously outlined to remove potential reinfections, however, we did not remove individuals with fewer than three samples. Instead, we filtered the data to remove any individuals that were missing data for any antigen or antibody class, which was not performed for the longitudinal data. Given the low number of antigens and antibody classes available, we planned on using both antigens and both antibody classes for estimating TSI, so we had to remove individuals that had missing antibody titres for either of those antigens or classes. We then randomly selected two samples per individual, each sample needing to be between 14 days and 730 days. This gave us a total of 124 individuals (therefore, 248 samples) to estimate TSI for, of which 57 individuals were under five years old and 67 individuals were aged 5–15 years old.

As with the *P. falciparum* data, we conducted a leave-one-out approach to remove an individual from the study population to estimate the TSI for to test our approach. We assumed that the measured antibody data from this study followed a LogNormal distribution and followed the same likelihood for the modelling of antibody kinetics and for TSI estimates as outlined in (22) and (23), respectively. Therefore, our joint probability distribution for the typhoid data was the same as outlined in (24). The priors chosen for each of the model parameters for this analysis are listed in S9 Table.

### Inference

All inference for antibody kinetics model parameter fitting and estimation of TSI was conducted with `rstan` (version 2.32.7). Information about the values set for the sampler parameters and the number of iterations and chains used for each cohort is available in Table 1.

**Table 1.**
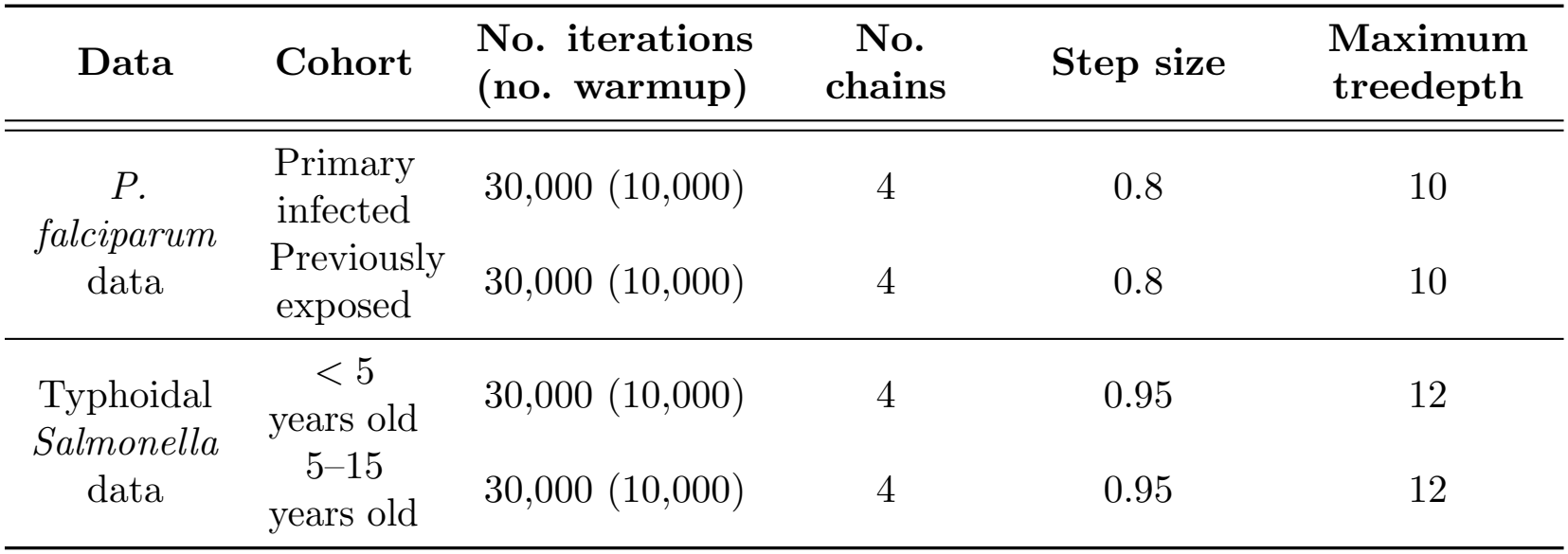
The settings used for the sampling parameters for Stan fits.

| **Data** | **Cohort** | **No. iterations (no. warmup)** | **No. chains** | **Step size** | **Maximum treedepth** |
|---|---|---|---|---|---|
| *P. falciparum* data | Primary infected | 30,000 (10,000) | 4 | 0.8 | 10 |
|  | Previously exposed | 30,000 (10,000) | 4 | 0.8 | 10 |
| Typhoidal *Salmonella* data | < 5 years old | 30,000 (10,000) | 4 | 0.95 | 12 |
|  | 5–15 years old | 30,000 (10,000) | 4 | 0.95 | 12 |

### Analysis of model results

To determine the optimal antigen combination for *P. falciparum* cohorts and the optimal antibody classes for the typhoid cohorts to recover TSI, we calculated the median absolute error of all posterior draws of *α* from the true TSI for each individual sample time. Therefore, for *M* posterior draws of *α*,

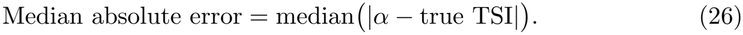

We calculated the continuous ranked probability score (CRPS) for the posterior estimates of *α* using the `crps_sample` function in the `scoringRules` R package (version 1.1.3) and the bias score using the `bias_sample` function in the `scoringutils` R package (version 2.2.0). We calculated CRPS and bias using TSI estimates from the empirical data cohorts collectively (i.e., not calculating scores for each cohort separately). We calculated CRPS and bias for TSI estimates from one serological sample and two serological samples separately. To assess how TSI prediction performance may change over time, we calculated CRPS and bias from estimates stratified by whether the true TSI was within 12 months or more than 12 months before sample time.

To characterise how estimation bias varies with true TSI, we fit a Bayesian generalised additive model of error (posterior median TSI minus true TSI) as a smooth function of true TSI. This was done across all empirical data cohorts collectively. We additionally modelled residual variance as a smooth function of true TSI, to assess whether the spread of estimation error changes across the TSI range. We used posterior median TSI rather than a subset of TSI samples because, even with only 200 posterior TSI samples per individual sample time, which is not fully representative of the posterior distribution, fitting the model was too computationally expensive. The Bayesian generalised additive model was fit using the `brm` function within the `brms` R package (version 2.23.0). We used four chains with 10,000 iterations, with 2,000 as warm-up. We increased the sampling parameter step size (adapt_delta) to 0.999 and the maximum tree depth to 12 to ensure chain convergence.

The posterior predictive median and 95% posterior predictive intervals shown in the plots were obtained by first simulating the posterior predictive distribution over a grid of sample times and then, at each time, computing the median and the 95% posterior predictive interval (2.5% and 97.5% quantiles) of the simulated draws. Credible intervals for posterior parameter estimates were calculated using the `ci` function within the `bayestestR` R package (version 0.15.0).

To demonstrate the use case of aggregating the individual TSI estimates at a population level, we simulated outbreaks for individuals in the *P. falciparum* and typhoid data. Given the lower number of individuals in the *P. falciparum* dataset, we simulated only one outbreak, and simulated two waves for all individuals in the typhoidal *Salmonella* dataset. We assigned 30% of typhoid individuals to wave one and 70% to wave two. We simulated three different outbreak scenarios, keeping the timing of peak incidence constant across simulations but varying the standard deviation to generate outbreaks with different rates of increase and subsequent decline in the incidence of infection. Details on the probability distribution used to sample and assign individuals a day of infection during each outbreak wave are provided in S10 Table. After each individual was assigned an infection day during the outbreak, we binned the simulated “true” number of cases over two-week periods from the first infection day to the last infection day. We then used the *M* posterior estimates for *α* for each individual to calculate the estimated case counts. For each *m*-th posterior draw, we treated the draw as one possible outbreak wave across all individuals and counted how many individuals fell into each fortnightly bin based on their *m*-th estimated TSI. After calculating this for all *M* draws, we computed the mean number of individuals (i.e., cases) in each bin and the 2.5% and 97.5% quantiles to obtain the average number of estimated cases over the outbreak duration and the 95% quantile interval. Similarly, to calculate the cumulative proportion of infections over the full duration of the outbreaks, we computed the cumulative sum of individuals infected for each *m*-th draw of *α*, then calculated the mean and the 2.5% and 97.5% quantiles of the cumulative sum across the duration of the outbreak.

## Results

We tested the reliability and robustness of `seropredictor` in recovering TSI across two empirical datasets stratified into four cohorts, applying our statistical framework to each cohort separately. We stratified the *P. falciparum* data based on infection history (first infection or evidence of previous exposure) and the typhoidal *Salmonella* data based on age (*<* 5 years old or 5–15 years old). The *P. falciparum* data had the fewest individuals in the available cohorts, with only a maximum of 30 study participants in the previously exposed cohort (Table 2). Although the typhoidal *Salmonella* data from Bangladesh had a lower median number of samples per individual (4 samples) compared to the *P. falciparum* data (5 samples), it included more individuals (Table 2). The simulated data had a higher median number of samples per individual (7.5) and a wider range of samples available per individual (Table 2). Overall, the median follow-up time for an individual across the cohorts was around 12 months, except for the typhoid *<* 5-year-old cohort, which had a median study follow-up of 454 days (Table 2), indicating that there is data to observe long-lived dynamics over time. There were only small sample sizes available that met our criteria to estimate TSI for the *P. falciparum* data (samples needed to be between 14 and 730 days), as shown in Table 2, whereas we had over 100 samples to test our framework on for the typhoid data. We also created a simulated dataset to apply `seropredictor` to and support results from the empirical data. Details on the creation and analysis of the simulated data are provided in Case study: simulated data.

**Table 2.**
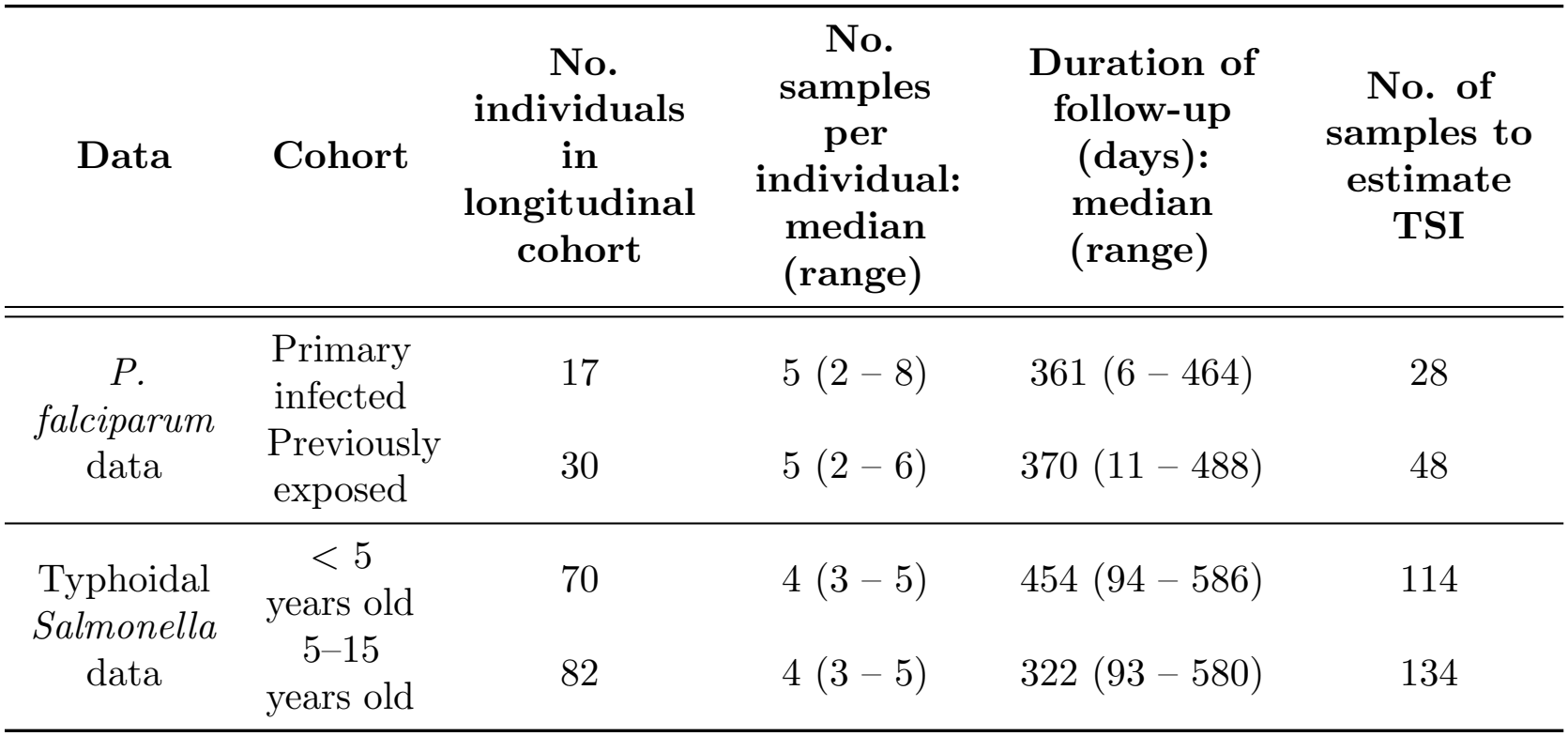
A summary of the key characteristics of the different longitudinal cohorts used to test the performance of seropredictor.

Sample distribution over time in our cohorts was quite sparse in the empirical data, as shown across the four cohorts in Fig. 1. The majority of samples collected for both the *P. falciparum* and typhoidal *Salmonella* data were within 100 days of study enrolment, whereas after 100 days, data become sparse and samples were limited. It is also evident from Fig. 1 that some individuals from both *P. falciparum* cohorts already had high levels of antibody titres upon enrolment, indicating that study enrolment did not coincide with the true start of exposure. This was also evident among some individuals in the typhoid data. Data sparsity and delayed enrolment were important considerations when assessing the challenges the `seropredictor` framework must overcome. These considerations were less of a concern for the simulated data, where we simulated all individuals having an exposure at *t* = 0 (S4 Fig). Another consideration to highlight is that there appeared to be several individuals in subplots Fig. 1C and Fig. 1D that were low responders for which antibody responses remained “flat” for the duration of the study and provided limited information on TSI. This may make it difficult to obtain adequate antibody information from these individuals to inform model parameters and to estimate their TSI.

**Fig 1.**
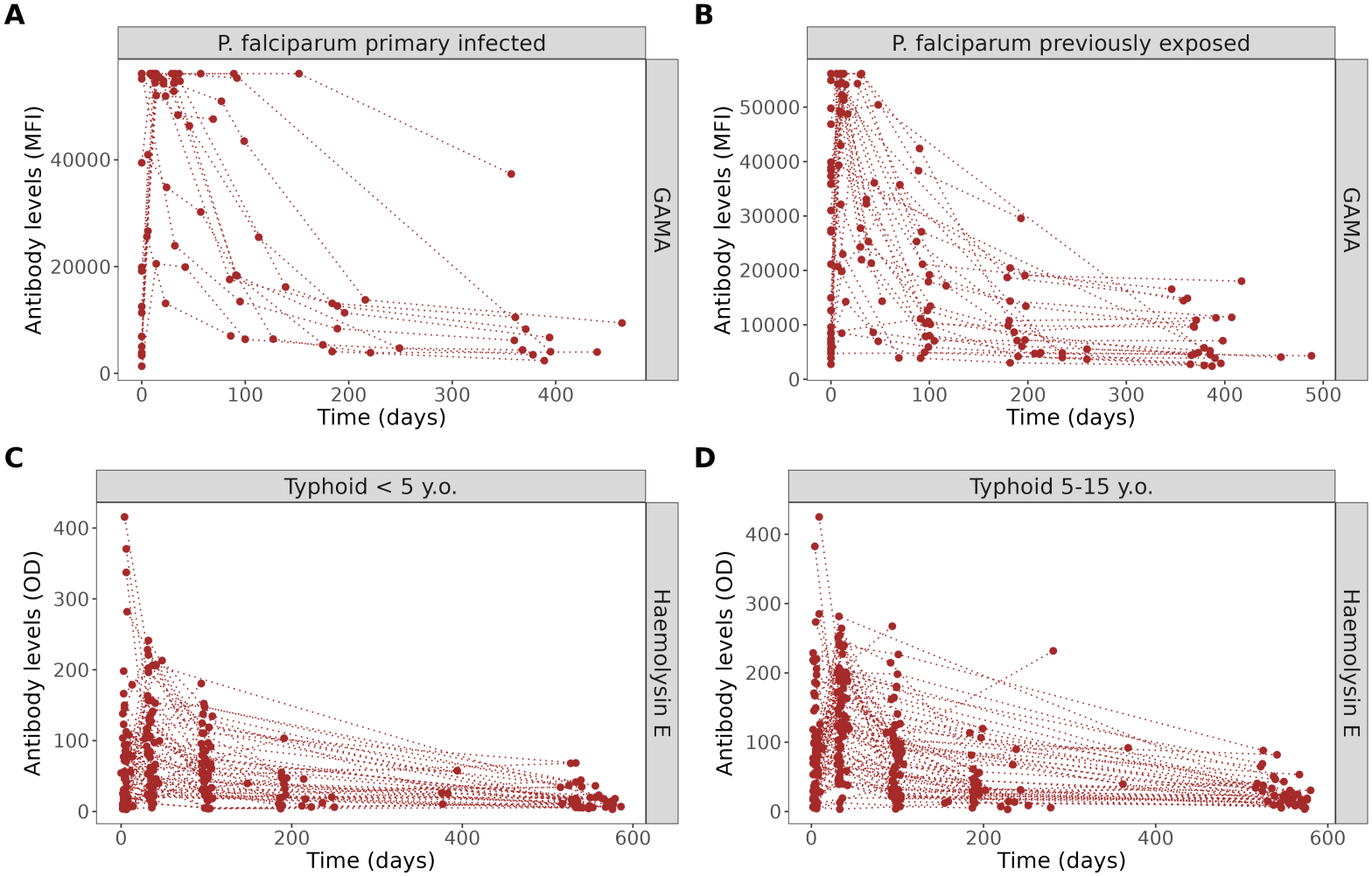
The IgG antibody kinetics for the *P. falciparum* primary infected (subplot A) and previously exposed (subplot B) cohorts and for the typhoidal *Salmonella* under five years old (subplot C) and 5–15 years old cohorts (subplot D). The IgG response to a single antigen for each cohort, labelled on the right side of each subplot, is shown for each individual in the longitudinal cohort used for modelling antibody kinetics. Dots represent the sample time points and antibody measurements available in the data, while the dotted lines group samples for each individual.

### Recovery of TSI with one serological sample versus two serological samples

The first step in our analysis was to identify which antigen combination, or antibody class in the case of the typhoid data, performed best under our default framework: the uninformative, flat prior for the TSI parameter, *α*, when estimating TSI from a single sample. We narrowed antigen combinations based on the uninformative, flat prior to understand, as a baseline, how the model recovered TSI using only a single sample. We used a single serological sample so we could later compare performance with two samples. We acknowledge that nuance may be lost in this approach; some antigen combinations may work better for recent infection than older infections, but the key idea was to get a general sense of the best-performing combination to move forward with and base our modelling on. Based on the median absolute error in recovering TSI, the top antigen combinations were the eight antigen combination for the primary infected *P. falciparum* cohort (S5 Fig, S11 Table), the ten antigen combination for the previously exposed *P. falciparum* cohort (S5 Fig, S12 Table), both IgG and IgA together for both typhoid data cohorts (S6 Fig), and all five hypothetical antigens for the simulated data (S7 Fig).

We assessed the performance of all top antigen combinations under uninformative, normal, and gamma priors on *α* when we used a single serological sample to estimate TSI and compared it with the use of two samples for TSI estimation. Fig. 2 visualises these results: subplot A shows TSI estimates from use of a single sample, and subplot B shows estimates from use of two samples. The greatest deviation of the posterior median TSI estimate from the true TSI occurred with the uninformative prior for *α* using a single sample, particularly for both typhoid cohorts, shown in the left panel of Fig. 2. Performance appeared to improve when placing the normal prior on *α*, as seen in the middle panel of Fig. 2A, particularly for samples where true TSI was within one year. This is reflected in the CRPS, which decreases from 76.38 for the uninformative prior to 49 for the normal prior, and bias reduces from 0.38 for the uninformative prior to 0.3 for the normal prior, when true TSI is within one year (Table 3). However, samples where the true TSI was *≥* 12 months were greatly underestimated when the normal prior was placed on *α*, as shown by the increase in bias scores and CRPS in Table 3. This pattern of priors negatively impacting performance for samples where true TSI was *≥* 12 months continues with the gamma prior in the right panel of Fig. 2A, where the posterior median TSI deviates substantially from the true TSI. With the gamma prior, samples with a true TSI within one year had lower CRPS and reduced bias than with the normal prior. Still, samples with a true TSI over one year had a higher error and bias compared to the normal prior (Table 3). We also observed similar results with simulated data, with TSI estimation worsening under the normal and gamma priors from a single sample when true TSI was *≥* 12 months (S8 Fig, S13 Table).

**Table 3.** The continuous ranked probability score and bias score, averaged across all individuals and samples, for the different priors placed on *α* when estimating samples with a true TSI within 12 months or over 12 months. Scores were calculated based on whether a single serological sample or two serological samples were used to infer TSI.

| **True time-since-infection** | **Data used to estimate TSI** | **Uninformative prior** | **Normal prior** | **Gamma prior** |
|---|---|---|---|---|
| *Continuous ranked probability score* |  |  |  |  |
| < 12 months | One sample | 76.38 | 49 | 34.95 |
|  | Two samples | 59.53 | 42.85 | 29.68 |
| ≥ 12 months | One sample | 93.77 | 170.19 | 241.57 |
|  | Two samples | 52.66 | 38.45 | 27.9 |
| *Bias* |  |  |  |  |
| < 12 months | One sample | 0.38 | 0.3 | 0.17 |
|  | Two samples | 0.34 | 0.31 | 0.27 |
| ≥ 12 months | One sample | -0.4 | -0.85 | -0.94 |
|  | Two samples | 0.38 | 0.33 | 0.26 |

**Fig 2.**
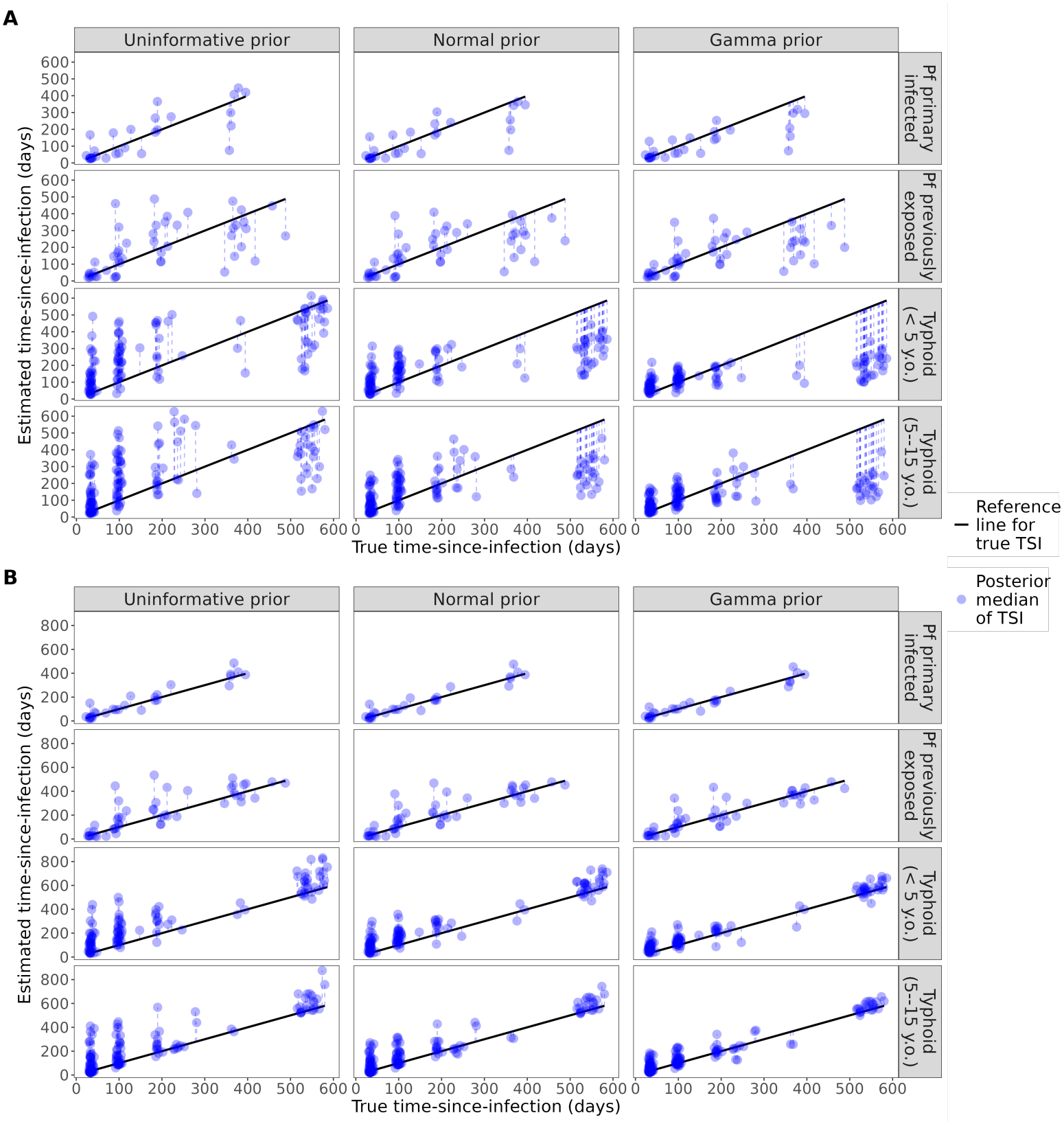
The posterior median TSI plotted against the known TSI across the different priors for *α* when estimating TSI based on a single serological sample (subplot A) and two serological samples (subplot B). Plots are faceted by cohort (labelled on the right) and the prior placed on *α* (labelled at the top). Each blue dot represents a distinct individual and sample time. Vertical dashed blue lines connect individual median TSI estimates to their true TSI on the reference line.

We compared the performance of `seropredictor` in recovering TSI when using two sample points to the results when using a single sample and observed a slight performance improvement when true TSI lies within 12 months (Fig. 2B). This coincides with lower CRPS across all priors on *α* when using two sample points, with the lowest CRPS being for the gamma prior with a score of 29.68 (Table 3). However, bias appeared to increase when moving from a single sample to two serological samples, minimally for the normal prior but more so for the gamma prior (Table 3). A significant improvement was made when using two samples for estimates where the true TSI lies *≥* 12 months, which can be seen visually in Fig. 2B, as posterior median estimates of TSI remain closer to the true TSI rather than being underestimated, as seen for the single serological sample in Fig. 2A. This was reflected in significantly reduced CRPS when moving from a single sample to two samples, with the CRPS for both the normal prior and gamma prior reduced by over 100 days (Table 3). Bias also reduced substantially when moving from a single sample to two serological samples *≥* 12 months; one serological sample showed strongly negative bias in Table 3, and using two sample points per individual made bias slightly positive. We observed similar performance improvements when estimating TSI with a single sample compared to two samples in our simulated data (S8 Fig, S13 Table), indicating better accuracy and calibration when using two serological samples compared to one.

### Accuracy in estimating TSI changes over time

Our analysis of CRPS and bias showed that TSI estimation error varies over time using both one serological sample and two serological samples, so we investigated the relationship between TSI prediction error and true TSI. In Fig. 3, we share results from modelling the relationship between estimation error and true TSI using a Bayesian generalised additive model to characterise the average bias trend across the range of true TSI. Results using a single sample for TSI prediction show in Fig. 3 an overall trend of overestimation when true TSI is near the expected peak of the antibody response, followed by underestimation as true TSI grows. The key difference across the priors on *α* is the error magnitude and the point at which true TSI begins to be underestimated. The magnitude of TSI overestimation decreased from the uninformative prior to the normal and gamma priors; however, underestimation increased greatly across the priors, particularly after a true TSI of 400 days. With the uninformative prior, the model, on average, overestimates TSI until a true TSI of about 350 days before underestimation begins; with the normal prior, this decreases to about 250 days, and with the gamma prior, to about 150 days. Therefore, the results in Fig. 3 indicate that the normal and gamma priors on *α* may be beneficial for TSI estimation when true TSI is near the peak of the antibody response (under 100 days), but can lead to substantial underestimation of TSI as true TSI increases. This is also seen from results of applying the Bayesian generalised additive model to the simulated data in S9 Fig. This is possibly reflective of uncertainty in individual TSI posteriors increasing as true TSI does, as seen for the typhoid data (S10 Fig, S11 Fig), the *P. falciparum* data (S12 Fig, S13 Fig), and simulated data (S14 Fig). We also observed increased uncertainty in the average TSI prediction error as true TSI increased from about 200 days to 500 days. Given that this increase in the 95% credible interval occurs across all priors and also appears in the two sample analysis in the bottom row of Fig. 3, we reason that it may be due to the limited number of samples in that range of true TSI, leading to less information to guide the model.

**Fig 3.**
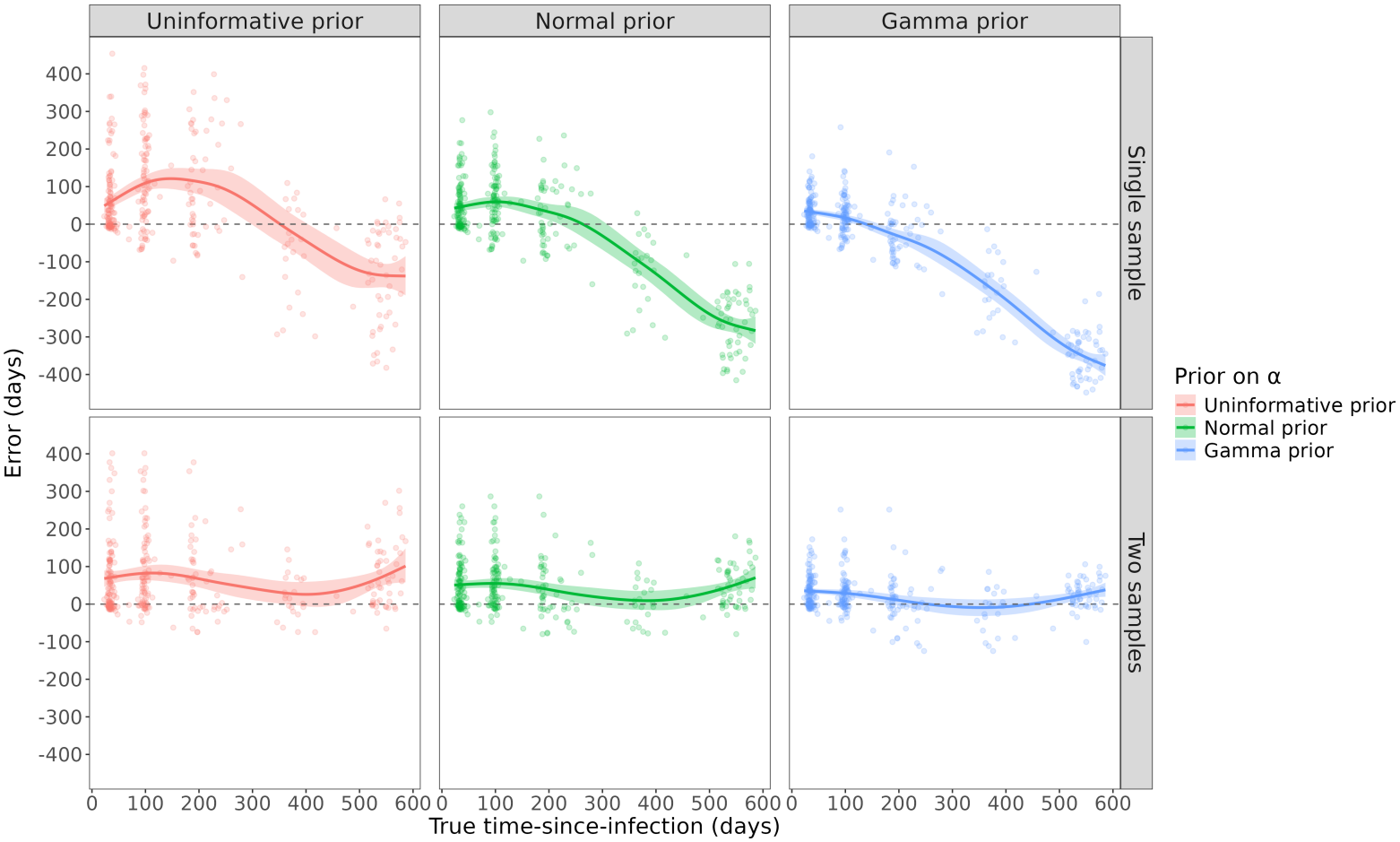
The average population-level trend of the relationship between estimation error and true TSI for all individuals across the *Plasmodium falciparum* and typhoidal *Salmonella* cohorts, as characterised by a Bayesian generalised additive model. The solid line represents the average error across the range of true TSI and the ribbon represents the 95% credible interval of the estimated average error. Dots represent the median posterior estimated TSI for each individual sample time. The plot is faceted and coloured based on the prior placed on *α* and separated by analysis using a single serological sample or two serological samples.

When we used two samples to infer TSI, we observed a significant reduction in error and more reliable TSI estimates. The population-level error fluctuated minimally over time, as shown in the bottom facet of Fig. 3, with reduced bias at the extremes of early true TSI values and late (over one year) true TSI values. Overall, we see little underestimation when estimating TSI with two samples. However, we observe slightly higher overestimation for samples estimated using two samples with a true TSI under 200 days and over 500 days than for samples within 200–500 days in Fig. 3. The minimisation of the average error when using two serological samples may reflect more information being available to infer individual kinetics, which could decrease uncertainty in individual TSI estimates, as seen for the typhoid data (S15 Fig, S16 Fig) and the *P. falciparum* data (S17 Fig, S18 Fig). While results from all priors yield more accurate estimates, the gamma prior most closely recovers the true TSI. This differs from the simulated data, where the normal prior appears to yield estimates closer to the true TSI than the gamma prior (S9 Fig), consistent with our CRPS and bias results in S13 Table. This difference may be explained by sample size or sample spread between the empirical and simulated data. Sample size is a less likely explanation, given that the simulated data contains only about 80 more samples to estimate TSI than the empirical data cumulatively. However, in the empirical data, samples were collected on a rigid study schedule, so most samples either fall early in our true TSI range (*<* 100 days) or much later, at *>* 365 days. Therefore, when using two samples for individuals in the empirical data, most would have their first sample early in their decay phase and a much later one, providing information on antibody decay. The simulated data had a much more diverse spread of true TSI, as shown by the spread of raw data in (S9 Fig); therefore, the two samples collected for each individual would vary more and might not capture pivotal points such as the early decay phase. This may also explain why uncertainty in individual TSI estimates does not appear to decrease as significantly when using two samples for the simulated data (S19 Fig) as shown for the empirical data. Therefore, we observe overall improved performance in recovering true TSI when estimating TSI with two samples, across all priors placed on *α*. Our comparison of the empirical and simulated data indicates that the timing and distribution of samples used for the two serological samples to predict TSI can affect estimation accuracy and determine how much improvement is ultimately gained.

### Correlation between the timing of sample collection and accuracy in estimating TSI

Although two serological samples clearly improved TSI estimation, evidence suggests that sample timing affected performance. The timing of the first sample of the two serological samples appeared to be quite important, with an evident positive correlation between median absolute error and sample timing that is more obvious in results from the simulated data (S20 FigA) than with the empirical data (Fig. 4A). The correlation is evident with the *P. falciparum* data in Fig. 4A but is obscured by the high error anomaly in the typhoid data, despite the early sample times. Further investigation indicated that this error may reflect individual variation in antibody titres within the typhoid data; individuals with the highest median absolute error in estimating TSI had the lowest antibody titres when antibody titres were expected to peak, particularly for IgA (S21 Fig), which could reflect antigens being non-immunogenic for some individuals. This indicates that sample timing is not the only important factor in TSI estimation performance; how informative individual antibody titres are, and how much they deviate from the expected trajectory of the antibody response, can also strongly affect TSI recovery. We also observed a decrease in median absolute error across priors on *α*, with the gamma prior yielding the lowest overall error compared with the uninformative and normal priors, consistent with previous results showing that the gamma prior improves performance the most for the empirical data.

**Fig 4.**
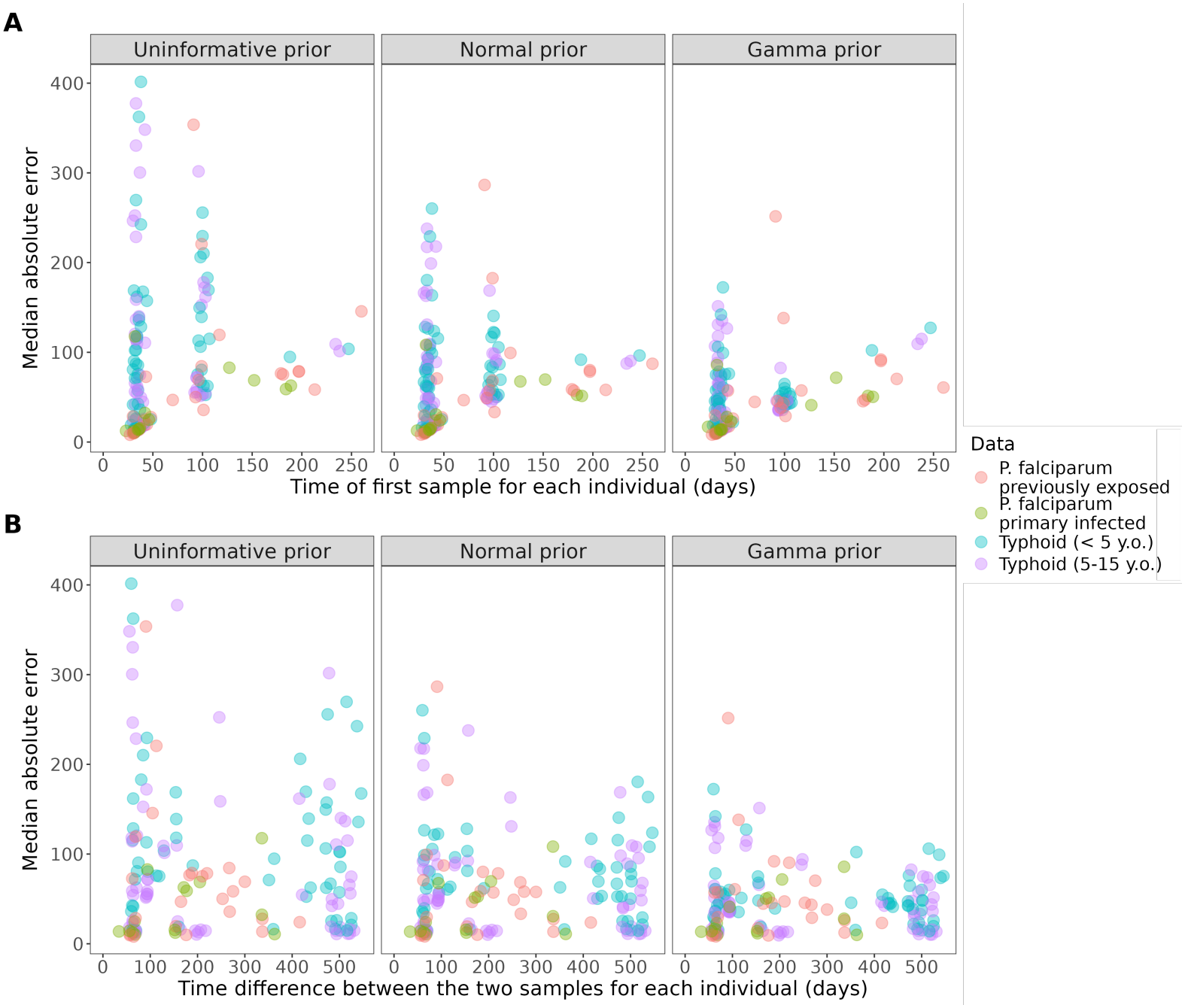
Correlation between the median absolute error of TSI recovery and the timing of samples included in the empirical data with two samples used for TSI estimation. Subplot A shows the correlation between median absolute error and the time of the first sample when two samples are used for TSI estimation. In contrast, subplot B shows the correlation between the median absolute error and the time difference between the two samples. Dots represent individual sample times used for prediction and are coloured by their cohort. Plots are faceted by the prior placed on *α*.

The time difference between the two samples also appeared to impact performance in recovering TSI. In Fig. 4B, the shorter the interval between samples, the higher the median absolute error in estimating TSI across the different priors, and this pattern also appears in the simulated data in S20 FigB. This may indicate a lack of additional information in the two samples, given the short interval between them and the limited antibody kinetics to observe between time points. Median absolute error also increases in Fig. 4B for the uninformative and normal priors when the time difference between samples reaches around 500 days. Given that the samples around the 500-day mark in Fig. 4B are from the typhoid data, this may again reflect individual-level variation, leaving limited information on antibody kinetics across time points.

### Impact of individual-level variation in the recovery of TSI

Analysis of individuals in the typhoidal *Salmonella* cohorts in S21 Fig indicated that several individuals in the study may have lacked a distinct antibody peak, which can also be observed in Fig. 1C and Fig. 1D. To assess the impact on TSI recovery, we plotted the posterior predictive median and posterior predictive interval for two individuals from the typhoid 5–15-year old cohort in Fig. 5. Both individuals, indx126 and indx143, had similar sample times for the two samples used to estimate the TSI, with the first sample around 30 days and the second around 90 days. For indx143 in the right facet of Fig. 5, antibody titres differ little between the two time points across antigens and antibody classes, whereas there is a clear difference in antibody titres between the two sample times for indx126 in the left facet of Fig. 5. The individual-level antibody trajectory (red line and ribbon) of indx143 also differs little from the population-level antibody trajectory (blue line and ribbon), suggesting that the limited change in antibody titres may not have been informative enough for individual estimates to deviate far from the population-level estimates. In Fig. 5, we see where the prediction error in TSI occurs: the observed antibody titres for indx143 intersect the individual-level antibody trajectory about 100 days after the true sample times, leading to TSI overestimation. Despite similar sample times, indx126 shows high concordance between predicted and true TSI, with distinct individual-level antibody trajectories that differ from the population level. This may be because indx126 has more informative antibody data, particularly for the LPS antigen, with a clearly higher antibody titre in the first sample than in the second, which allowed the model to infer individual-level variation from the population level. Thus, these two individuals have similar sample times but markedly different TSI estimates, showing that uninformative individual antibody titres can obscure individual-level antibody trajectories and affect TSI prediction. Another example of this can be seen in the simulated data in S22 Fig, where two individuals with similar sample times had varying errors in TSI estimation, which may be due to antibody data being insufficient to distinguish individual-level trajectories for certain antigens, particularly antigen 2 and antigen 5, given lower antibody titres for individual 185 compared to individual 101.

**Fig 5.**
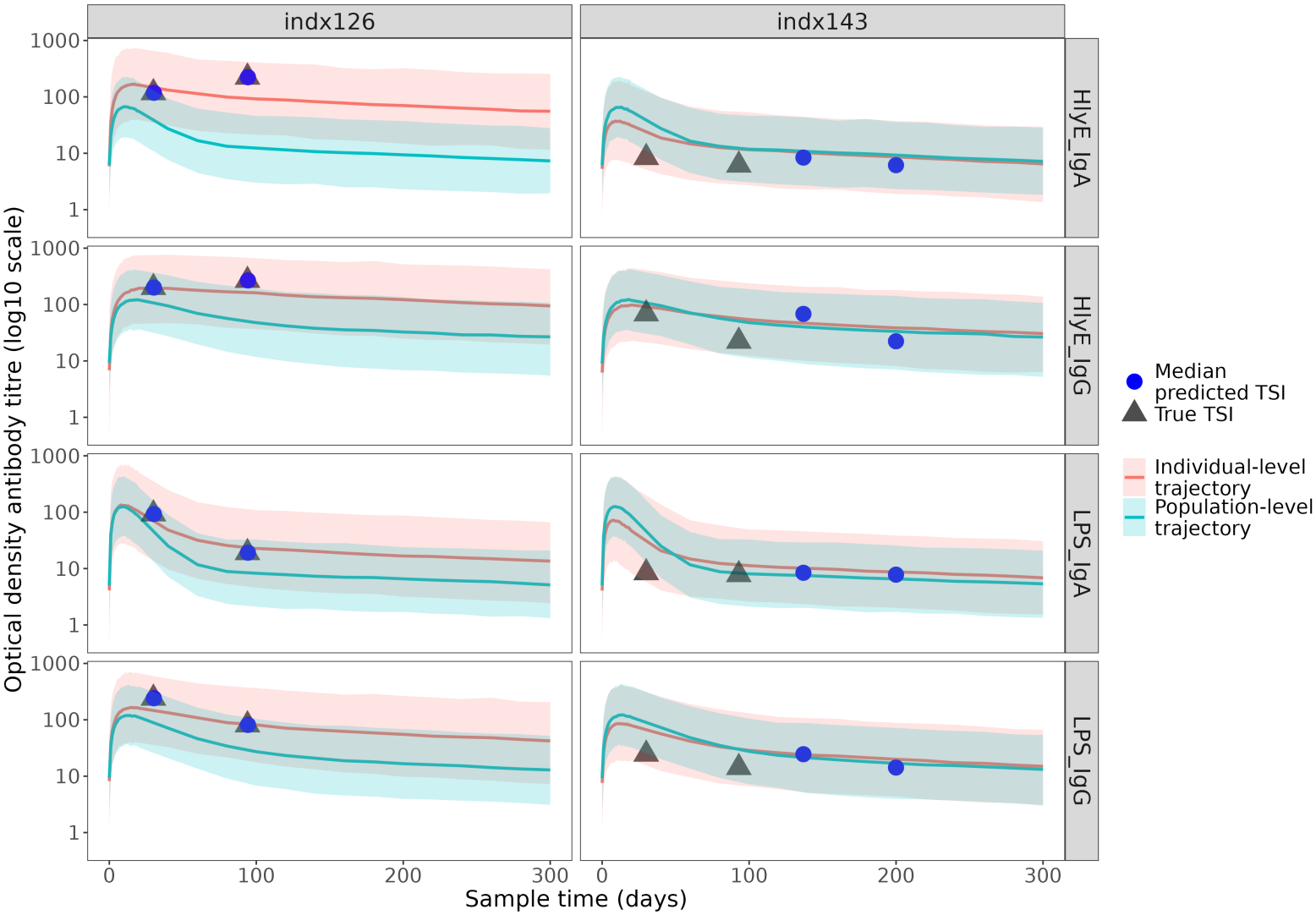
Individual-level and population-level antibody kinetics for two individuals from the *Salmonella* typhoidal 5–15-year-old cohort. Population-level antibody kinetics show the posterior predictive median (blue line) and 95% posterior predictive interval (blue ribbon) of the posterior predictive distribution, using posterior estimates of the population-level model parameters. Individual-level antibody kinetics show the posterior predictive median (red line) and 95% posterior predictive interval (red ribbon) of the posterior predictive distribution, using posterior estimates of the individual-level model parameters for the individual for whom we estimated the TSI (indx126 or indx143), based on two serological samples with a gamma prior on *α*. The true TSI (black triangles) is similar between the two individuals, with the first sample around 30 days and the second around 90 days for both. The median of the posterior distribution of TSI for each individual (blue dots) is plotted against their true TSI. Both true TSI and predicted TSI are plotted against the observed antibody titre (on a log10 scale) associated with the true TSI.

### Recovery of case counts over time

We simulated a single *P. falciparum* outbreak and two typhoidal *Salmonella* outbreaks to assess the usefulness of the individual TSI estimates gathered from `seropredictor` for epidemiological use cases such as estimating case counts over time and the cumulative proportion of individuals infected over time. The results from using two serological samples to infer the individual TSI estimates for all 17 primary infected and 30 previously exposed *P. falciparum* individuals are shown in Fig. 6A and Fig. 6C, while the results for the 70 children *<* 5 years old and 82 children 5–15 years old in the typhoid data are shown in Fig. 6B and Fig. 6D. First, focusing on the results for the *P. falciparum* data, Fig. 6A shows good concordance between the mean estimated case counts and the true case counts outside the outbreak peak. However, at day 100, at the peak of the outbreak, the mean estimated case counts underestimate the true case counts by almost half from 86–114 days, although the peak is encapsulated within the 95% quantile interval of estimated cases. Similar is seen for the typhoid data in Fig. 6B, where the overall shape and duration of both outbreak waves are reconstructed well by the mean estimated case counts; however, the peak for both waves at 100 days and 400 days is only captured by the 95% quantile interval of estimated cases. The pattern of the peak of the mean estimated case counts falling short of the peak of the true case counts does not change substantially across the different priors used to estimate TSI, as shown for the *P. falciparum* data (S23 Fig), the typhoid data (S24 Fig) and simulated data (S25 Fig), however, it is evident in the plots that concordance between mean estimated cases and true cases changes substantially across the different outbreak scenarios. Given that the mean and 95% quantile interval of estimated cases do not change across the outbreak scenarios, only the distribution of true cases does, how well the reconstructed outbreak curve aligns with the truth depends on the scale of the pooled TSI estimate error relative to the width of the true wave. This is seen more substantially if comparing results from using *α* estimates when estimated with two serological samples to the estimation of case counts across different outbreak scenarios when TSI was estimated with a single sample (S26 Fig, S27 Fig, S28 Fig), as the scale of the pooled TSI error is higher for estimation from one serological sample compared to two serological samples. However, we do still recover the “wide” epidemic waves for the typhoid data (S27 Fig) and the simulated data (S28 Fig) well with TSI estimates based on one serological sample. Therefore, these results demonstrate that, although different priors on *α* resulted in substantial differences in individual TSI estimates, they do not substantially change case-count estimates from aggregated TSI estimates. The standard deviation of true case counts in an outbreak wave, and its similarity to the scale of the pooled TSI error, contribute more to the ability to recover case counts over time.

**Fig 6.**
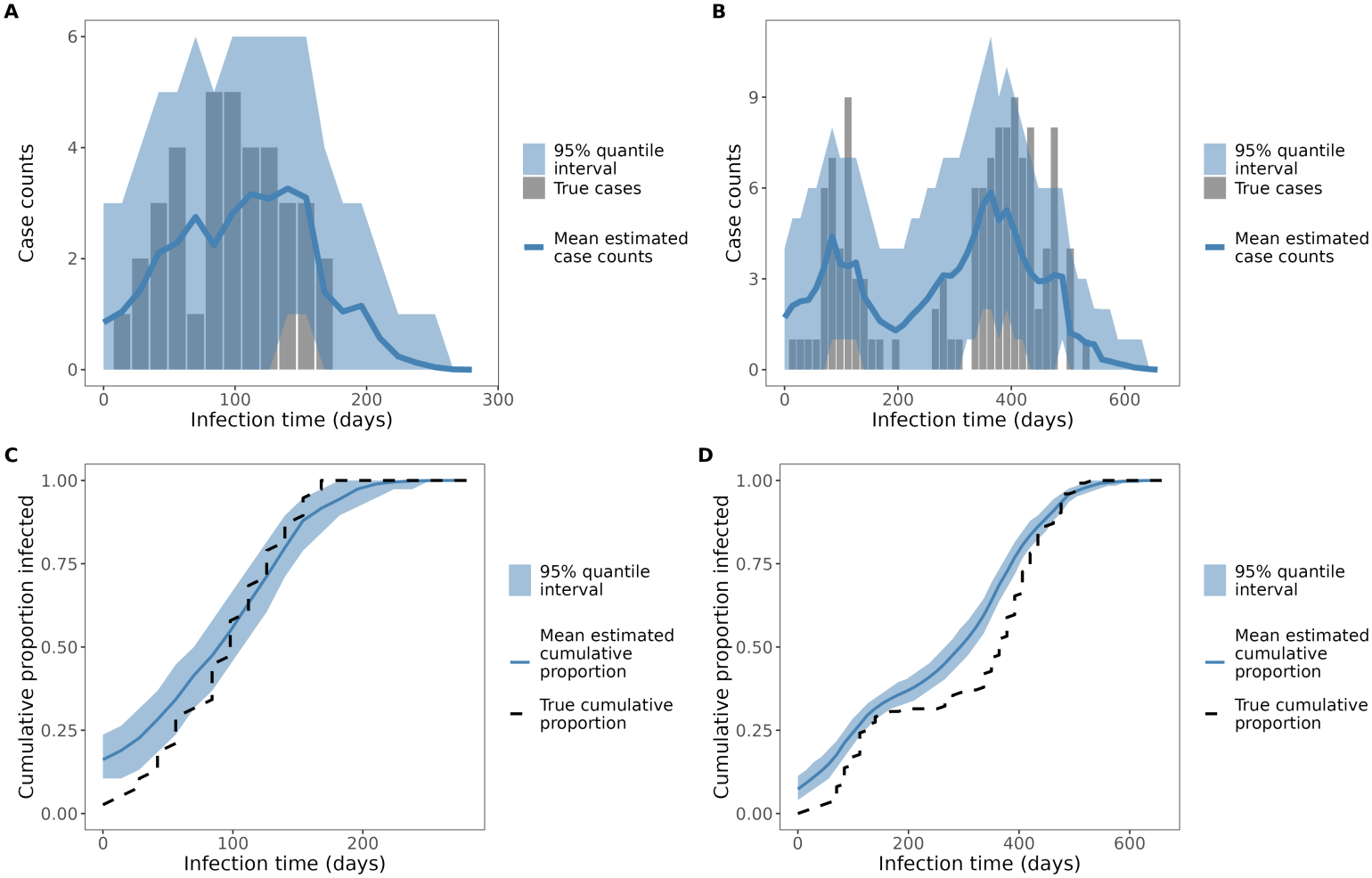
Estimated case counts and the cumulative proportion of individuals infected during a simulated outbreak of *P. falciparum* (plots A and C) and typhoidal *Salmonella* (plot B and D) infection. Individuals from both the primary infected and previously exposed *P. falciparum* cohorts were used for plots A and C, and all individuals from both age cohorts of the typhoid data were used for plots B and D. The grey bars in plots A and B represent the true simulated case counts. The solid blue line in plots A and B represents the mean estimated case counts and the blue ribbon the 95% quantile interval of estimated case counts, both calculated from the individual posterior estimates for *α*. The black dashed line in plots C and D represents the true cumulative proportion of individuals infected over the duration of the outbreaks. The solid blue line and the blue ribbon represent the mean cumulative proportion infected and the 95% quantile interval of the cumulative proportion infected, respectively, both calculated from the individual posterior estimates for *α*. The results shown are computed using posterior estimates for *α* when TSI was estimated using two serological samples with a gamma prior, under the “wide” outbreak waves scenario.

Recovery of the cumulative proportion of individuals infected over time in Fig. 6C and Fig. 6D for the *P. falciparum* data and the typhoid data, respectively, shows a slight overestimation of the cumulative sum proportion infected over time. An overestimation in cumulative proportion infected (CPI) is observed for the *P. falciparum* data in Fig. 6C at the beginning of the outbreak, with concordance between the estimate and the truth increasing as time nears 100 days, and then aligning very closely with the true CPI until the end of the outbreak. The overestimation of CPI at the beginning of the *P. falciparum* outbreak does not substantially change across the different priors used for TSI estimation. Still, there is a noticeable difference across the outbreak scenarios, with the mean estimated CPI closer to the true CPI for the “wide” outbreak wave scenario than for the “narrow” and “moderate” wave scenarios (S29 Fig). Additionally, there is a noticeable difference in the concordance of estimated CPI with true CPI when individual TSI estimates were inferred using two serological samples, as shown in S29 Fig, compared to inference with one serological sample, shown in S30 Fig, where there is overestimation of CPI at the beginning of the outbreak followed by underestimation of CPI. The mean estimated CPI for the typhoid data in Fig. 6D is slightly overestimated for most of the simulated two-wave outbreak, reflective of the overestimation of TSI of many individuals for the typhoid data due to the likely absence of an antibody response, and the estimated CPI does have a noticeable change across the priors used for estimation of *α* and the different outbreak scenarios (S31 Fig). Noticeable changes in the mean estimated CPI across priors for *α* are also observed for the simulated data in S32 Fig. Given that the number of individuals in the typhoid data and the simulated data was substantially higher than those in the *P. falciparum* data, this change in the mean CPI may be more noticeable given the increase in sample size or the larger diversity of TSI for the typhoid and simulated data compared to the *P. falciparum* data. This difference in sample size and TSI diversity may also explain why the 95% quantile interval of estimated CPI is narrower for the typhoid data (S31 Fig) and simulated data (S32 Fig) across different priors and scenarios than for the *P. falciparum* data. This difference is further evident given the 95% quantile is still narrower for the typhoid and simulated data when CPI is estimated using a single serological sample (S33 Fig, S34 Fig) despite there being a higher error in TSI estimation, compared to the *P. falciparum* data which still still maintains a wider 95% quantile interval (S30 Fig). Therefore, these results show that reconstructing the epidemic wave appears more sensitive to pooled TSI error, while the estimated CPI is more sensitive to the bias in individual TSI estimates, as shown by noticeable changes across priors used for TSI estimation.

## Discussion

In this study, we present `seropredictor`, an open-source R package for modelling antibody kinetics and inferring TSI from serological data. We prioritise accessibility by using Stan, an industry-standard tool for statistical inference, for all modelling and by providing guided vignettes and template code so users can run their own analyses. Our approach uses a mechanistic bi-phasic decay model to provide biologically relevant information about the antibody response and insight into immunity to disease. Our results from applying `seropredictor` to simulated and empirical data show that our framework can robustly recover TSI for individuals from just two serological samples, and that both CRPS and bias scores improve when two serological samples are used instead of a single sample. This shows that the inclusion of a second serological sample improves TSI estimation. Our findings also indicate that sample-collection timing matters: samples collected near the antibody peak or during the initial short-term decay phase (within approximately 100 days of exposure) yield more accurate TSI estimates with both one and two serological samples.

To our knowledge, our study is the first to directly compare TSI inference accuracy using one serological sample versus two serological samples. However, there is existing literature for optimal serological sample timing for antibody kinetic inference [56–58] and optimal sample timing for pharmacokinetic/pharmacodynamic (PK/PD) studies [59–61]. Among existing Bayesian methods for TSI inference, some use only a single serological sample [20, 22, 23, 30, 33] to estimate epidemiological measures such as incidence or force of infection. Good-quality serological data supports inference of epidemiological measures of incidence and force of infection because these measures are based on the distribution of infection times in a sampled population [62]. Therefore, these epidemiological measures are based not on a single serological sample, but on the entire population. This is evident in our results in recovering epidemic curves and cumulative proportion of individuals infected across an outbreak by aggregating individual TSI estimates inferred by a single serological sample. Although at an individual level TSI estimation with a single sample had worse performance than with two serological samples, we were still able to recover outbreak waves and cumulative proportion of infected across the “wide” outbreak scenario for the simulated data and typhoidal *Salmonella* data from TSI estimates inferred by a single serological sample. When estimating TSI for a single individual, a single serological sample is insufficient to estimate TSI robustly, given the many possible antibody trajectories and the fact that TSI is compatible with a wide range of potential infection times. Our results show that reliable estimation of individual TSI becomes more feasible with additional information from more serological samples, reinforcing the value of multiple serological samples for reconstructing individual infection history [14, 21, 31].

Additional information can also aid TSI estimation, for example, by incorporating non-serological biomarkers [24] or by placing a prior to narrow the possible TSI window. This leads into our findings on prior choice for *α*. Applying `seropredictor` with either the normal or gamma prior on *α* showed that, when using one sample for TSI inference, estimation relies heavily on the prior, which in turn underestimates TSI for true TSI *≥* 12 months in both empirical and simulated data, as reflected in the CRPS and bias scores. With two serological samples, both the normal and gamma priors contribute to reliable estimation without dominating it, and improve results compared with the uninformative prior. From these results, we expect that as the number of samples used for TSI estimation increases, the prior’s influence will likely decrease. Therefore, if data are limited for TSI estimation, careful consideration of the prior on *α* is required. We reason that users would obtain the most reliable TSI estimates by using more samples for TSI estimation or by carefully considering an appropriate prior for *α*.

There are limitations with our framework. Like many modelling approaches [14, 20–24, 30–33], our inference relies on high-quality serological data to reliably inform our model parameters. Data quality considerations include noise, as well as sample timing and frequency. We demonstrate the importance of sample timing in our analysis when using two serological samples, where we found that if the first sample was within the short-term decay phase of the antibody response, this produced a lower median absolute error in TSI prediction, regardless of the assumptions placed on *α*. This aligns with recommendations in the literature that at least two samples, with one in the acute phase of antibody decay and one in the convalescence phase, are important for reliable inference from serological data [56, 57]. Additionally, a short duration between samples led to higher error in TSI prediction, indicating that longer intervals between samples can better inform antibody decay. Another consideration is whether our assumptions about the data are correct. A key assumption we make for our longitudinal empirical data, which informs the antibody kinetics model parameters, is that study enrolment at *t* = 0 coincides with exposure. When we plotted the observed antibody titres for the longitudinal empirical data, we found that many individuals had already reached peak antibody titres at *t* = 0, meaning the start of their exposure occurred at least a week before study enrolment. This is acknowledged for the *P. falciparum* data by Yman *et al*. (2022) [18], but there is no discussion of this for the typhoidal *Salmonella* data [44] despite evidence of several individuals lacking an antibody response, as we highlight in our results. This matters because incorrect observed exposure times can bias antibody kinetics estimates. When estimating TSI for individuals, non-informative antibody titres limit our ability to infer individual-level antibody trajectories and, therefore, recover TSI. Individuals with typhoid fever lacking an antibody response may not reflect an incorrect assumption of exposure time; they may reflect additional complexity, such as antigens not being immunogenic enough to trigger an antibody response, which greatly interferes with TSI estimation. As this type of inter-individual heterogeneity in antibody response can exist, information other than antibody titres would need to be used to estimate TSI for individuals lacking an antibody response, such as cycle threshold values from reverse transcription quantitative polymerase chain reaction tests [63]. This leads to another limitation of `seropredictor`: the framework does not explicitly consider complex biological mechanisms such as cross-reactivity, back-boosting, or other factors that could influence the antibody response. This matters for certain pathogens such as flaviviruses, where cross-reactivity is prevalent; however, existing methods do account for these complexities [14].

Despite these limitations, we have shown that `seropredictor` reliably estimates TSI for infections caused by different pathogen types. This demonstrates that our framework is robust, as it applies to a range of pathogens rather than being designed for a single disease type. Our framework also lets users model only antibody kinetics without estimating TSI, which can help users better understand immunity to certain diseases. Because we implement a Bayesian hierarchical approach, this framework addresses several key challenges in serological studies, such as accounting for individual variation in antibody responses [8, 9] and providing a biologically informed mechanistic model that is flexible across diseases. We demonstrate this flexibility across diseases and antibody-measurement methods, as the data we used came from multiplex assays [18] and ELISAs [44]. A framework that accounts for individual variation and serves as a general, fit-for-purpose tool to estimate TSI and understand the antibody response across a range of diseases is critical for accessibility and for informing public health decisions. Because many existing frameworks are tailored to specific datasets or use custom samplers that limit widespread use, we believe `seropredictor`’s main advantage is that it is built upon Stan, a widely used tool, and omits complicated reparameterisations, such as non-centred parameterisation, or other optimisation strategies to ensure the code is as easily interpretable as possible and appropriate for most use cases. This accessibility, together with its ability to estimate TSI from antibody levels, makes `seropredictor` a useful tool for inferring the relationship between antibody titre and TSI, which could help identify correlates of protection for infections and inform vaccine timing to achieve adequate immunity.

In future, we intend to extend `seropredictor` to incorporate the calculation of epidemiological measures such as incidence and force of infection from serological data, as others have [14, 20, 21, 23, 31–33], to strengthen its epidemiological relevance further and expand its practical impact. We have demonstrated through our recovery of case curves and cumulative proportion of infected individuals that `seropredictor` has the capability of inferring relevant information required for the calculation of epidemiological measures such as incidence and attack rate; however, the computation of these measures has not yet been integrated into the package, although it could be calculated post-hoc. We believe it is important to incorporate the calculation of these epidemiological measures within the hierarchical Bayesian framework, as others have described [14, 20, 21, 44, 62], to appropriately propagate uncertainty jointly across the estimation of TSI and allow for calculation of incidence at the population level, rather than from pooling individual estimates post-hoc, which can result in a distortion of noise. This distortion from pooling individual-level estimates may explain why we recover “wide” simulated epidemic waves more precisely than “narrow” waves, as pooling estimates reduces temporal resolution and can produce flatter peaks and broader waves. Procedures such as deconvolution can reduce noise from pooling individual estimates and infer the underlying population-level distribution [64, 65]; however, this still results in a two-stage inference procedure in which uncertainty and information cannot be jointly shared across stages. Given these methodological reasons, and that we do not have any individuals who were not infected in our case studies to use for calculation, we do not present estimates of incidence or attack rate from `seropredictor` but intend to incorporate the computation of these epidemiological measures into the package within the Bayesian framework and present results in a future study.

In conclusion, we developed a Bayesian hierarchical framework that lets users model antibody kinetics and estimate TSI from serological data. Our open-source R package `seropredictor` provides a robust, flexible approach that can recover antibody dynamics and TSI reliably. It has been demonstrated to work across different infections and to account for individual variation in antibody titres. By providing this framework, we hope to support serological and epidemiological research and contribute to improved public health outcomes.

## Data Availability

All data and code produced in the present work are available online at https://github.com/felbongiovanni/seropredictor/

## Code availability

The open-source `seropredictor` R package is available from GitHub (https://github.com/felbongiovanni/seropredictor) and includes detailed vignettes that provide a walk-through of the implementation of `seropredictor` for the simulated and empirical data.

## Acknowledgements

We would like to thank James Hay and Chris Wymant at the Pandemic Sciences Institute at Oxford University for their helpful discussions that contributed to this work. This research was supported by The University of Melbourne’s Research Computing Services and the Petascale Campus. J.A. Flegg’s research is supported by the Australian Research Council (FT210100034, CE230100001, DP260100098)). Victor Yman was supported by a fellowship from Svenska Sällskapet för Medicinsk Forskning (SSMF; PG-22-0346). Felicia Bongiovanni was supported by the Research Training Program Scholarship given by the Australian Commonwealth Government and The University of Melbourne.

## Supporting information

### Case study: simulated data

We simulated the immunoglobulin G (IgG) antibody response to five hypothetical antigens using the bi-phasic decay model in (7) for a longitudinal cohort with 50 individuals and also created longitudinal data for 200 test individuals for which we estimated the TSI. The population-level parameter values to create this data are available in S1 Table and a visualisation of the population-level antibody trajectories is shown in S1 Fig. Each individual had a randomly selected follow-up time of 200–500 days, with the total number of samples varying between 4–12 for each individual. We set every individual to have a single exposure at *t* = 0. For each of the 200 test individuals, we randomly selected two sample times to use to estimate their TSI.

**S1 Fig.**
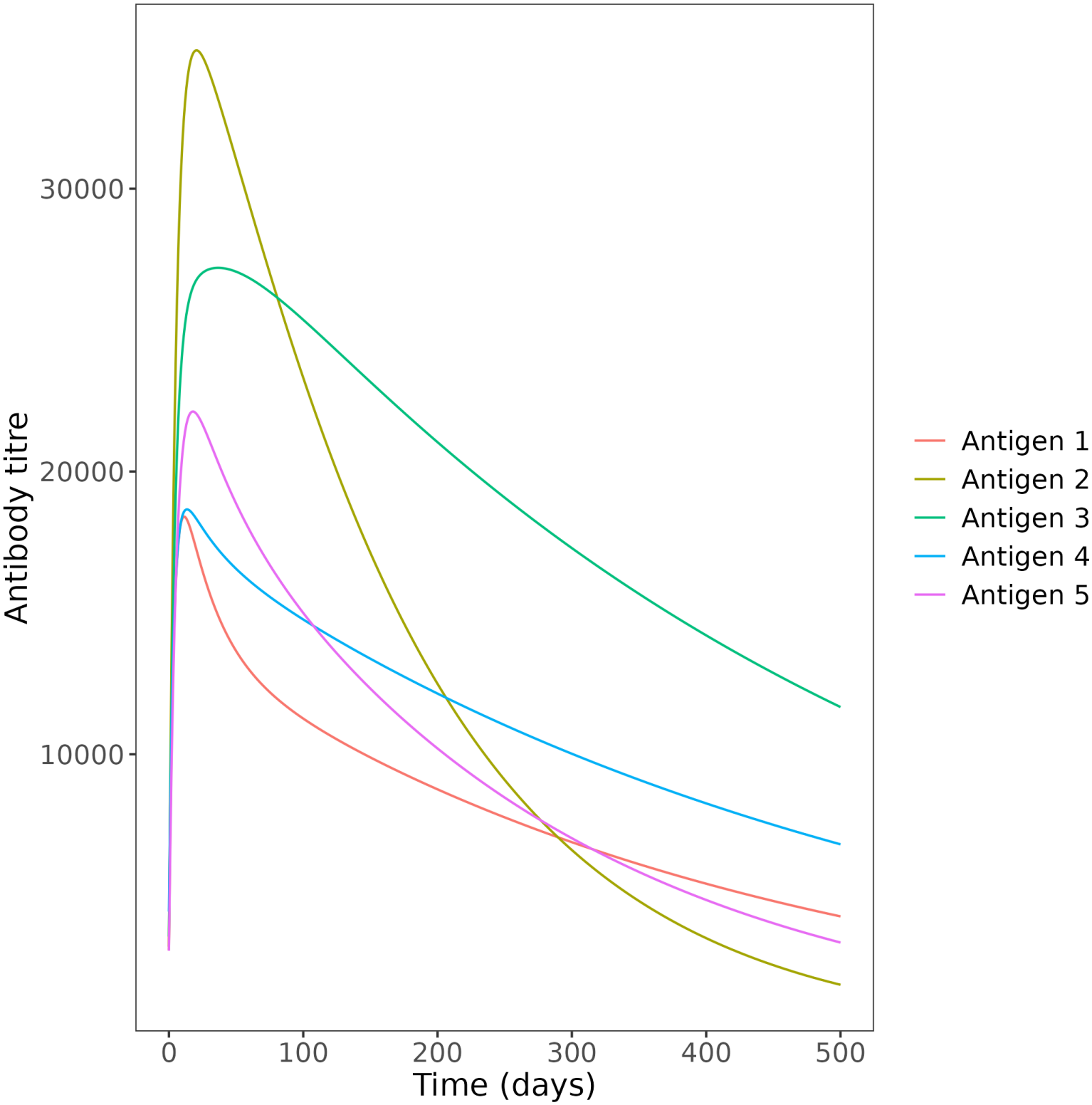
The population-level antibody trajectories, without noise, for each antigen in the simulated data.

**S1 Table.** Population-level parameter values for simulated data.

|  | **Population-level parameters** |  |  |  |  |  |  |
|  | *μ*<sub>A<sub>0</sub></sub> | *μ*<sub>*β*</sub> | *μ*<sub>*ρ*</sub> | *μ*<sub>*d*<sub>*A*</sub></sub> | *μ*<sub>*d*<sub>*S*</sub></sub> | *μ*<sub>*d*<sub>*L*</sub></sub> | *ϕ* |
|---|---|---|---|---|---|---|---|
| Antigen 1 | 3068.11 | 4887.03 | 0.91 | 16.39 | 2.65 | 289.31 | 0.01 |
| Antigen 2 | 3198.20 | 6414.76 | 0.85 | 23.36 | 3.74 | 108.80 | 0.01 |
| Antigen 3 | 3555.88 | 5220.54 | 0.85 | 22.42 | 2.99 | 352.62 | 0.01 |
| Antigen 4 | 4437.70 | 4469.22 | 0.88 | 16.41 | 2.45 | 360.01 | 0.01 |
| Antigen 5 | 3054.18 | 4037.25 | 0.87 | 21.41 | 3.85 | 186.47 | 0.01 |
|  | *σ*<sub>A<sub>0</sub></sub> | *σ*<sub>*β*</sub> | *σ*<sub>*ρ*</sub> | *σ*<sub>*d*<sub>*A*</sub></sub> | *σ*<sub>*d*<sub>*S*</sub></sub> | *σ*<sub>*d*<sub>*L*</sub></sub> |  |
| Antigen 1 | 0.31 | 0.23 | 0.10 | 0.36 | 0.22 | 0.31 |  |
| Antigen 2 | 0.25 | 0.24 | 0.14 | 0.39 | 0.38 | 0.30 |  |
| Antigen 3 | 0.22 | 0.36 | 0.16 | 0.22 | 0.30 | 0.34 |  |
| Antigen 4 | 0.20 | 0.37 | 0.15 | 0.30 | 0.29 | 0.25 |  |
| Antigen 5 | 0.34 | 0.39 | 0.18 | 0.29 | 0.36 | 0.32 |  |

We added observation error to the model-generated data using a gamma distribution parameterised by shape and rate, with the rate value given in S1 Table. Therefore, we assume 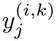—the *j*-th antibody measurement observation to antigen *k* of the *i*-th individual at time 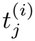—follows a gamma distribution with a shape and rate parameterisation

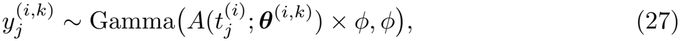

where 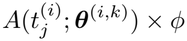 is the model-predicted antibody titre from (7) and *ϕ* is the rate parameter jointly estimated from the data. The term 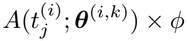 ensures that the model-predicted antibody titre is equal to the arithmetic mean of 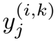. As part of the joint probability estimation approach, we concurrently calculate the likelihood of obtaining the observed data for individual *u* that we are estimating TSI for. Here, we also assume a gamma distribution, with the likelihood for the *j*-th antibody measurement for antigen *k* being

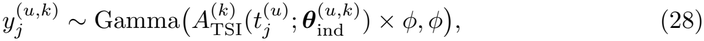

where 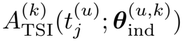 is the model-predicted antibody level derived from (19). We can incorporate these assumptions about the likelihood into our joint probability distribution in (20) to give

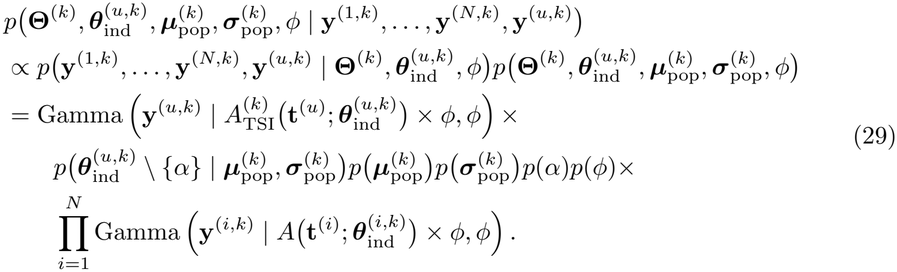

The priors chosen for each of the model parameters for this analysis are listed in S2 Table. Analysis of posterior estimates followed the same procedure as outlined in Analysis of model results.

**S2 Table.**
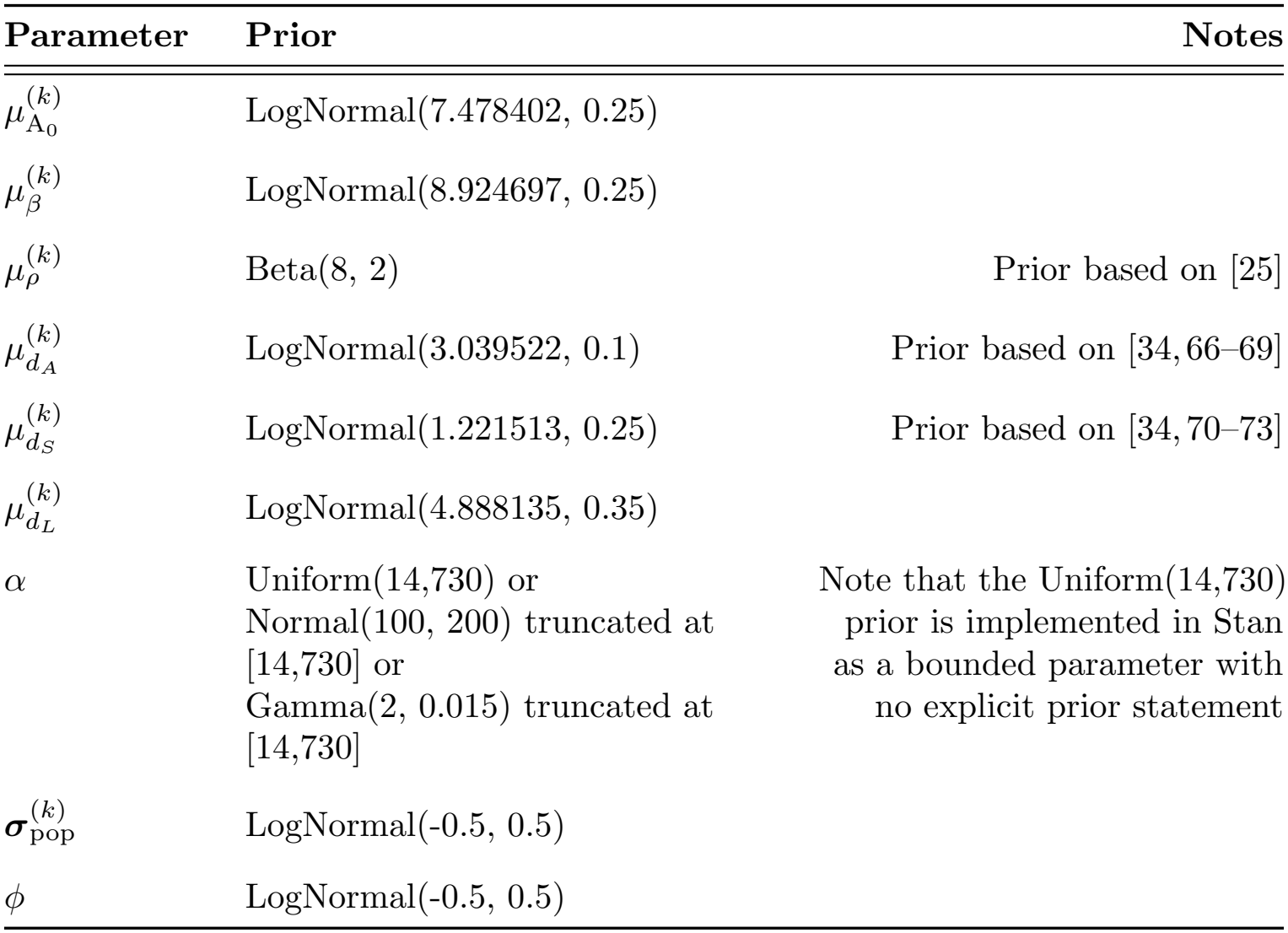
The priors for all population-level bi-phasic decay model parameters for the simulated data.

| **Parameter** | **Prior** | **Notes** |
|---|---|---|
| *μ*<sub>A<sub>0</sub></sub><sup>(*k*)</sup> | LogNormal(7.478402, 0.25) |  |
| *μ*<sub>*β*</sub><sup>(*k*)</sup> | LogNormal(8.924697, 0.25) |  |
| *μ*<sub>*ρ*</sub><sup>(*k*)</sup> | Beta(8, 2) | Prior based on [25] |
| *μ*<sub>*d*<sub>*A*</sub></sub><sup>(*k*)</sup> | LogNormal(3.039522, 0.1) | Prior based on [34, 66–69] |
| *μ*<sub>*d*<sub>*S*</sub></sub><sup>(*k*)</sup> | LogNormal(1.221513, 0.25) | Prior based on [34, 70–73] |
| *μ*<sub>*d*<sub>*L*</sub></sub><sup>(*k*)</sup> | LogNormal(4.888135, 0.35) |  |
| *α* | Uniform(14,730) or<br>Normal(100, 200) truncated at [14,730] or<br>Gamma(2, 0.015) truncated at [14,730] | Note that the Uniform(14,730) prior is implemented in Stan as a bounded parameter with no explicit prior statement |
| ***σ***<sub>pop</sub><sup>(*k*)</sup> | LogNormal(-0.5, 0.5) |  |
| *ϕ* | LogNormal(-0.5, 0.5) |  |

The key characteristics of the simulated data are provided in S3 Table.

**S3 Table.** A summary of the key characteristics of the simulated longitudinal cohort used to test the performance of seropredictor.

| **Data** | **Cohort** | **No. individuals in longitudinal cohort** | **No. samples per individual: median (range)** | **Duration of follow-up (days): median (range)** | **No. of samples to estimate TSI** |
|---|---|---|---|---|---|
| Simulated data | NA | 50 | 7.5 (4 – 12) | 342 (203 – 485) | 400 |

The sampling parameters and details for the simulated data model runs are provided in S4 Table.

**S4 Table.** The settings used for the sampling parameters for the simulated data Stan fit.

| **Data** | **Cohort** | **No. iterations (no. warmup)** | **No. chains** | **Step size** | **Maximum treedepth** |
|---|---|---|---|---|---|
| Simulated data | NA | 30,000 (10,000) | 4 | 0.8 | 10 |

## Supplementary results

**S2 Fig.**
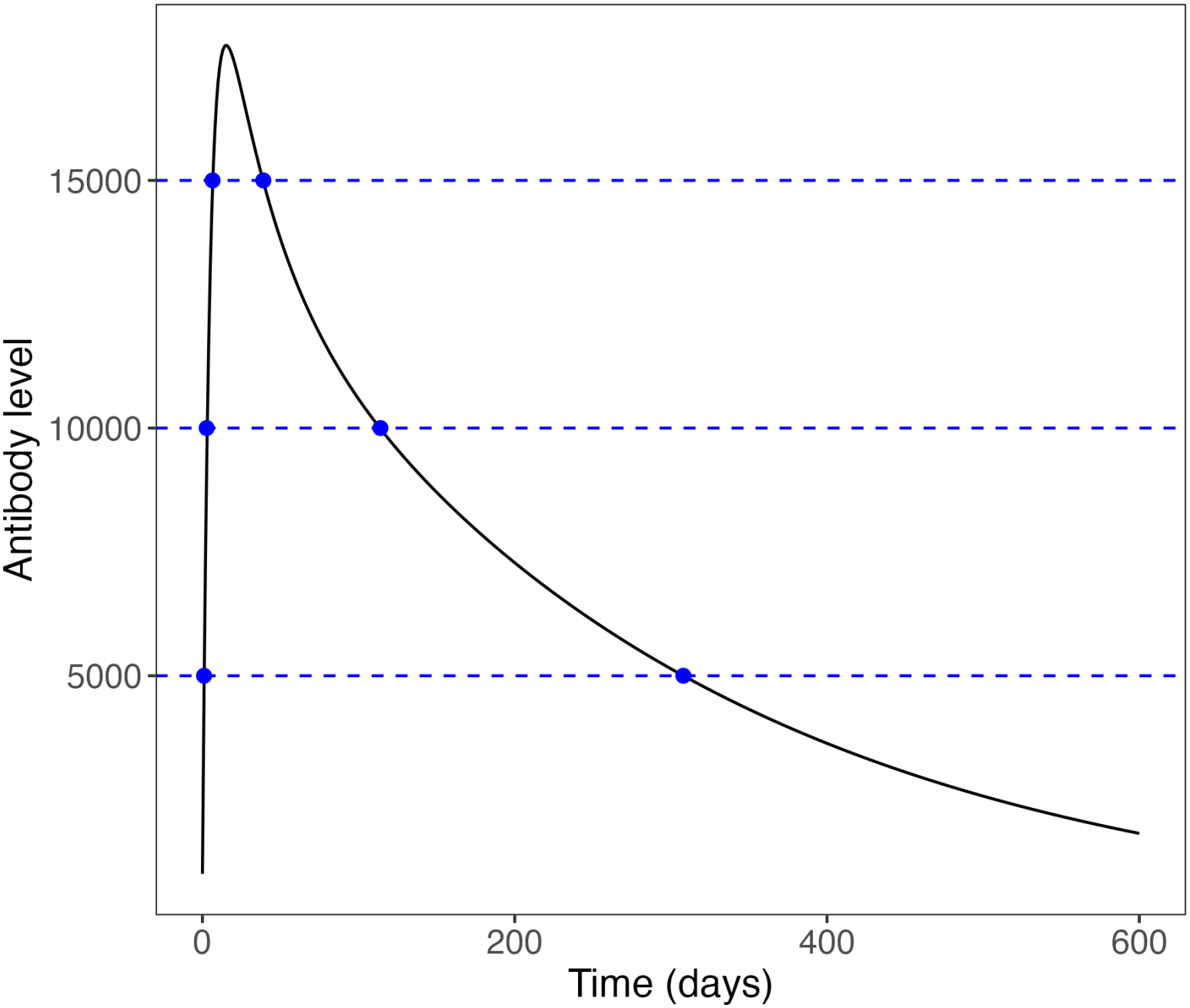
A hypothetical bi-phasic antibody trajectory. Horizontal lines and blue dots along the antibody trajectory demonstrate that there are two intersection points for a single antibody level when using the bi-phasic decay model, unless that antibody level is the peak antibody titre.

**S3 Fig.**
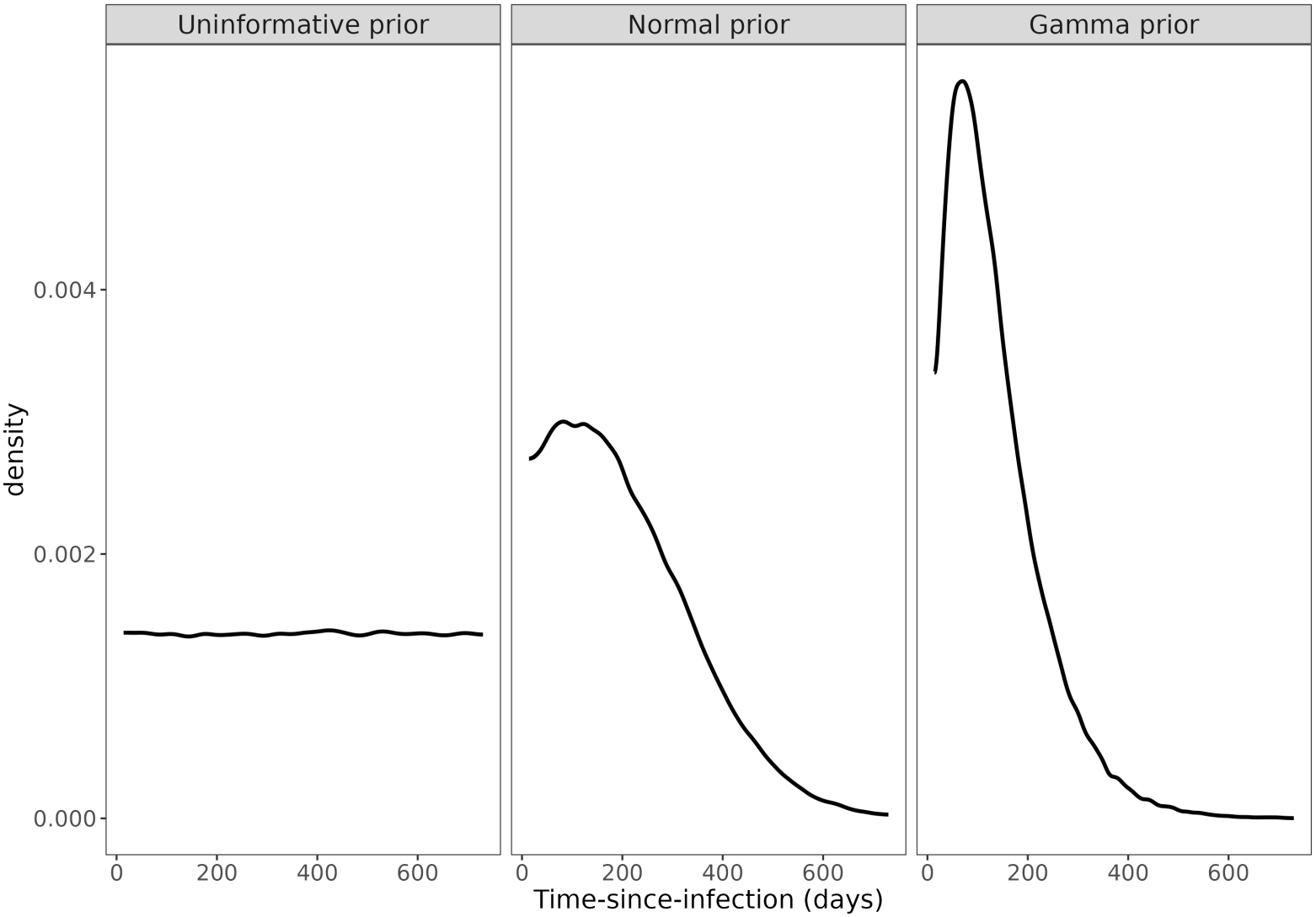
A visualisation of the three priors placed on *α*.

**S4 Fig.**
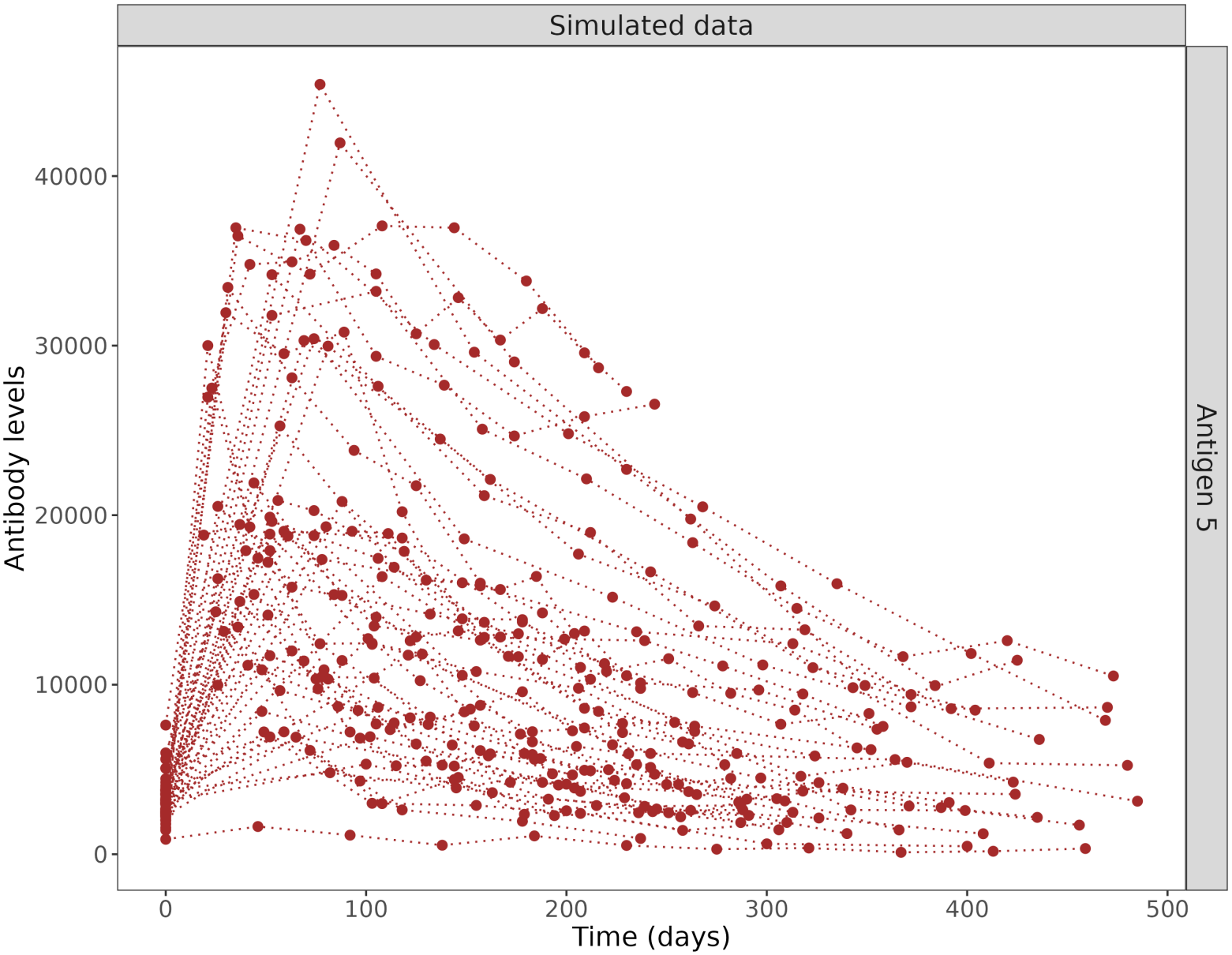
The IgG antibody kinetics for the individuals in the longitudinal cohort of the simulated data. The IgG response to a single antigen, labelled on the right side of the plot, is shown for each individual in the longitudinal cohort used for modelling antibody kinetics. Dots represent the sample time and antibody measurement available in the data while the dotted lines group the samples for each individual.

**S5 Fig.**
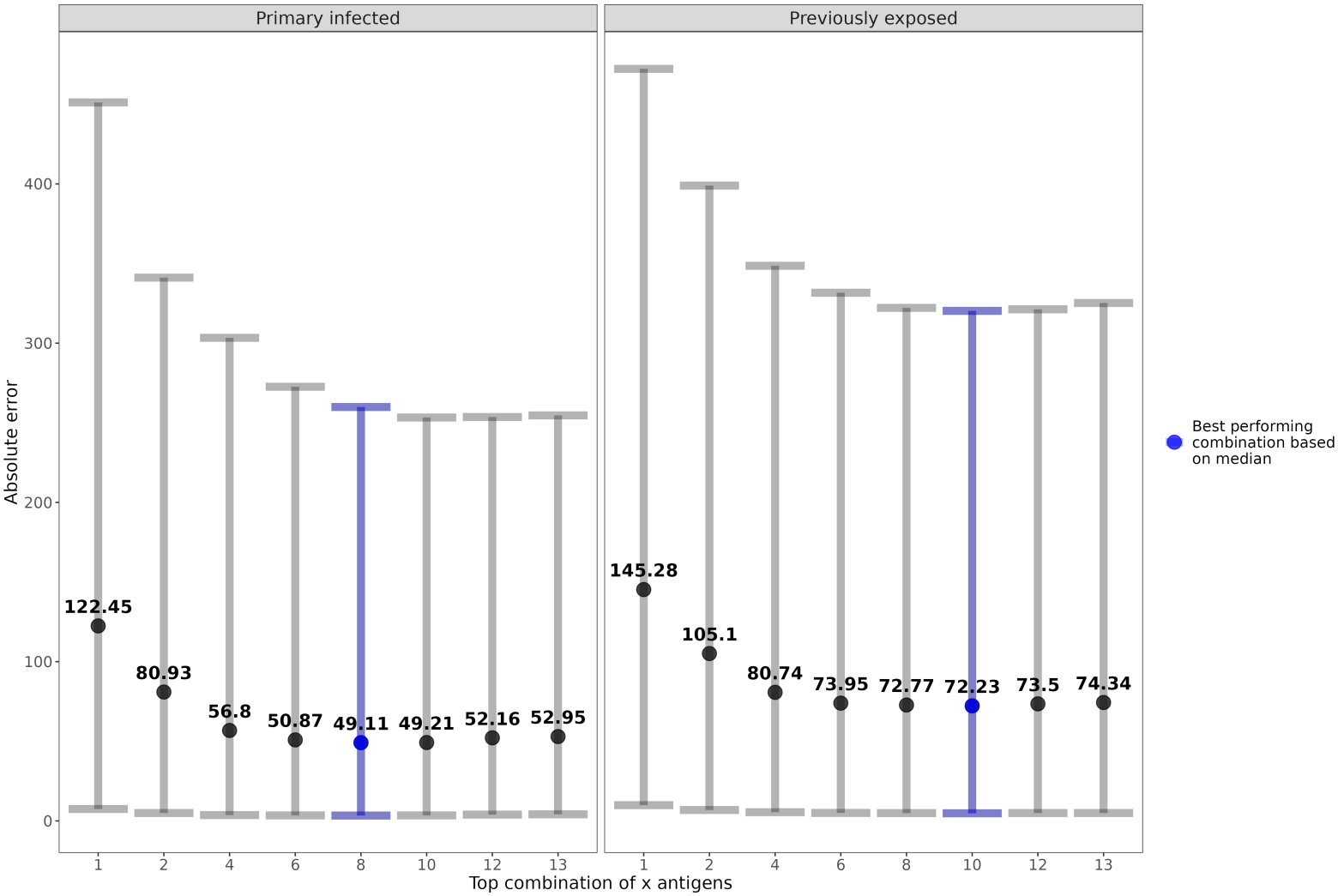
Model performance when estimating TSI across the top 1, 2, 4, 6, 8, 10, 12, and 13 antigen combinations for both the primary infected and previously exposed *P. falciparum* cohorts. The dots and bold text indicate the median absolute error while the error bars represent the 5% and 95% quantiles of the absolute error for each combination.

**S6 Fig.**
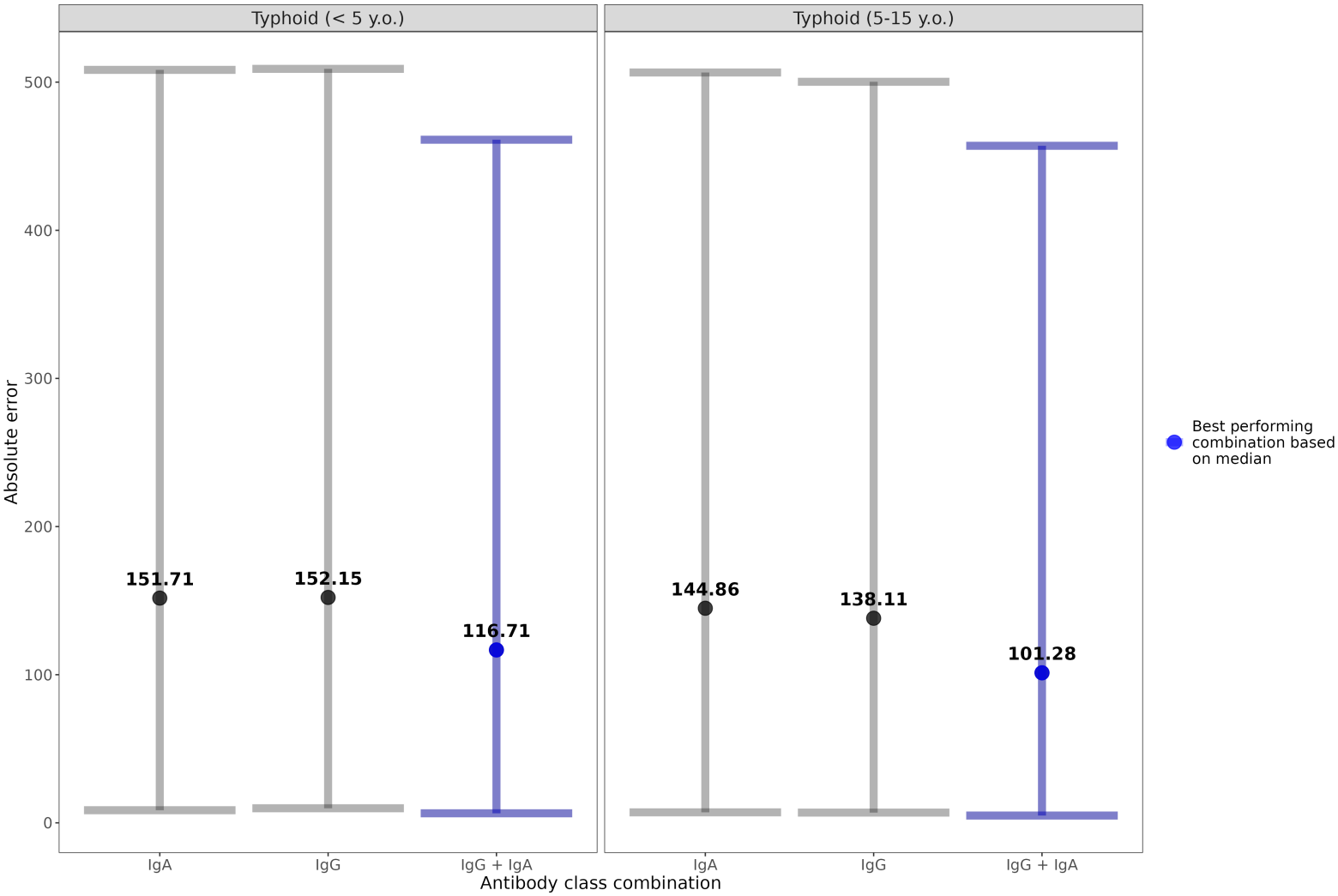
Model performance when estimating TSI using IgG, IgA, or both IgG and IgA serological data for both typhoid cohorts. The dots and bold text indicate the median absolute error while the error bars represent the 5% and 95% quantiles of the absolute error for each combination.

**S7 Fig.**
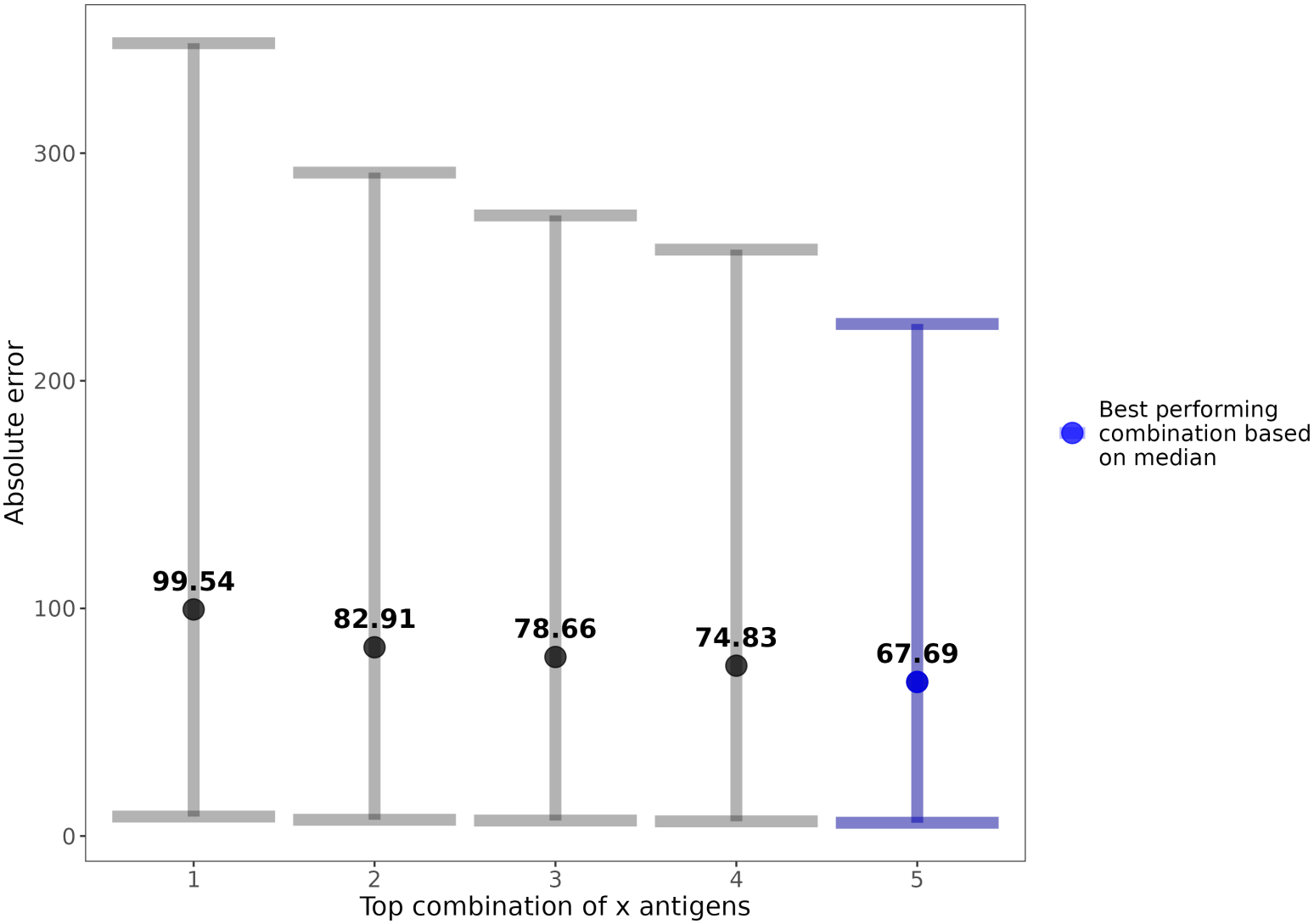
Model performance when estimating TSI using different combinations of the antibody response to the five hypothetical antigens generated for the simulated data. The dots and bold text indicate the median absolute error while the error bars represent the 5% and 95% quantiles of the absolute error for each combination.

**S8 Fig.**
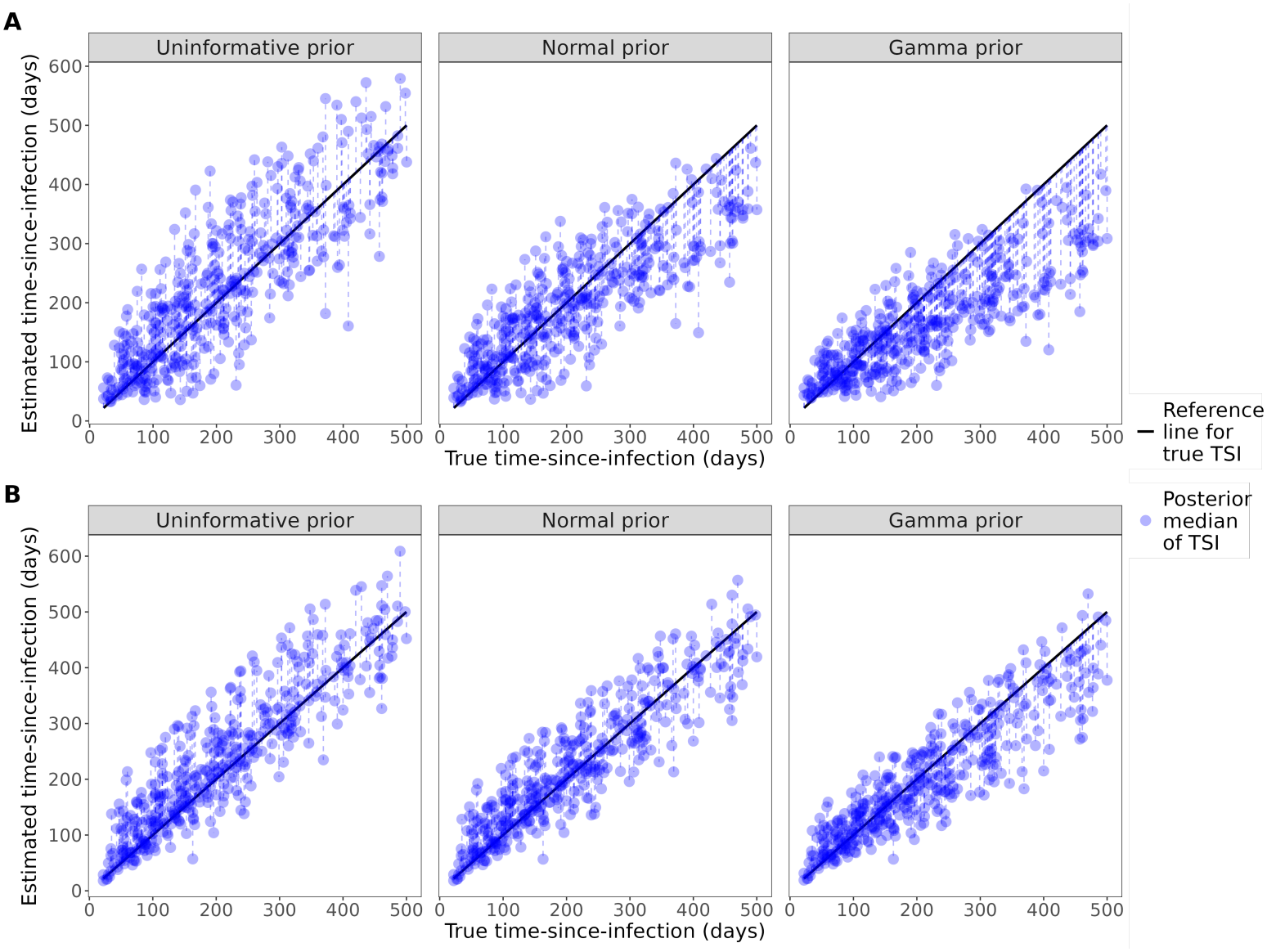
The posterior median TSI plotted against the known TSI across the different priors for *α* when estimating TSI based on a single serological sample data (subplot A) and two serological samples (subplot B). Plots are faceted by cohort (labelled on the right) and the prior placed on *α* (labelled at the top). Each blue dot represents a distinct individual and sample time. Vertical dashed blue lines connect individual median TSI estimates to their true TSI on the reference line.

**S9 Fig.**
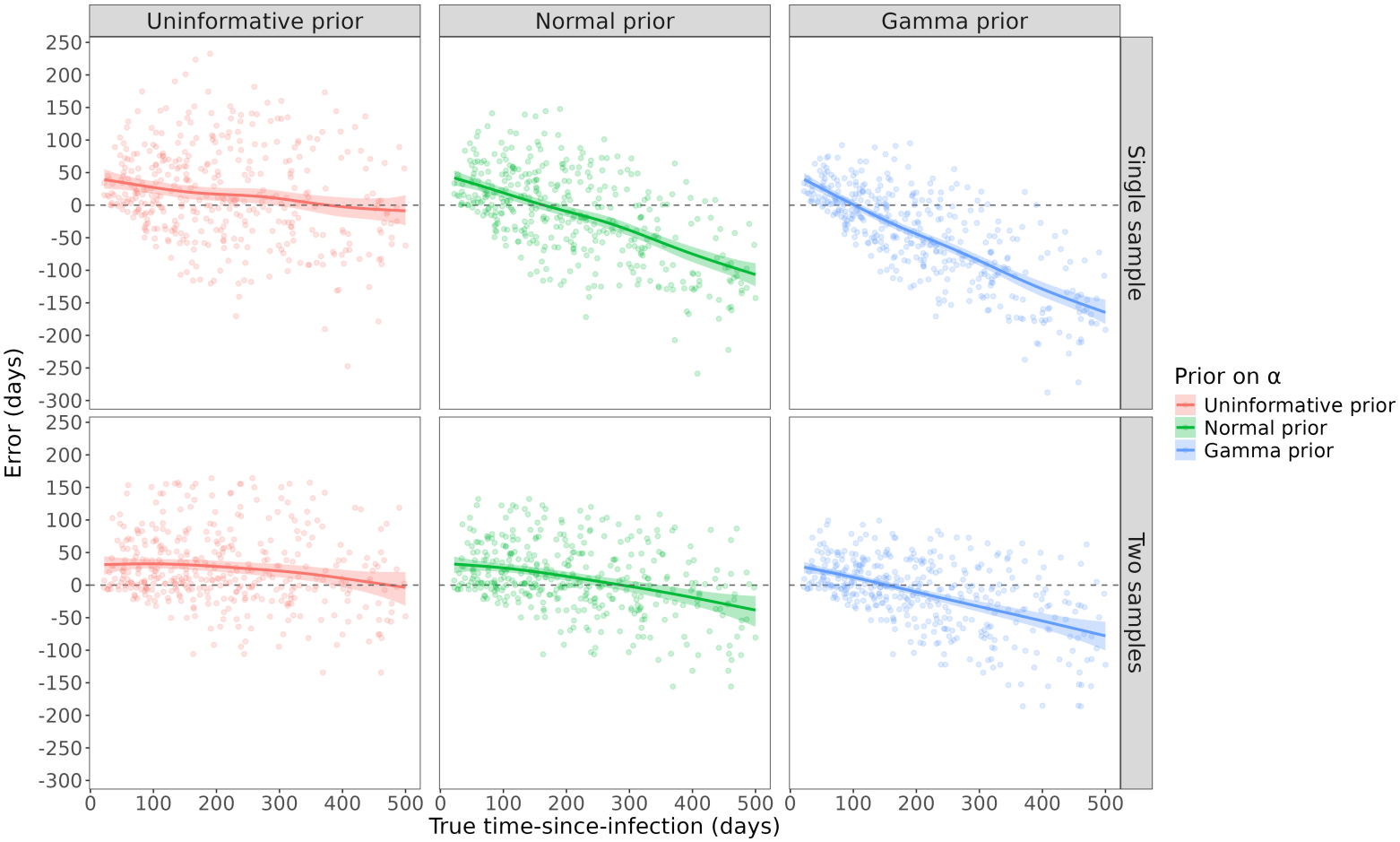
The average population-level trend of the relationship between estimation error and true TSI for the simulated data, as characterised by a Bayesian generalised additive model. The solid line represents the average error across the range of true TSI and the ribbon represents the 95% credible interval of the estimated average error. Dots represent the median posterior estimated TSI for each individual sample time. The plot is faceted and coloured based on the prior placed on *α* and separated by analysis using one serological sample and two serological samples.

**S10 Fig.**
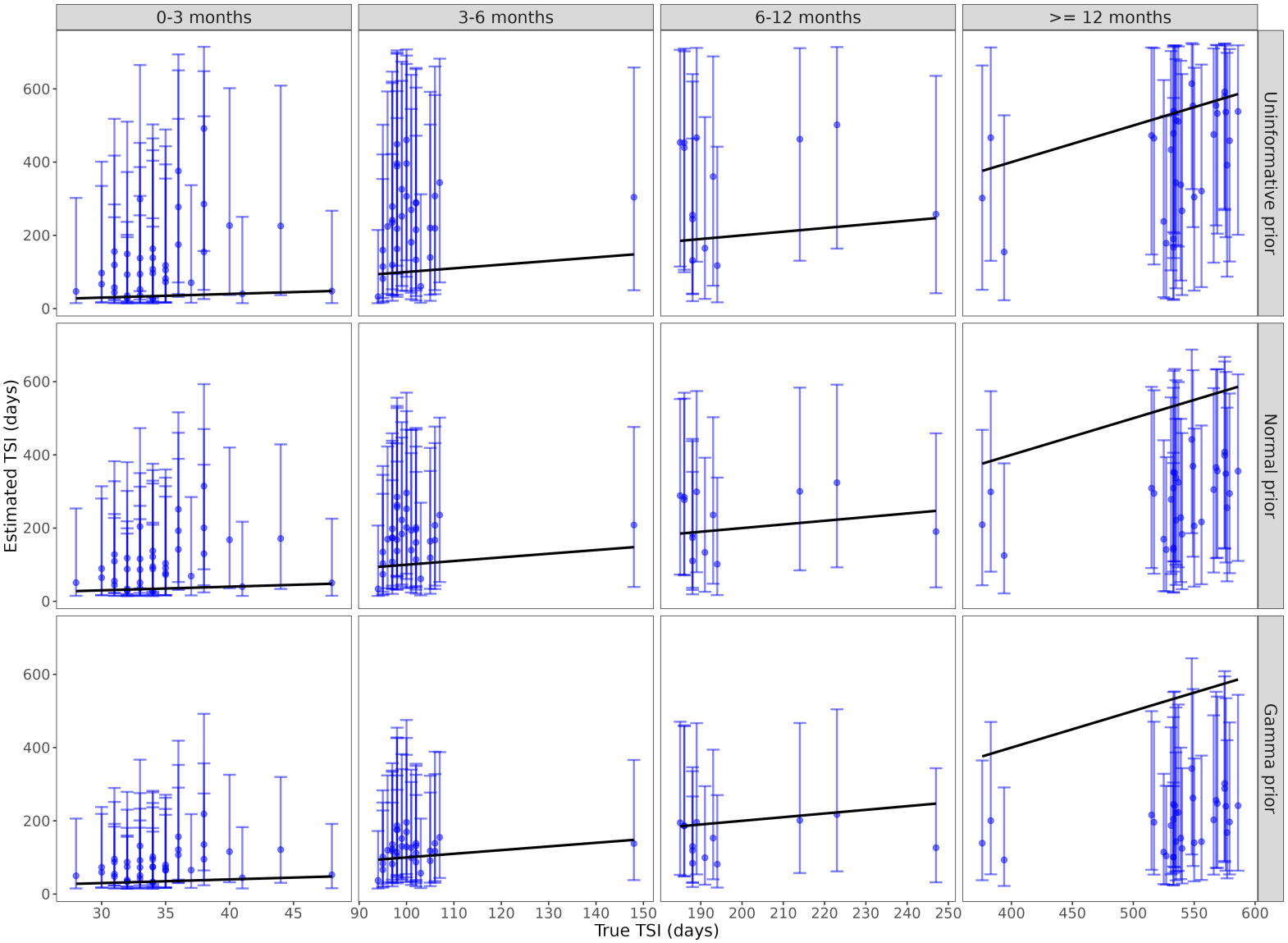
Individual posterior medians (dots) and 95% credible intervals (error bars) for the estimated TSI for each individual sample time in the typhoidal *Salmonella <* 5-year-old dataset using a single serological sample for estimation. The black line represents the true TSI. Plots are separated by the prior placed on *α* and by true TSI bin to clearly distinguish how estimation and uncertainty vary over time and different modelling conditions.

**S11 Fig.**
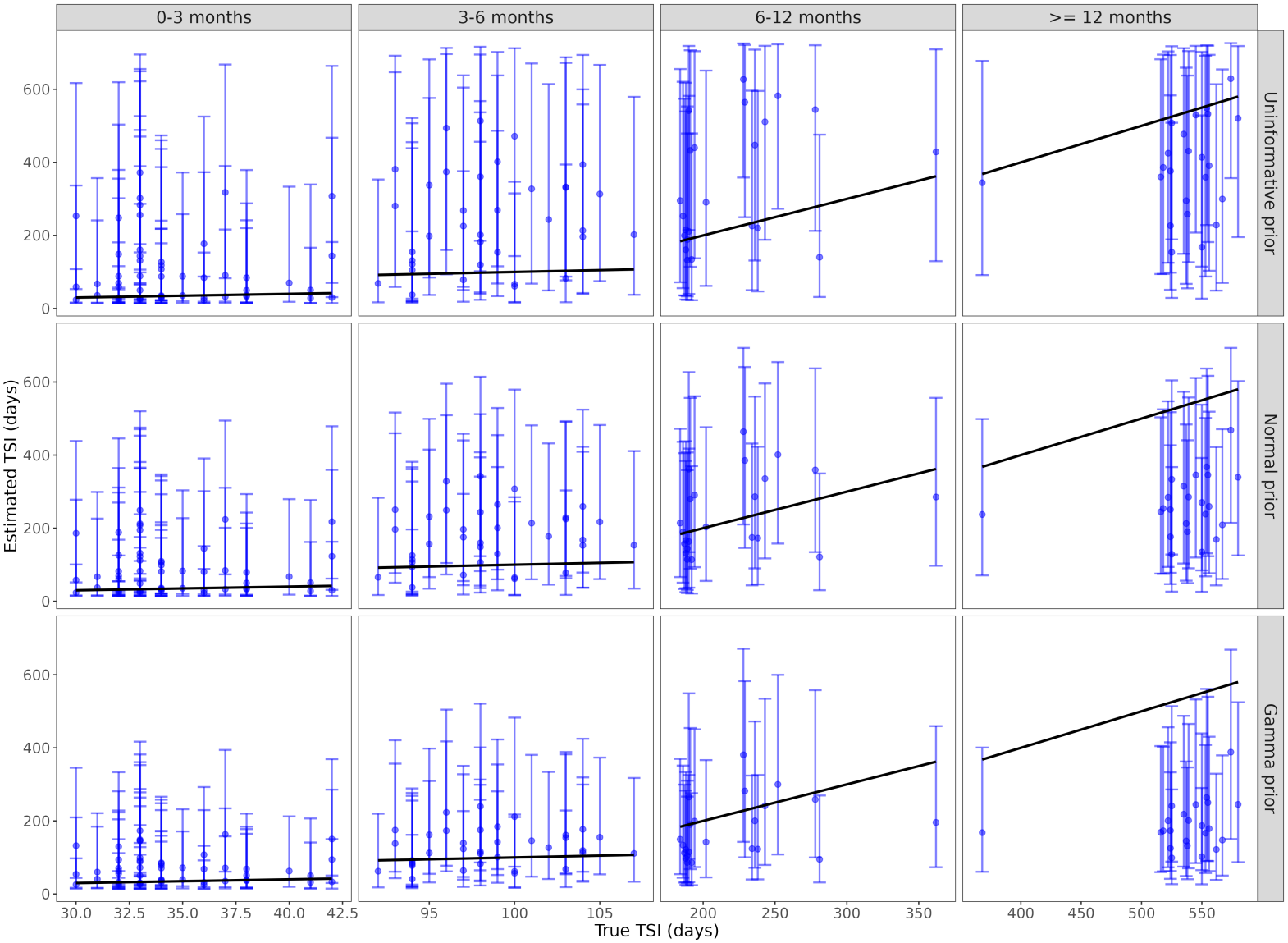
Individual posterior medians (dots) and 95% credible intervals (error bars) for the estimated TSI for each individual sample time in the typhoidal *Salmonella* 5–15-year-old dataset using a single serological sample for estimation. The black line represents the true TSI. Plots are separated by the prior placed on *α* and by true TSI bin to clearly distinguish how estimation and uncertainty vary over time and different modelling conditions.

**S12 Fig.**
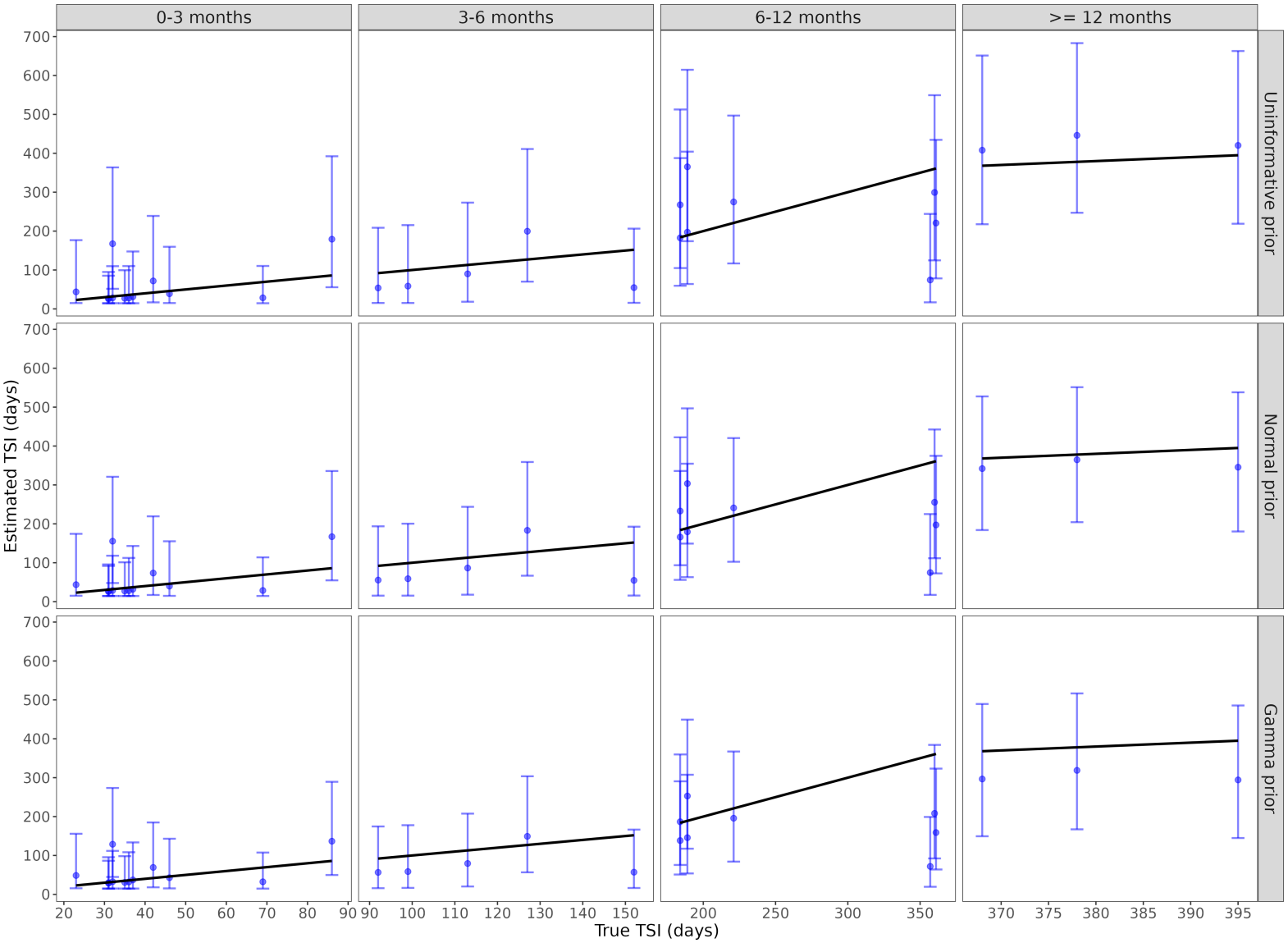
Individual posterior medians (dots) and 95% credible intervals (error bars) for the estimated TSI for each individual sample time in the *P. falciparum* primary infected dataset using a single serological sample for estimation. The black line represents the true TSI. Plots are separated by the prior placed on *α* and by true TSI bin to clearly distinguish how estimation and uncertainty vary over time and different modelling conditions.

**S13 Fig.**
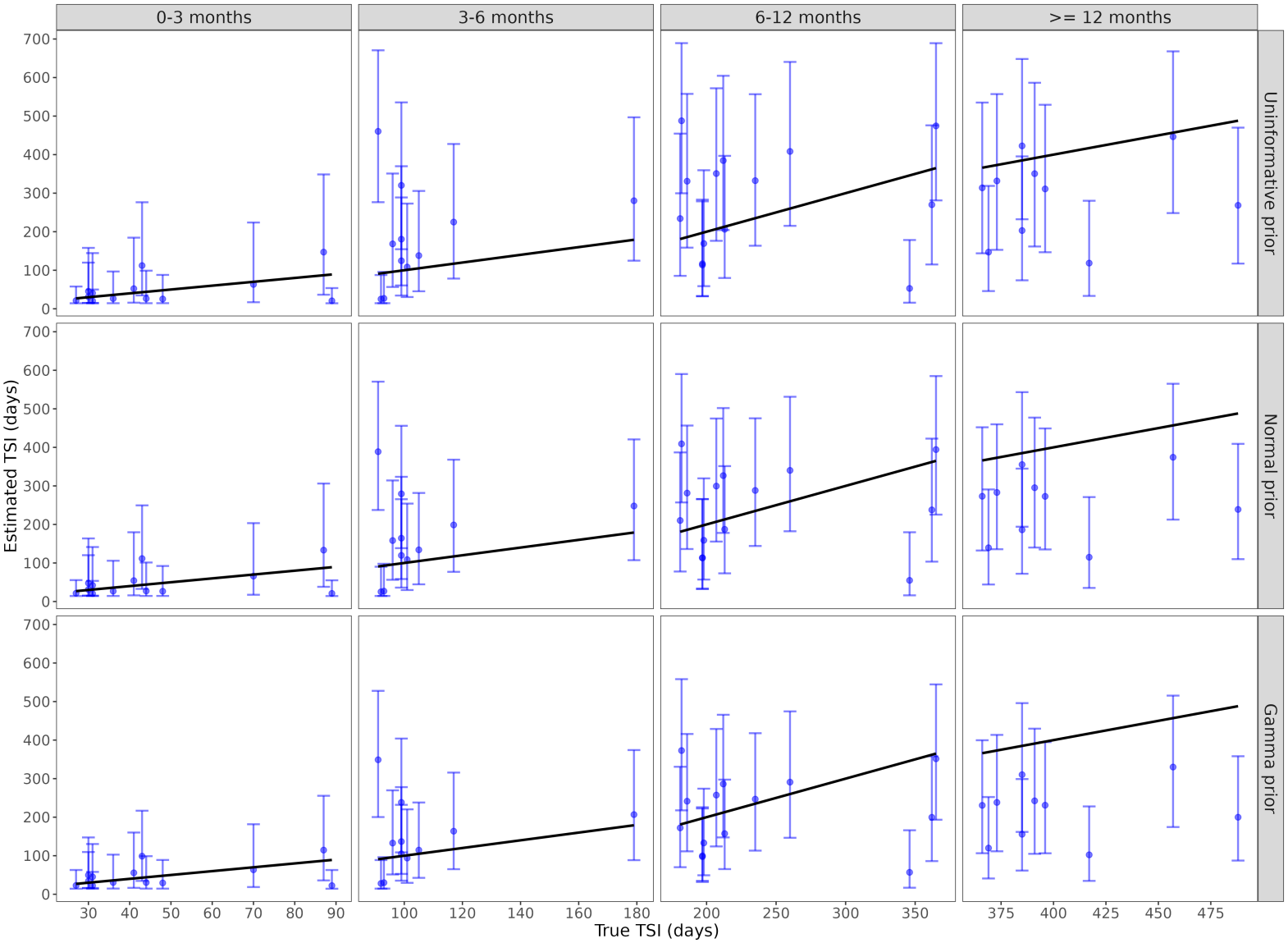
Individual posterior medians (dots) and 95% credible intervals (error bars) for the estimated TSI for each individual sample time in the *P. falciparum* previously exposed dataset using a single serological sample for estimation. The black line represents the true TSI. Plots are separated by the prior placed on *α* and by true TSI bin to clearly distinguish how estimation and uncertainty vary over time and different modelling conditions.

**S14 Fig.**
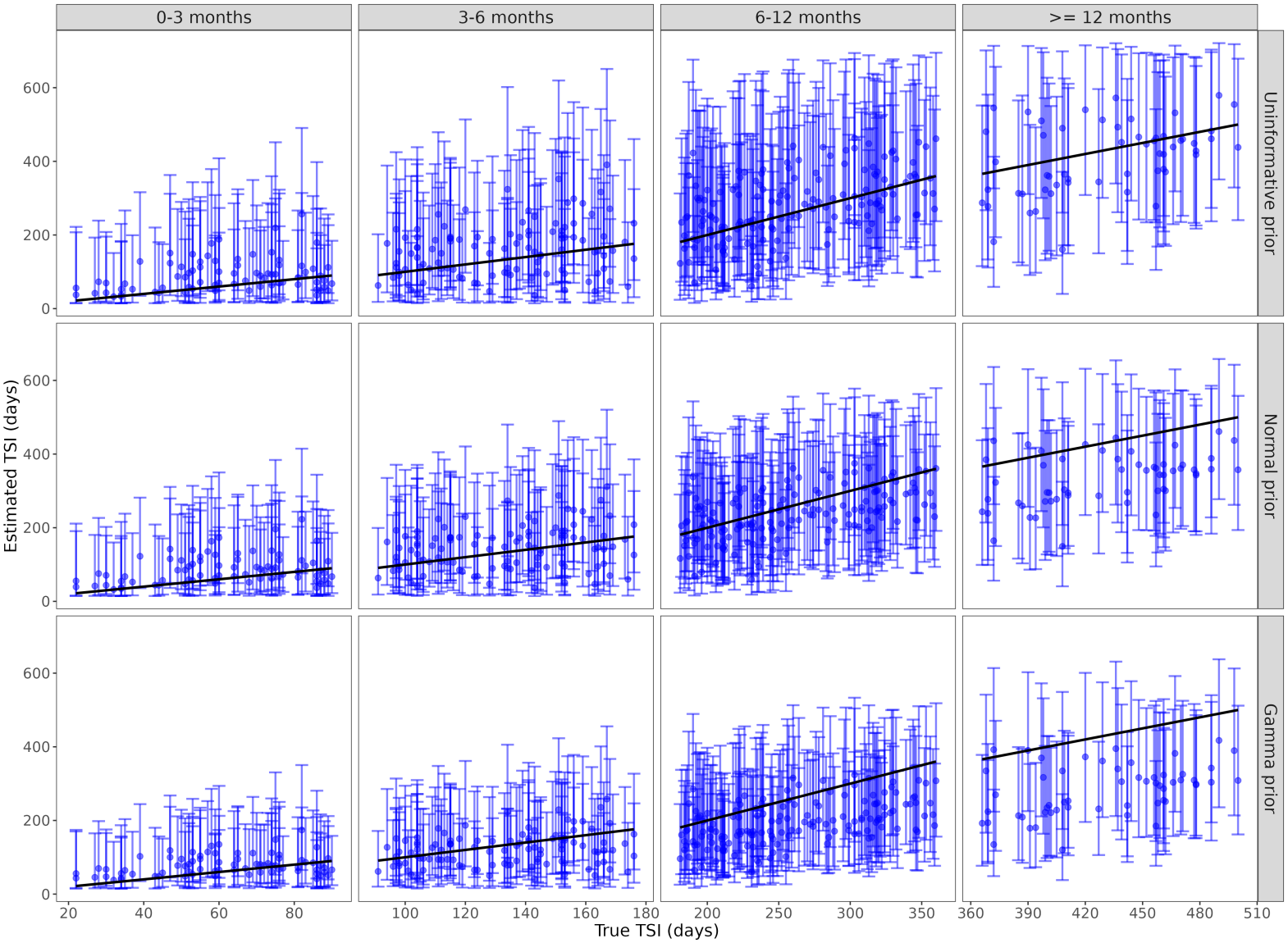
Individual posterior medians (dots) and 95% credible intervals (error bars) for the estimated TSI for each individual sample time in the simulated dataset using a single serological sample for estimation. The black line represents the true TSI. Plots are separated by the prior placed on *α* and by true TSI bin to clearly distinguish how estimation and uncertainty vary over time and different modelling conditions.

**S15 Fig.**
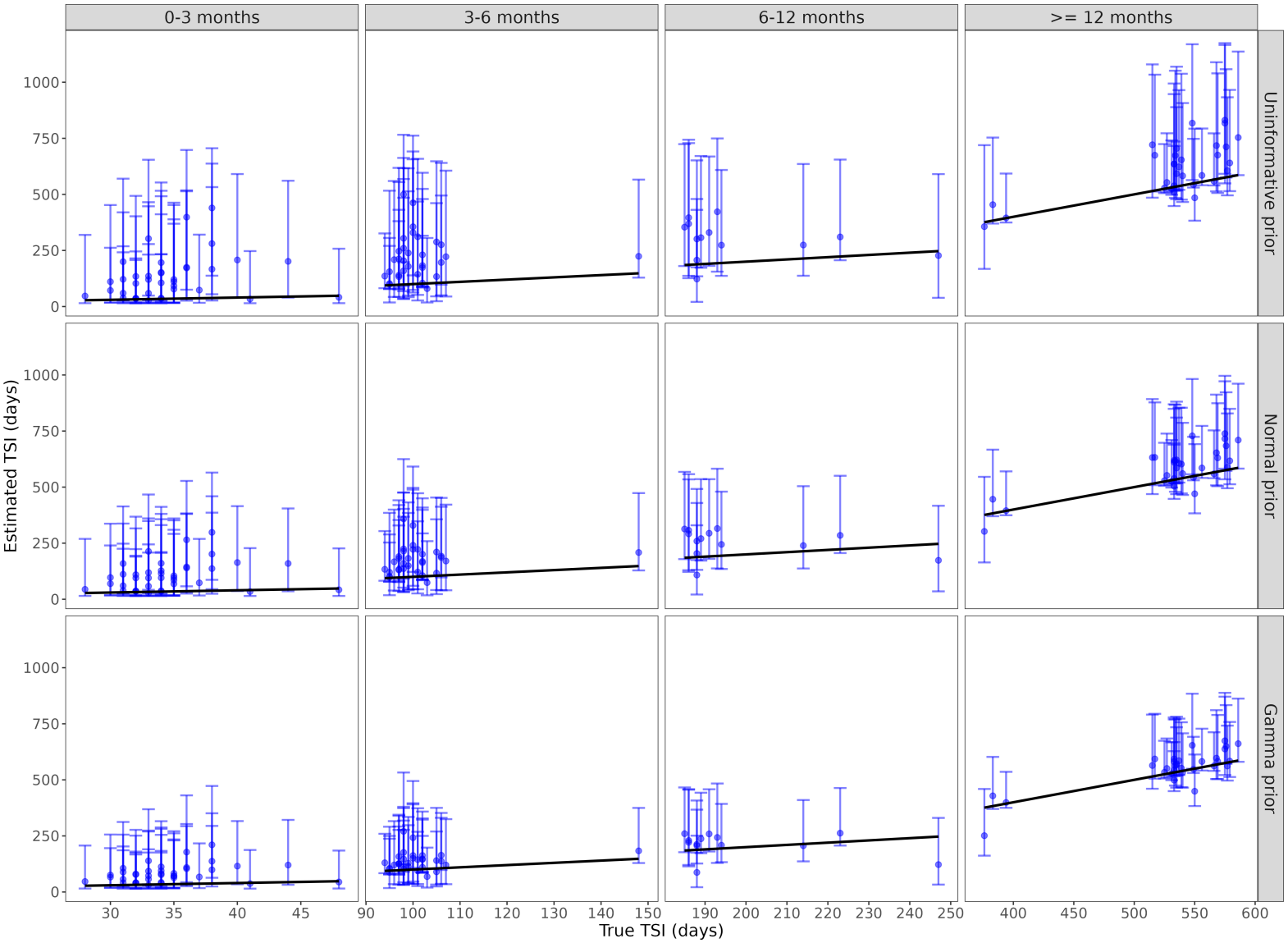
Individual posterior medians (dots) and 95% credible intervals (error bars) for the estimated TSI for each individual sample time in the typhoidal *Salmonella <* 5-year-old dataset using two samples for estimation. The black line represents the true TSI. Plots are separated by the prior placed on *α* and by true TSI bin to clearly distinguish how estimation and uncertainty vary over time and different modelling conditions.

**S16 Fig.**
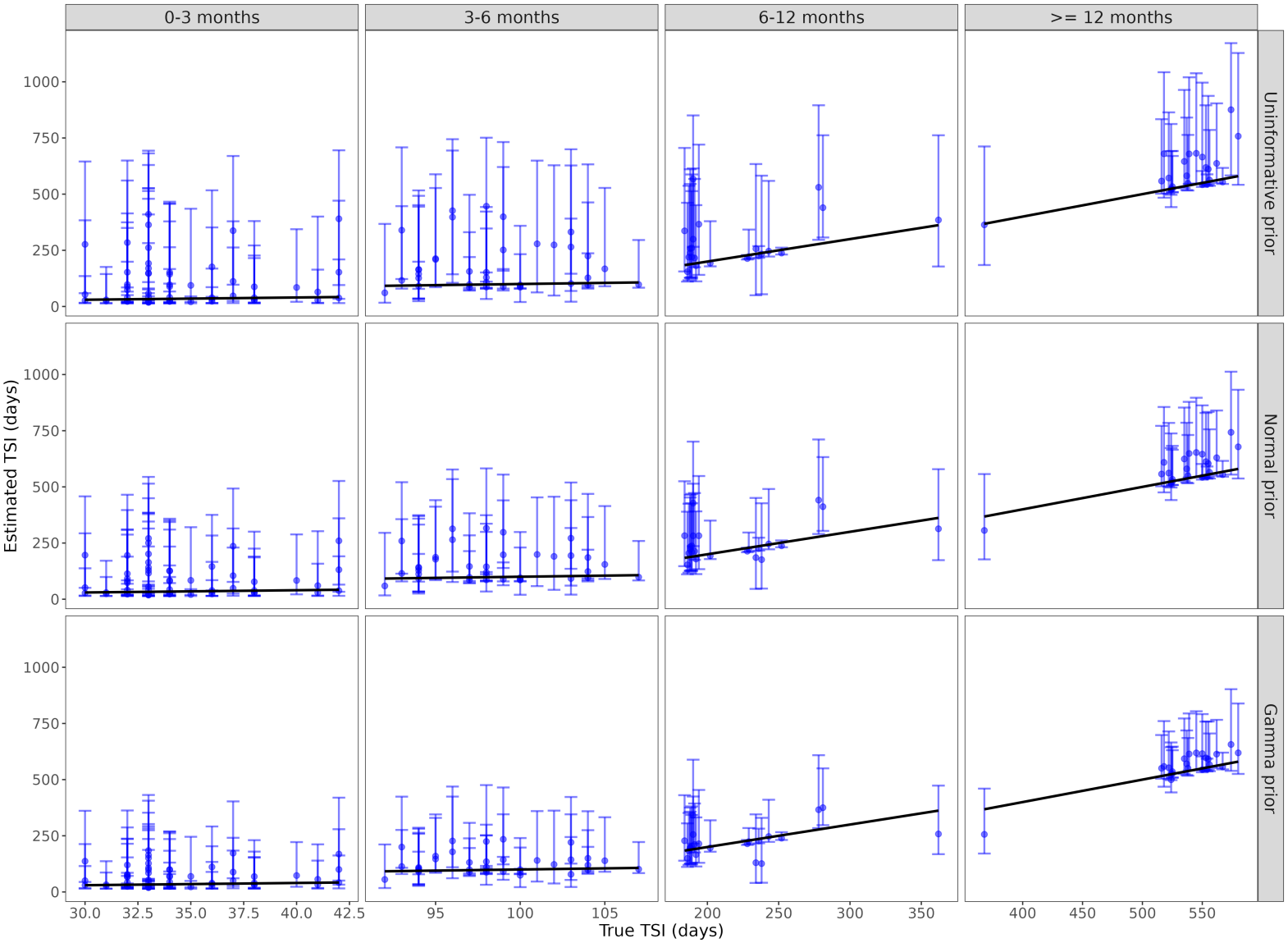
Individual posterior medians (dots) and 95% credible intervals (error bars) for the estimated TSI for each individual sample time in the typhoidal *Salmonella* 5–15-year-old dataset using two samples for estimation. The black line represents the true TSI. Plots are separated by the prior placed on *α* and by true TSI bin to clearly distinguish how estimation and uncertainty vary over time and different modelling conditions.

**S17 Fig.**
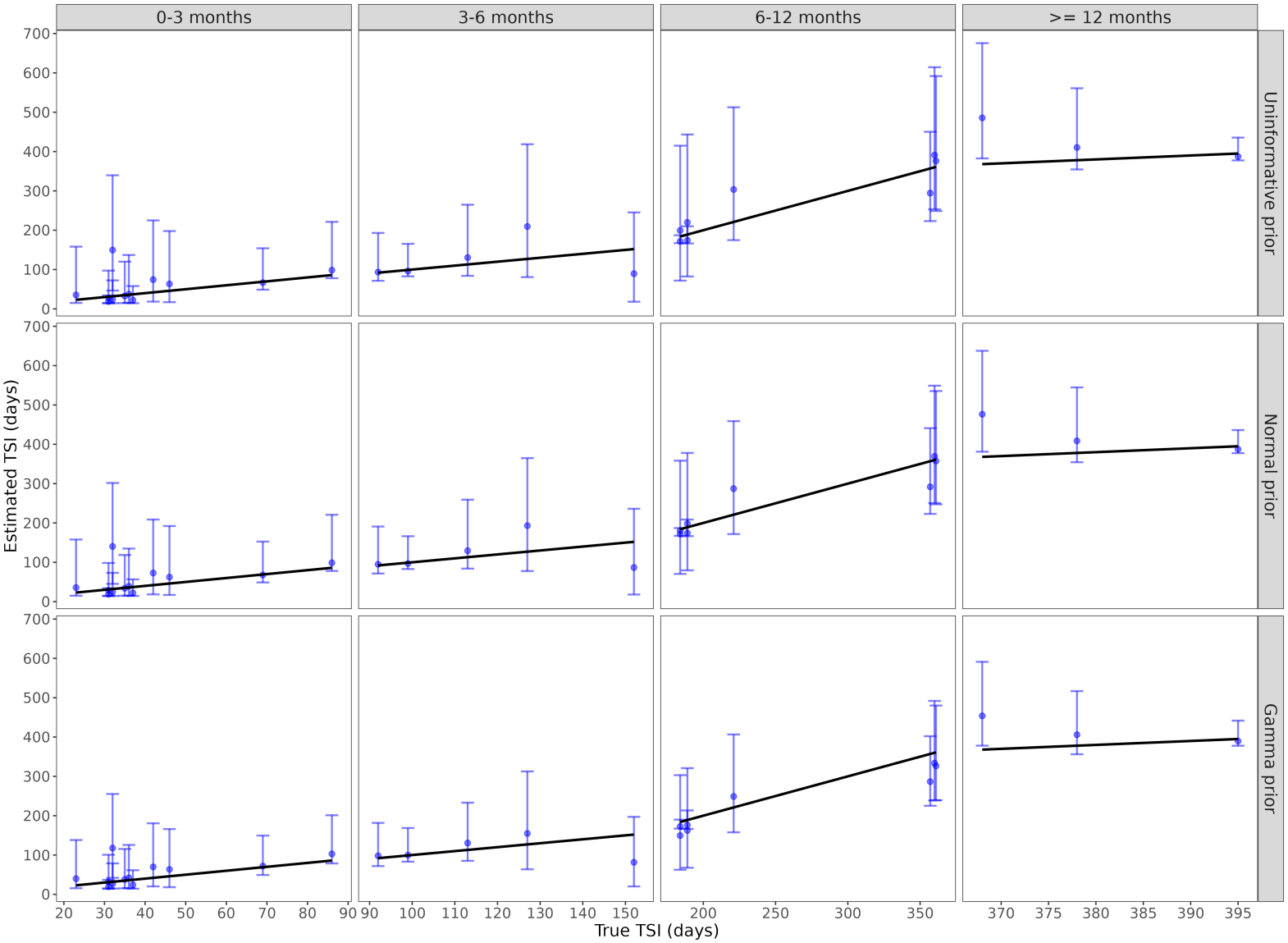
Individual posterior medians (dots) and 95% credible intervals (error bars) for the estimated TSI for each individual sample time in the *P. falciparum* primary infected dataset using two samples for estimation. The black line represents the true TSI. Plots are separated by the prior placed on *α* and by true TSI bin to clearly distinguish how estimation and uncertainty vary over time and different modelling conditions.

**S18 Fig.**
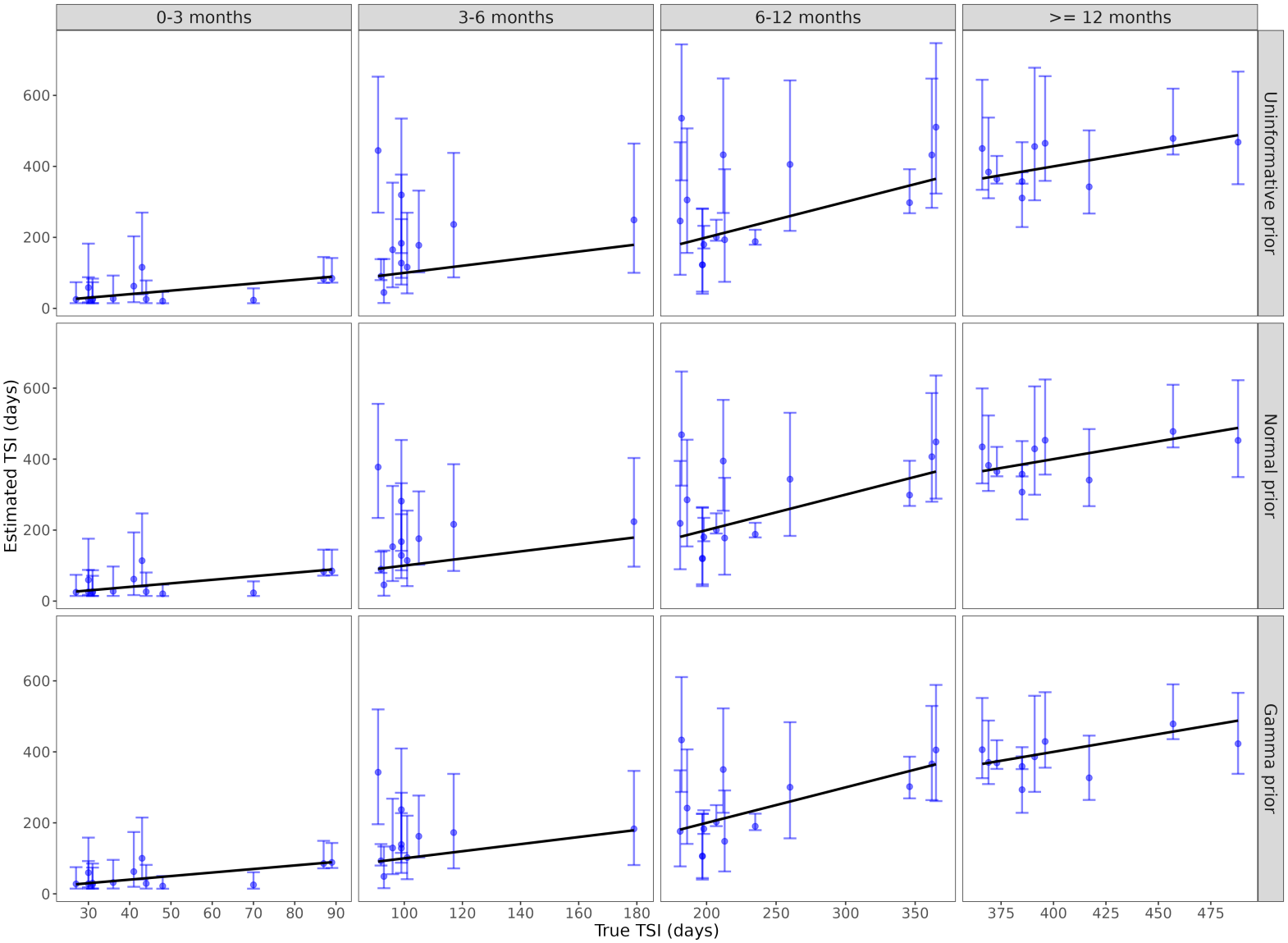
Individual posterior medians (dots) and 95% credible intervals (error bars) for the estimated TSI for each individual sample time in the *P. falciparum* previously exposed dataset using two samples for estimation. The black line represents the true TSI. Plots are separated by the prior placed on *α* and by true TSI bin to clearly distinguish how estimation and uncertainty vary over time and different modelling conditions.

**S19 Fig.**
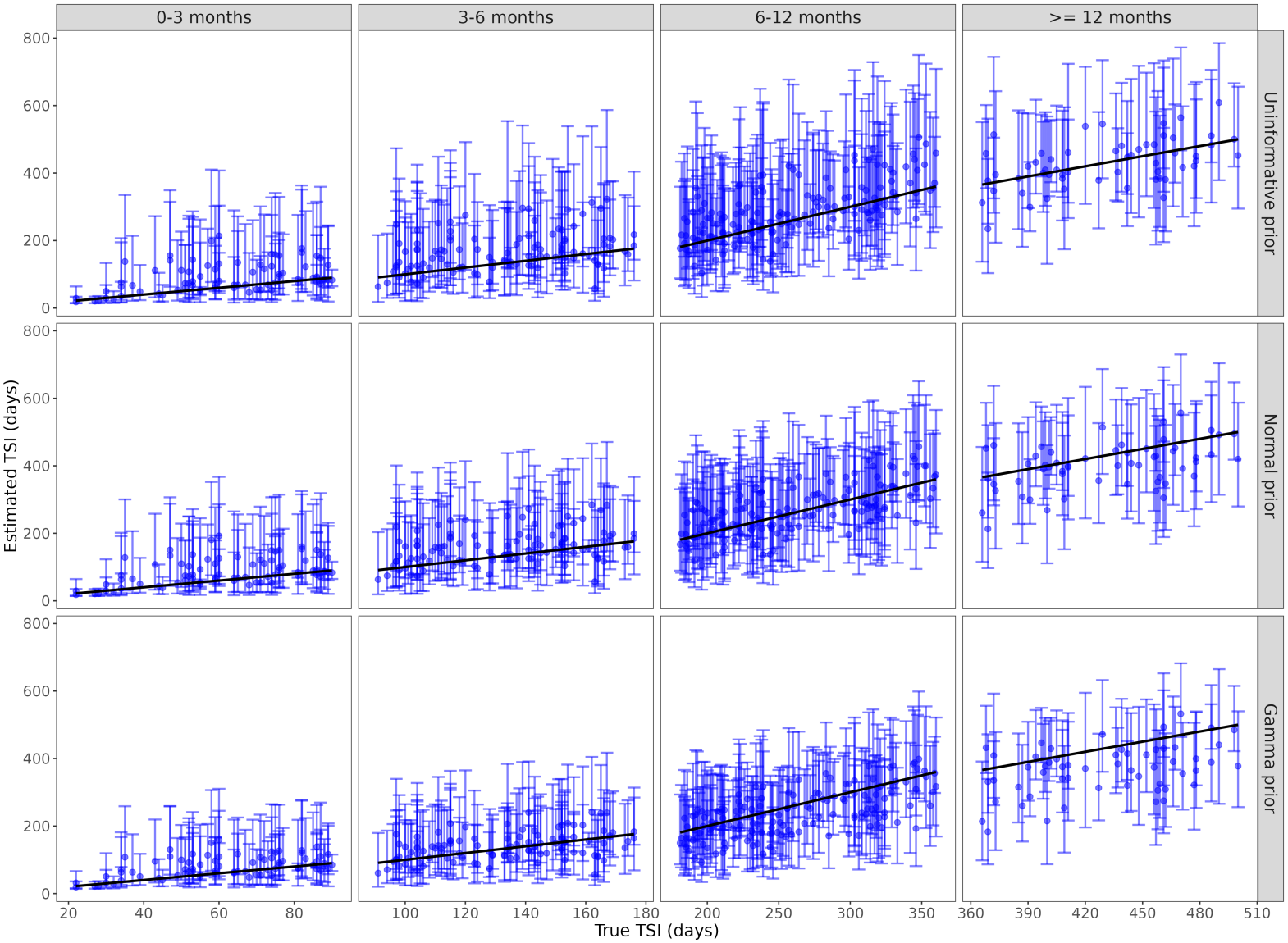
Individual posterior medians (dots) and 95% credible intervals (error bars) for the estimated TSI for each individual sample time in the simulated dataset using two samples for estimation. The black line represents the true TSI. Plots are separated by the prior placed on *α* and by true TSI bin to clearly distinguish how estimation and uncertainty vary over time and different modelling conditions.

**S20 Fig.**
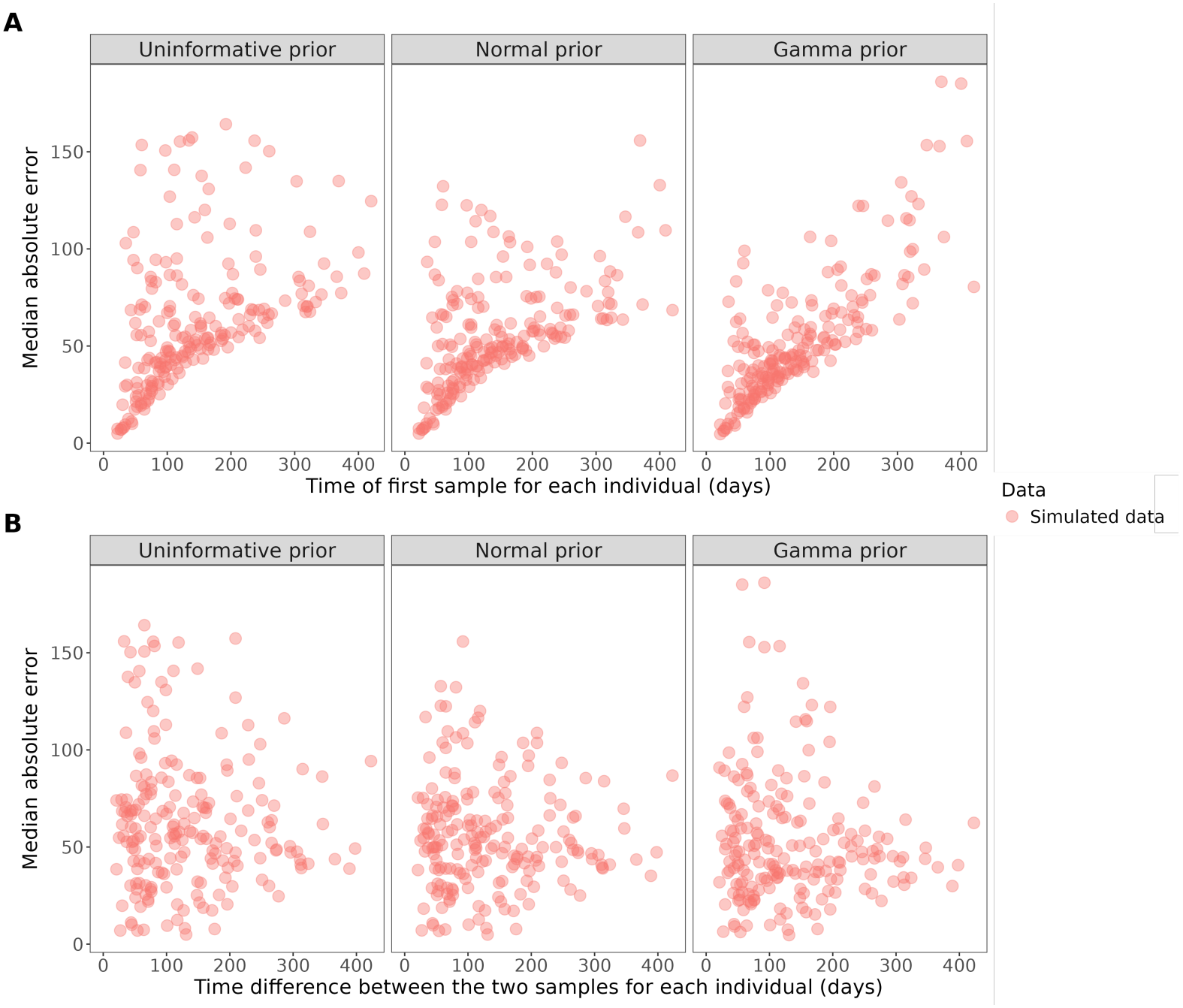
Correlation between the median absolute error of TSI recovery and the timing of samples included in the simulated two samples used for TSI estimation. Subplot A shows the correlation between median absolute error and the time of the first sample. In contrast, subplot B shows the correlation between the median absolute error and the time difference between the two samples. Dots represent individual sample times used for prediction and are coloured by their cohort. Plots are faceted by the prior placed on *α*.

**S21 Fig.**
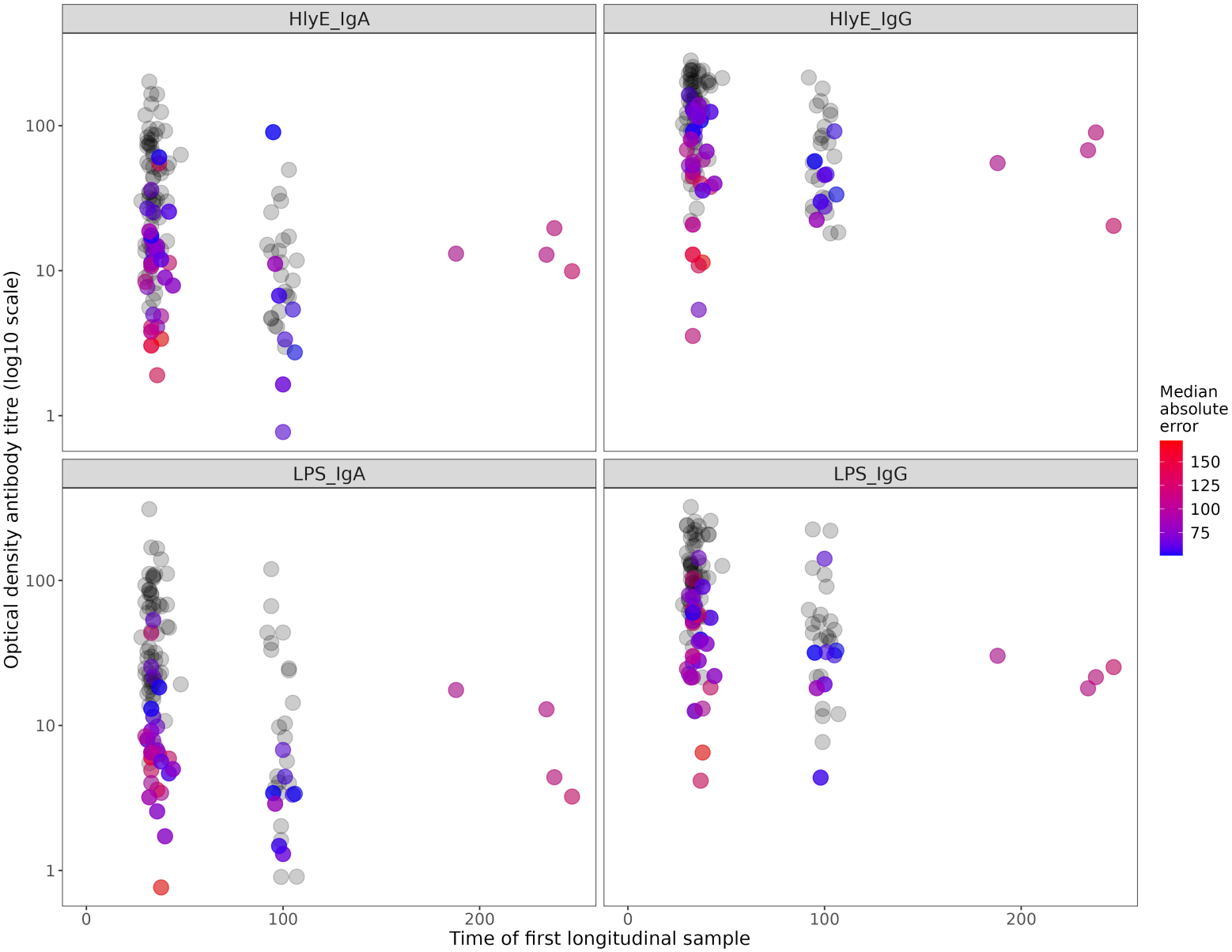
Comparison of time of first sample (of two samples used for TSI estimation) and antibody titre across the different antibody classes and antigens available in the typhoidal *Salmonella* dataset. Each dot (coloured or grey) represents the time of first sample for each individual in either the *<* 5-year-old cohort or 5–15-year-old cohort. We coloured dots with a median absolute error over 50 days according to the increase in error from results using the gamma prior.

**S22 Fig.**
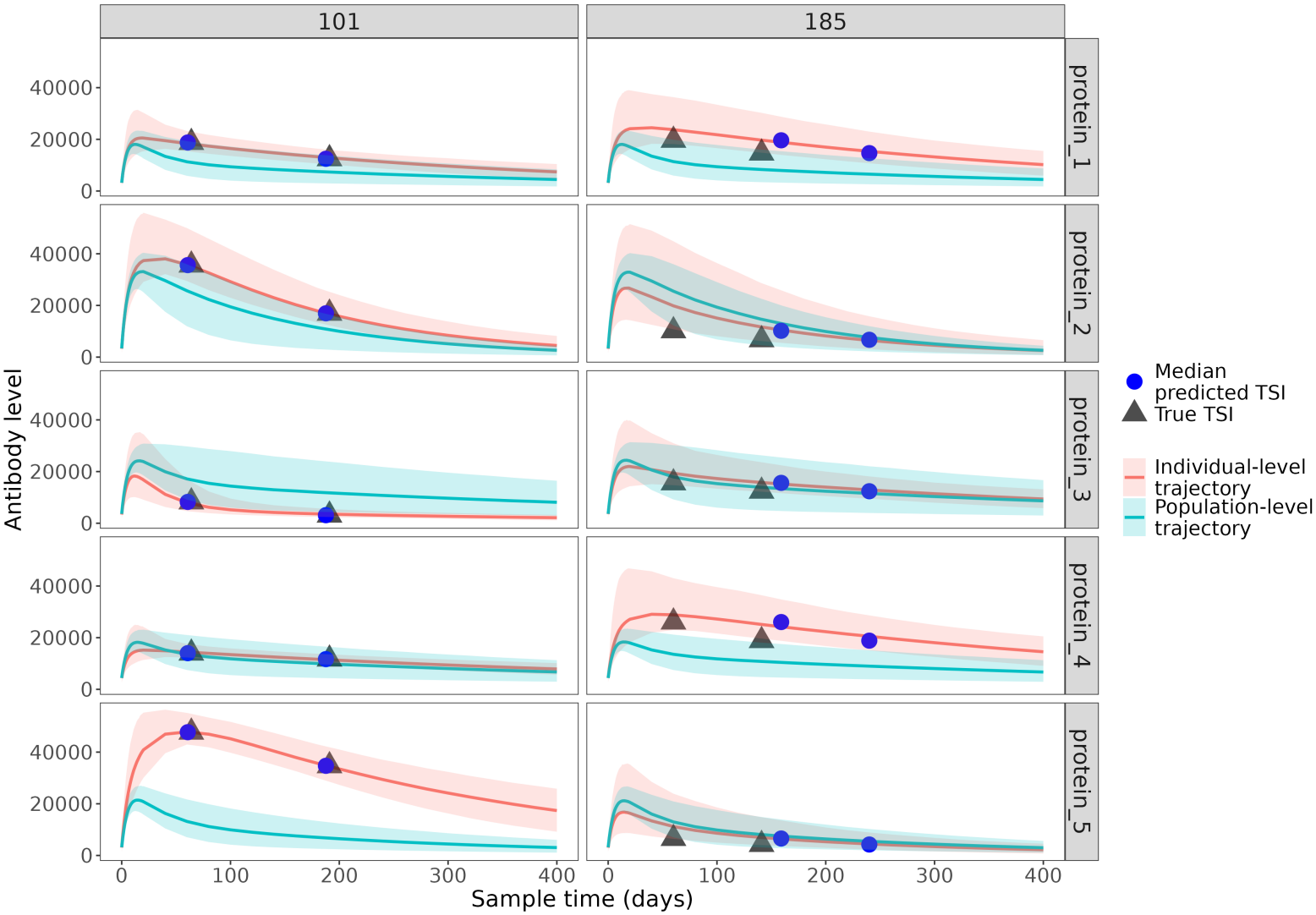
Individual-level and population-level antibody kinetics for two individuals from the simulated data cohort. Population-level antibody kinetics show the posterior predictive median (blue line) and 95% posterior predictive interval (blue ribbon) of the posterior predictive distribution, using posterior estimates of the population-level model parameters. Individual-level antibody kinetics show the posterior predictive median (red line) and 95% posterior predictive interval (red ribbon) of the posterior predictive distribution, using posterior estimates of the individual-level model parameters for the individual for whom we estimated the TSI (individual 101 or 185), based on two samples with a gamma prior on *α*. The true TSI (black triangles) is similar between the two individuals, individual 101 had sample times of 64 and 191 days and individual 185 had sample times of 60 and 141 days. The median of the posterior distribution of TSI for each individual (blue dots) is plotted against their true TSI. Both true TSI and predicted TSI are plotted against the simulated antibody titre associated with the true TSI.

**S23 Fig.**
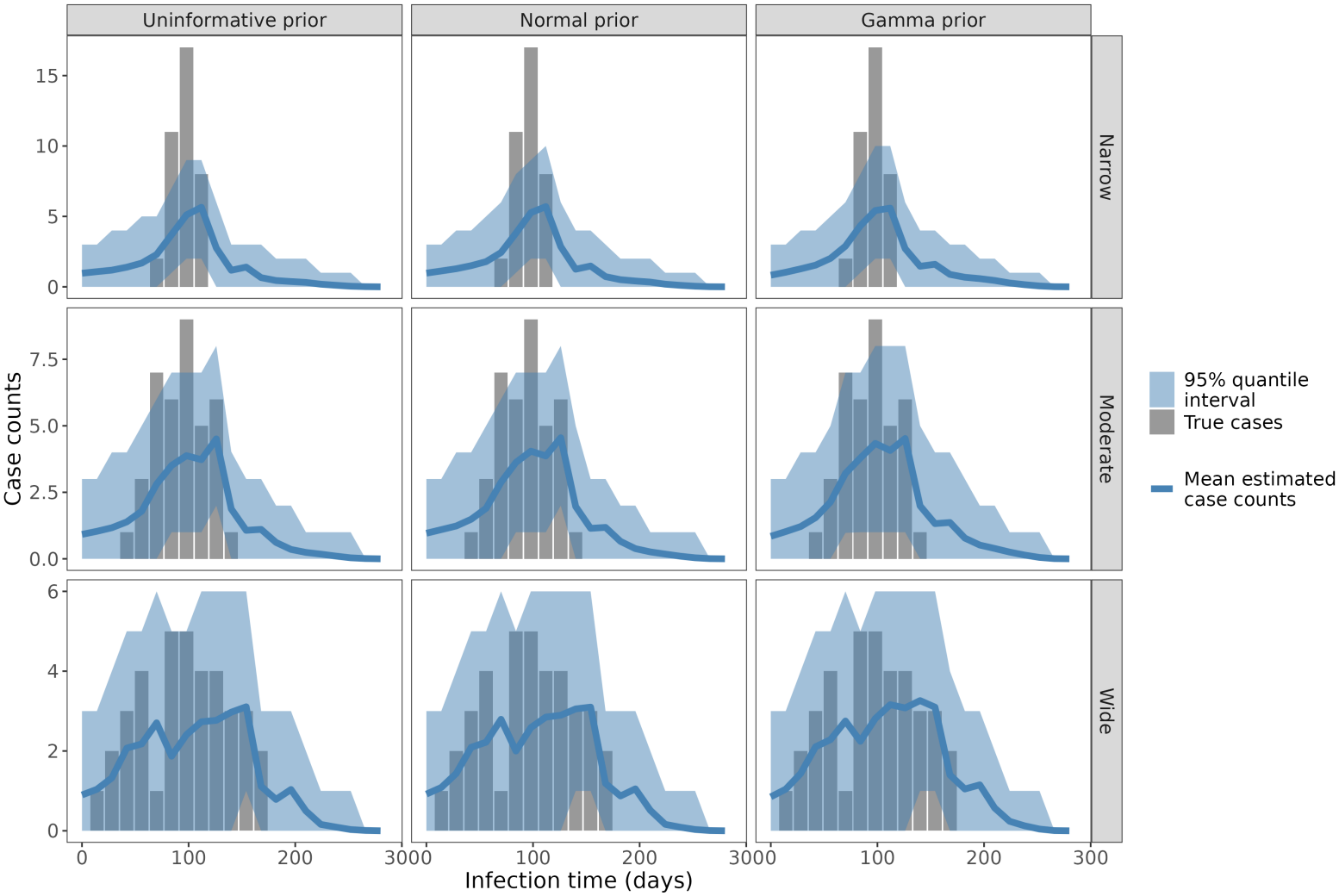
Estimated case counts during a simulated outbreak of *P. falciparum* across different outbreak scenarios and the different priors used to estimate *α*. Individuals from both the primary infected and previously exposed *P. falciparum* cohorts were used to simulate and estimate the outbreak wave. The grey bars represent the true simulated case counts. The solid blue line represents the mean estimated case counts and the blue ribbon the 95% quantile interval of estimated case counts, both calculated from the individual posterior estimates for *α*. The results shown are computed using posterior estimates for *α* when TSI was estimated using two serological samples.

**S24 Fig.**
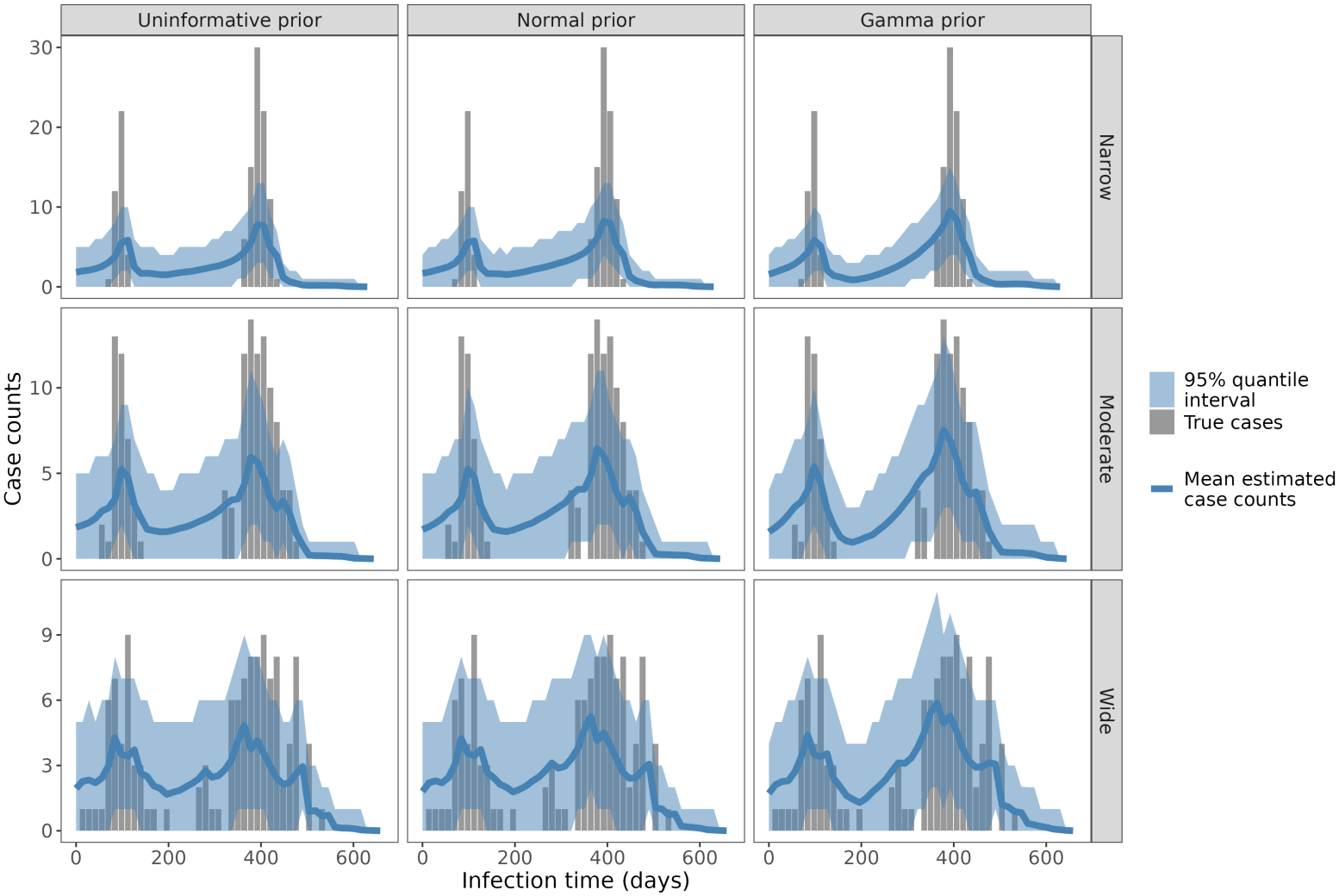
Estimated case counts during a simulated outbreak of typhoidal *Salmonella* across different outbreak scenarios and the different priors used to estimate *α*. Individuals from both age cohorts of the typhoid data were used to simulate and estimate the outbreak wave. The grey bars represent the true simulated case counts. The solid blue line represents the mean estimated case counts and the blue ribbon the 95% quantile interval of estimated case counts, both calculated from the individual posterior estimates for *α*. The results shown are computed using posterior estimates for *α* when TSI was estimated using two serological samples.

**S25 Fig.**
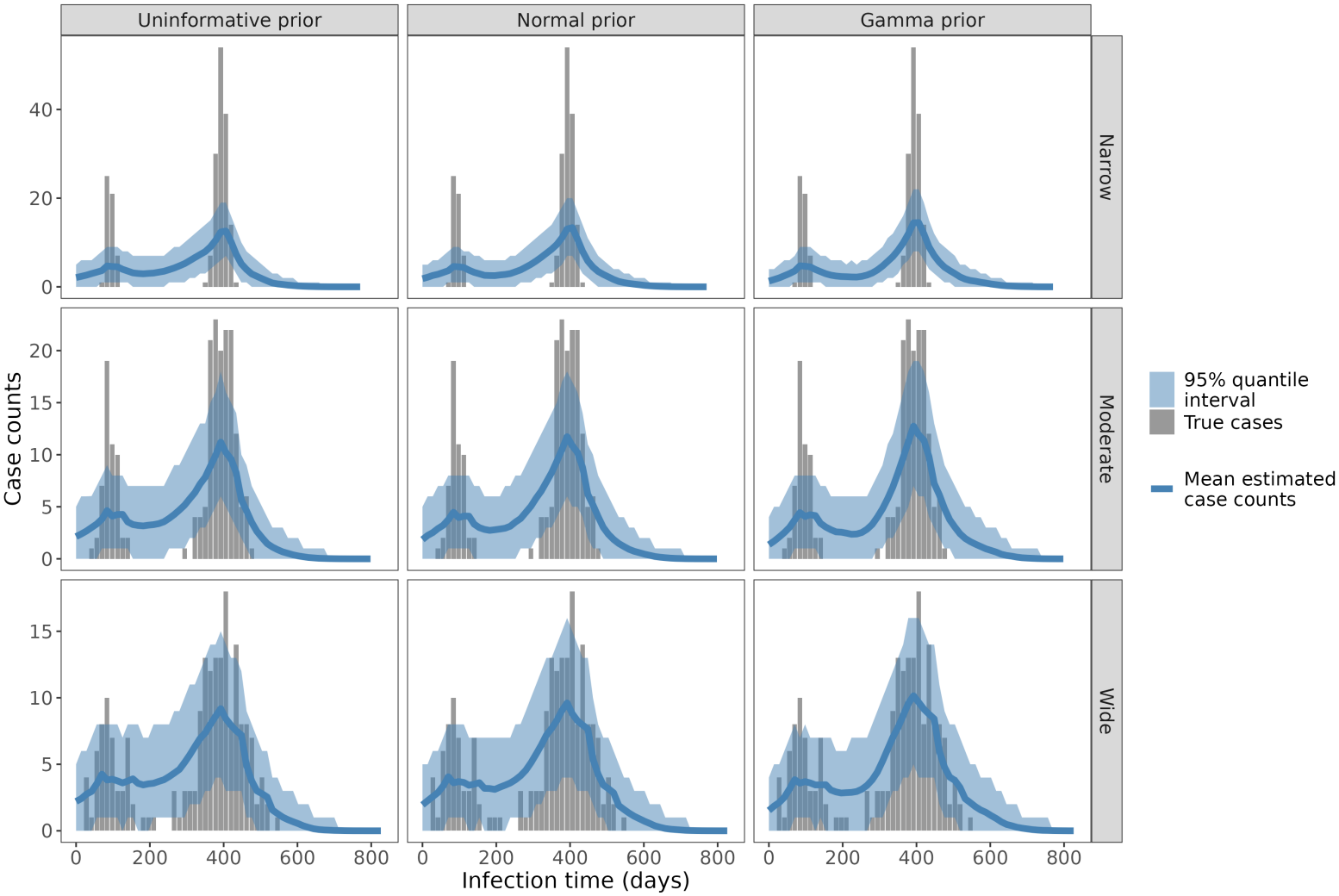
Estimated case counts during a simulated outbreak of a hypothetical disease across different outbreak scenarios and the different priors used to estimate *α*. Individuals from the simulated data were used to simulate and estimate the outbreak wave. The grey bars represent the true simulated case counts. The solid blue line represents the mean estimated case counts and the blue ribbon the 95% quantile interval of estimated case counts, both calculated from the individual posterior estimates for *α*. The results shown are computed using posterior estimates for *α* when TSI was estimated using two serological samples.

**S26 Fig.**
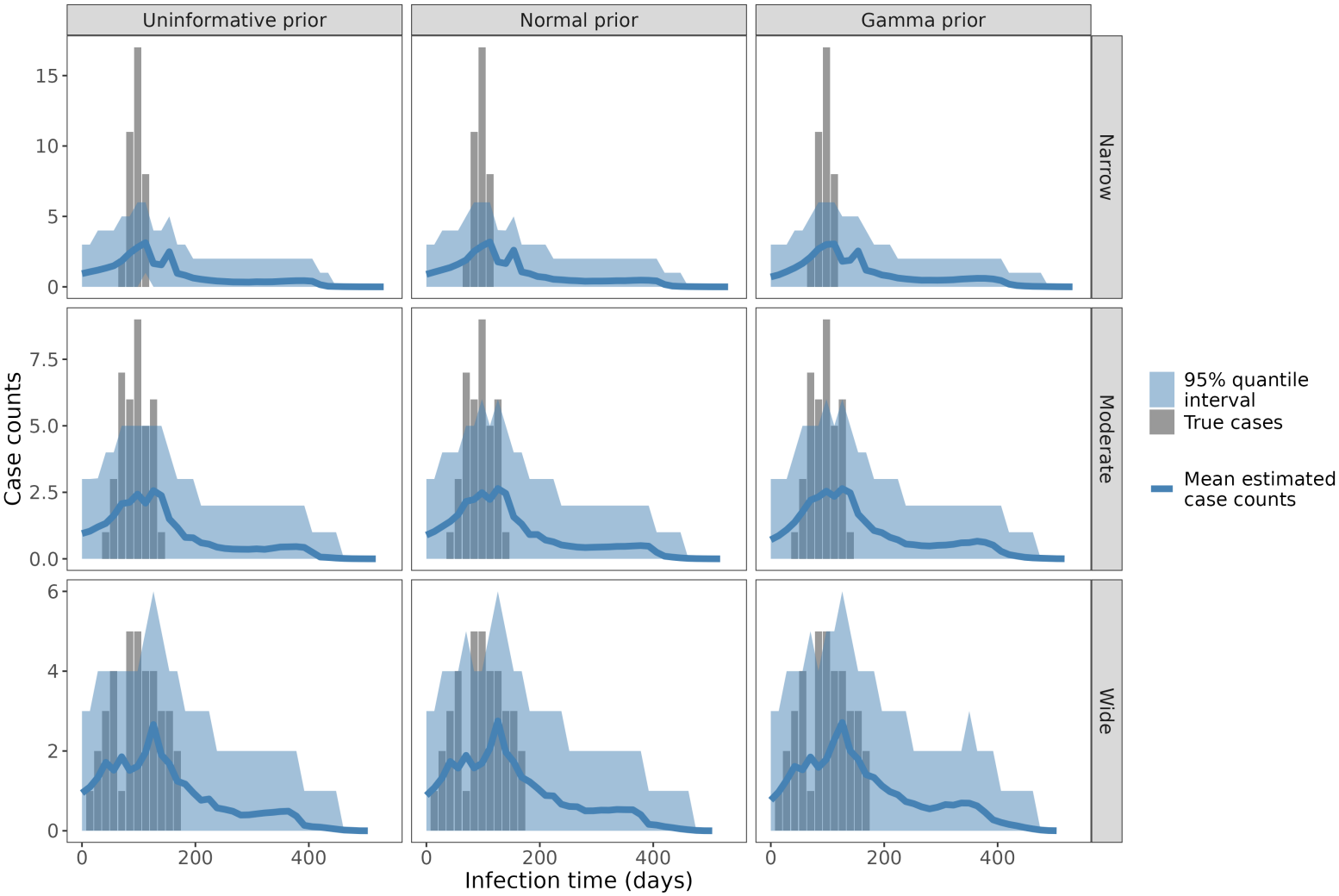
Estimated case counts during a simulated outbreak of *P. falciparum* across different outbreak scenarios and the different priors used to estimate *α*. Individuals from both the primary infected and previously exposed *P. falciparum* cohorts were used to simulate and estimate the outbreak wave. The grey bars represent the true simulated case counts. The solid blue line represents the mean estimated case counts and the blue ribbon the 95% quantile interval of estimated case counts, both calculated from the individual posterior estimates for *α*. The results shown are computed using posterior estimates for *α* when TSI was estimated using one serological sample.

**S27 Fig.**
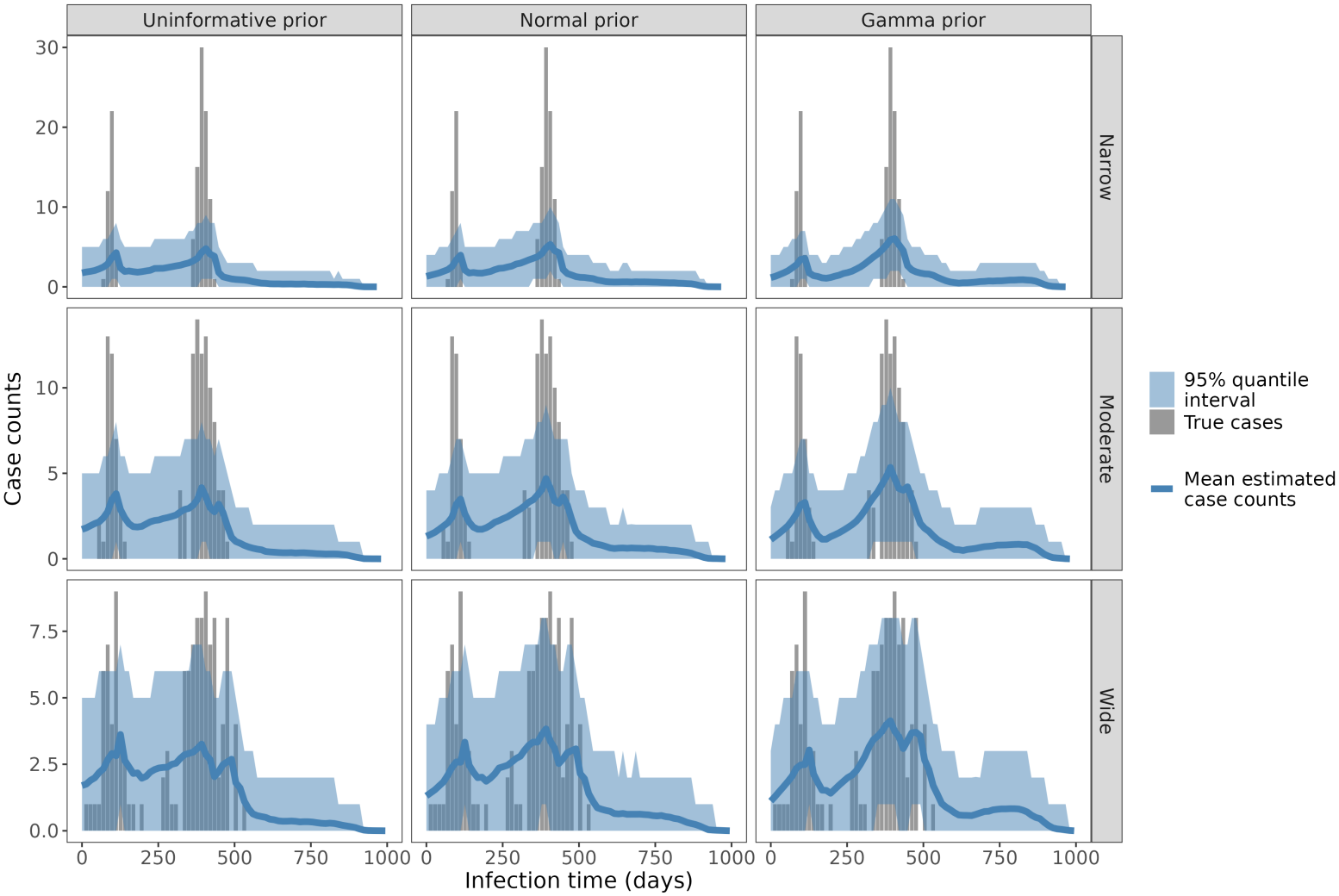
Estimated case counts during a simulated outbreak of typhoidal *Salmonella* across different outbreak scenarios and the different priors used to estimate *α*. Individuals from both age cohorts of the typhoid data were used to simulate and estimate the outbreak wave. The grey bars represent the true simulated case counts. The solid blue line represents the mean estimated case counts and the blue ribbon the 95% quantile interval of estimated case counts, both calculated from the individual posterior estimates for *α*. The results shown are computed using posterior estimates for *α* when TSI was estimated using one serological sample.

**S28 Fig.**
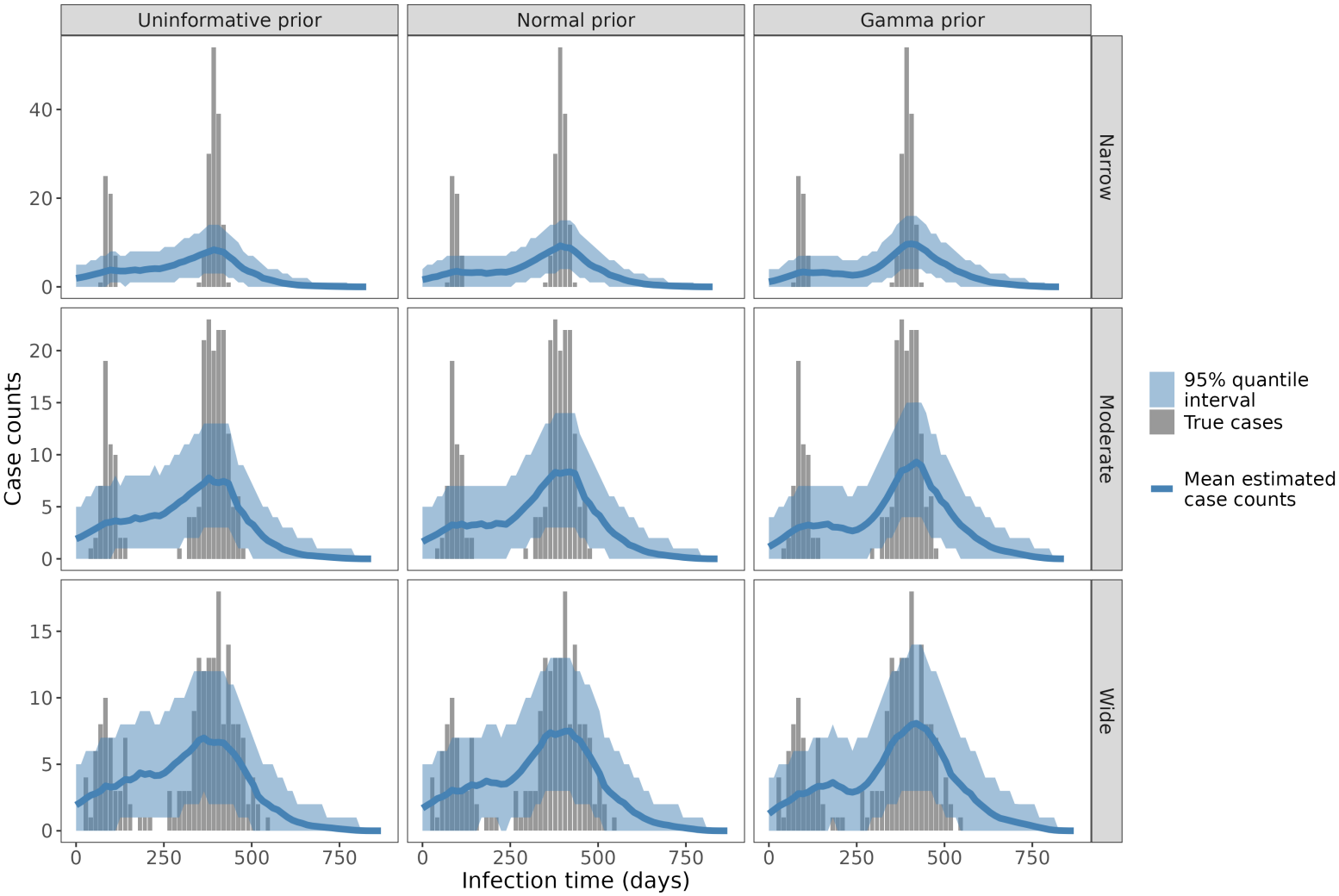
Estimated case counts during a simulated outbreak of a hypothetical disease across different outbreak scenarios and the different priors used to estimate *α*. Individuals from the simulated data were used to simulate and estimate the outbreak wave. The grey bars represent the true simulated case counts. The solid blue line represents the mean estimated case counts and the blue ribbon the 95% quantile interval of estimated case counts, both calculated from the individual posterior estimates for *α*. The results shown are computed using posterior estimates for *α* when TSI was estimated using one serological sample.

**S29 Fig.**
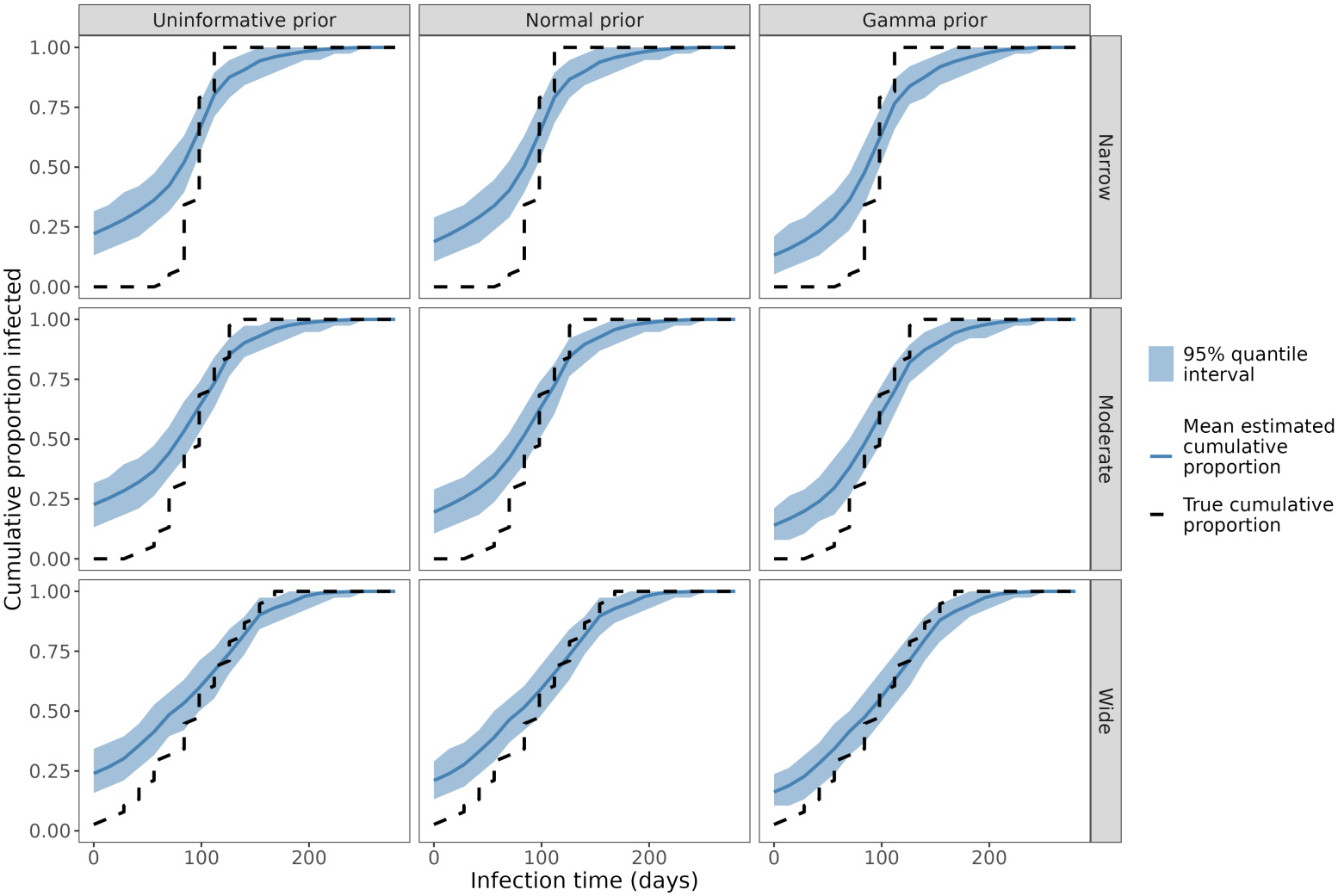
Estimated cumulative proportion of individuals infected during a simulated outbreak of *P. falciparum* across different outbreak scenarios and the different priors used to estimate *α*. Individuals from both the primary infected and previously exposed *P. falciparum* cohorts were used to simulate and estimate the outbreak wave. The black dashed line represent the true cumulative proportion of individuals infected over the duration of the outbreak. The solid blue line and the blue ribbon represent the mean cumulative proportion infected and the 95% quantile interval of the cumulative proportion infected, respectively, both calculated from the individual posterior estimates for *α*. The results shown are computed using posterior estimates for *α* when TSI was estimated using two serological samples.

**S30 Fig.**
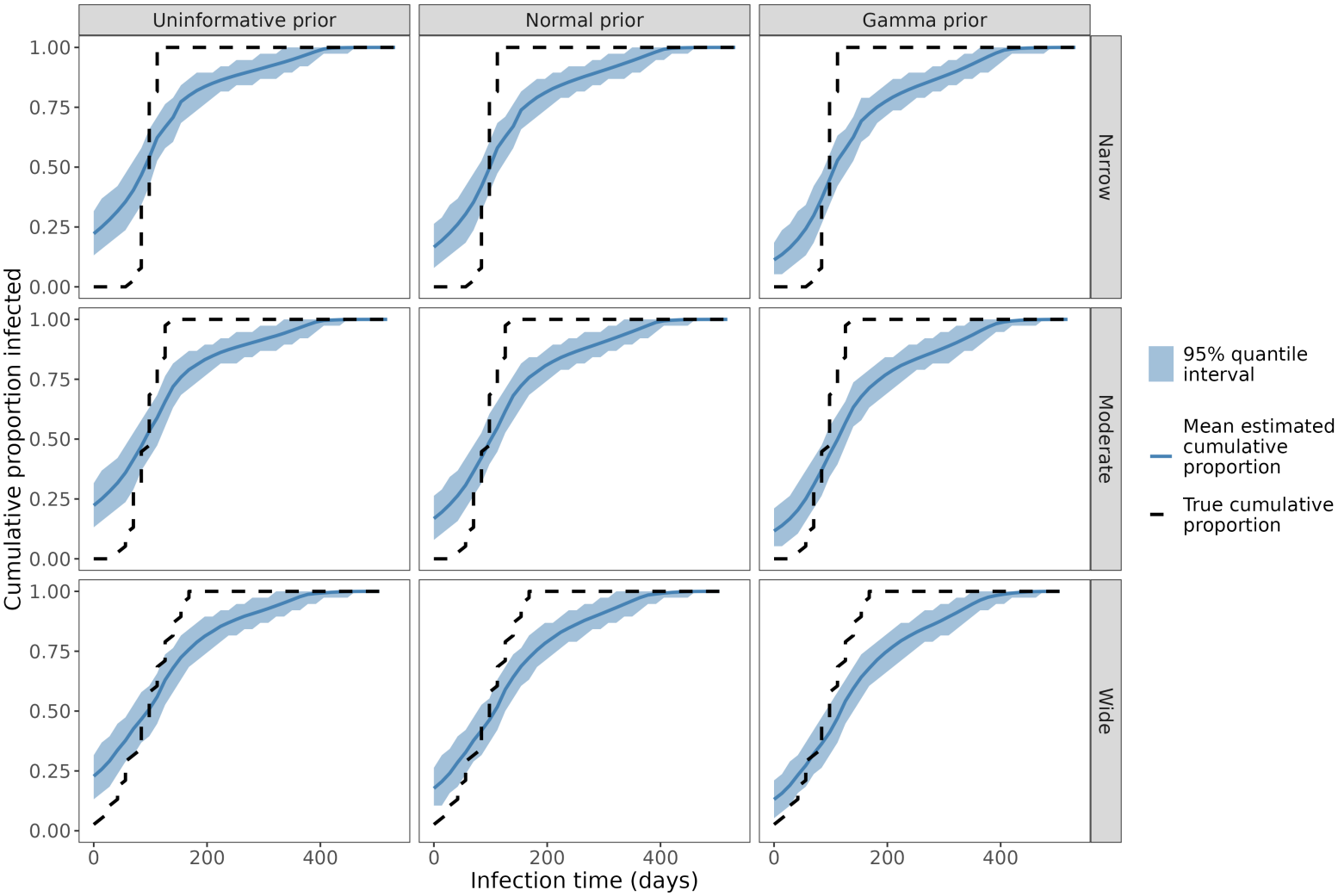
Estimated cumulative proportion of individuals infected during a simulated outbreak of *P. falciparum* across different outbreak scenarios and the different priors used to estimate *α*. Individuals from both the primary infected and previously exposed *P. falciparum* cohorts were used to simulate and estimate the outbreak wave. The black dashed line represent the true cumulative proportion of individuals infected over the duration of the outbreak. The solid blue line and the blue ribbon represent the mean cumulative proportion infected and the 95% quantile interval of the cumulative proportion infected, respectively, both calculated from the individual posterior estimates for *α*. The results shown are computed using posterior estimates for *α* when TSI was estimated using one serological sample.

**S31 Fig.**
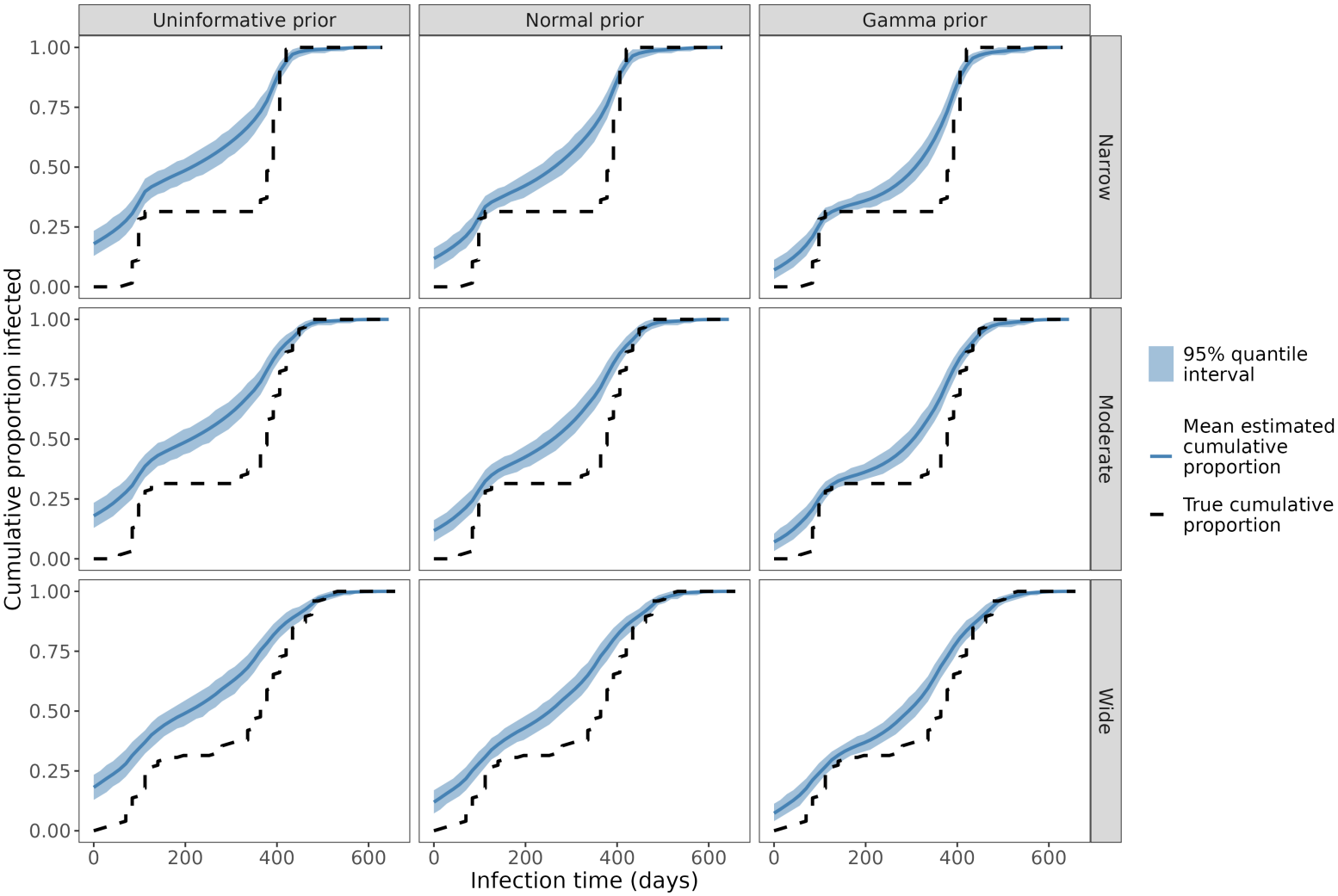
Estimated cumulative proportion of individuals infected during a simulated outbreak of typhoidal *Salmonella* across different outbreak scenarios and the different priors used to estimate *α*. Individuals from both age cohorts of the typhoid data were used to simulate and estimate the outbreak wave. The black dashed line represent the true cumulative proportion of individuals infected over the duration of the outbreak. The solid blue line and the blue ribbon represent the mean cumulative proportion infected and the 95% quantile interval of the cumulative proportion infected, respectively, both calculated from the individual posterior estimates for *α*. The results shown are computed using posterior estimates for *α* when TSI was estimated using two serological samples.

**S32 Fig.**
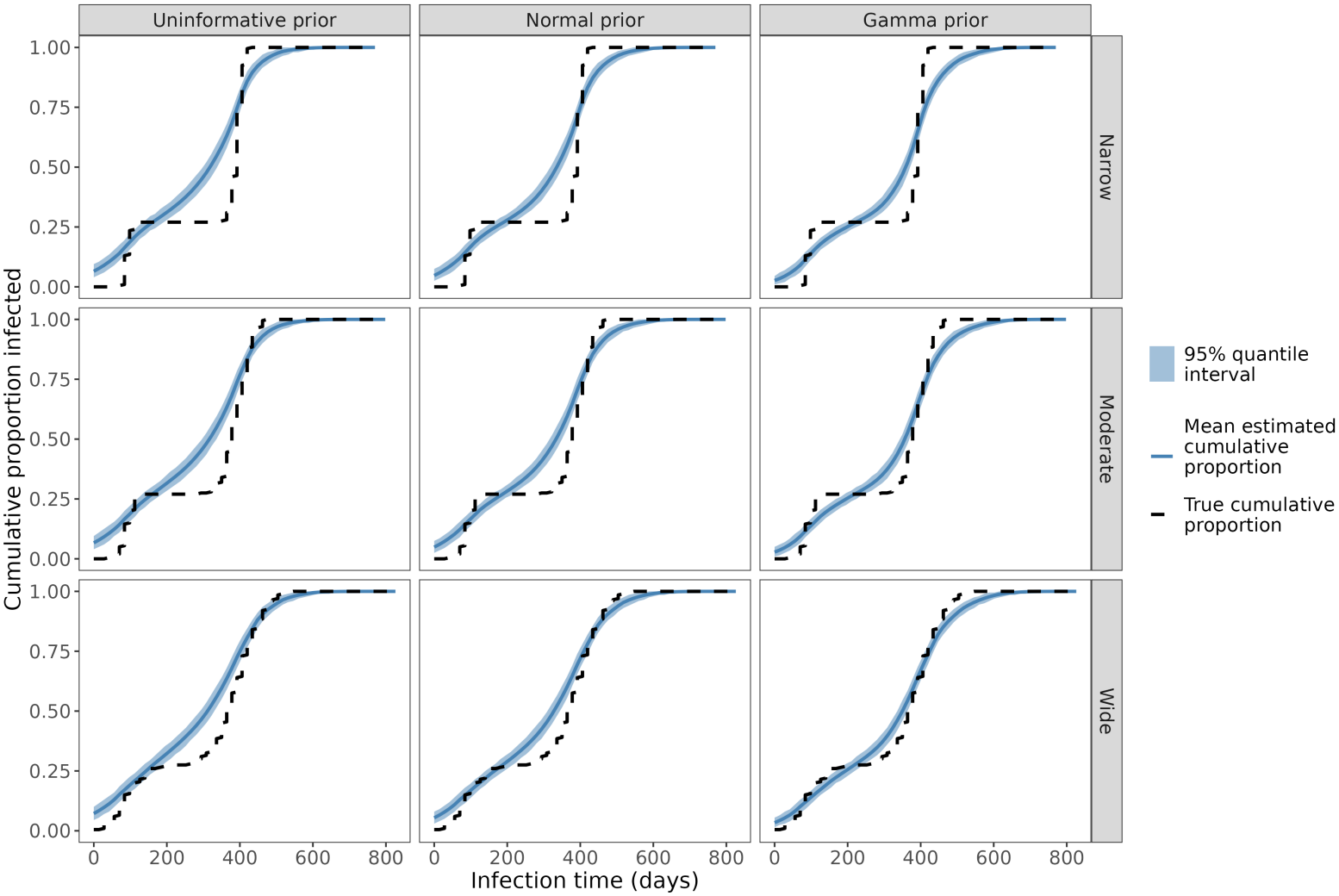
Estimated cumulative proportion of individuals infected during a simulated outbreak of a hypothetical disease across different outbreak scenarios and the different priors used to estimate *α*. Individuals from the simulated data were used to simulate and estimate the outbreak wave. The black dashed line represent the true cumulative proportion of individuals infected over the duration of the outbreak. The solid blue line and the blue ribbon represent the mean cumulative proportion infected and the 95% quantile interval of the cumulative proportion infected, respectively, both calculated from the individual posterior estimates for *α*. The results shown are computed using posterior estimates for *α* when TSI was estimated using two serological samples.

**S33 Fig.**
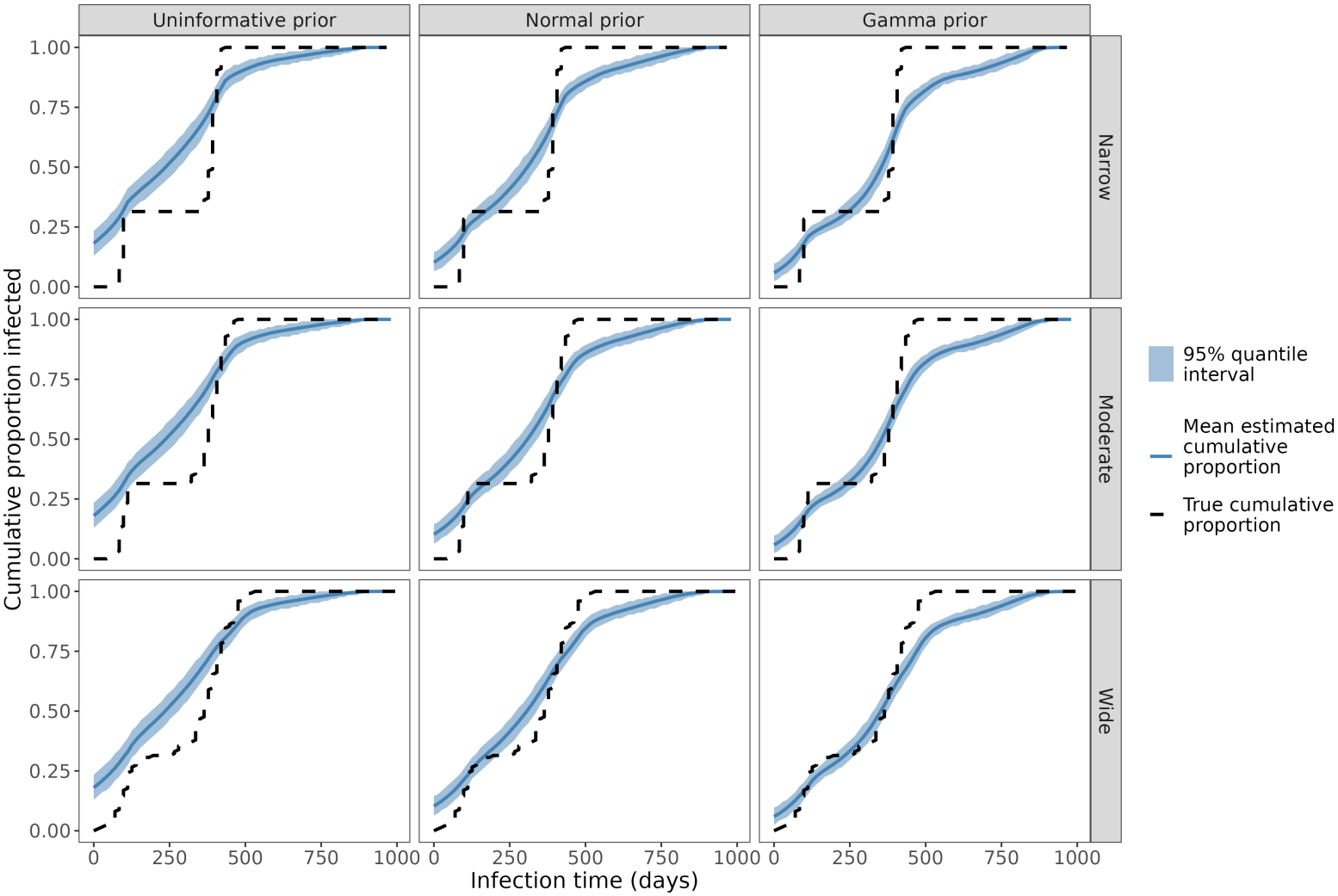
Estimated cumulative proportion of individuals infected during a simulated outbreak of typhoidal *Salmonella* across different outbreak scenarios and the different priors used to estimate *α*. Individuals from both age cohorts of the typhoid data were used to simulate and estimate the outbreak wave. The black dashed line represent the true cumulative proportion of individuals infected over the duration of the outbreak. The solid blue line and the blue ribbon represent the mean cumulative proportion infected and the 95% quantile interval of the cumulative proportion infected, respectively, both calculated from the individual posterior estimates for *α*. The results shown are computed using posterior estimates for *α* when TSI was estimated using one serological sample.

**S34 Fig.**
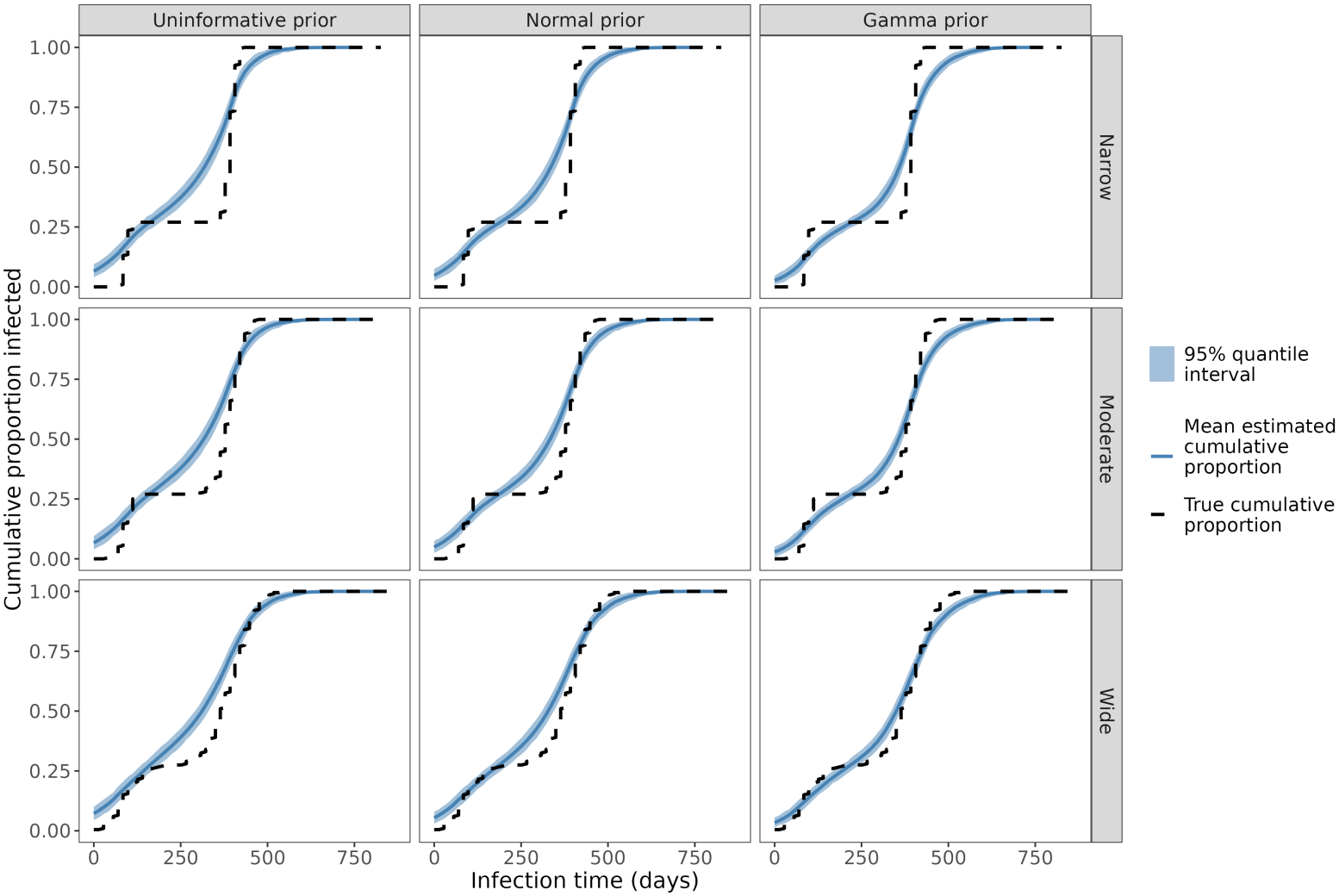
Estimated cumulative proportion of individuals infected during a simulated outbreak of a hypothetical disease across different outbreak scenarios and the different priors used to estimate *α*. Individuals from the simulated data were used to simulate and estimate the outbreak wave. The black dashed line represent the true cumulative proportion of individuals infected over the duration of the outbreak. The solid blue line and the blue ribbon represent the mean cumulative proportion infected and the 95% quantile interval of the cumulative proportion infected, respectively, both calculated from the individual posterior estimates for *α*. The results shown are computed using posterior estimates for *α* when TSI was estimated using one serological sample.

**S5 Table.**
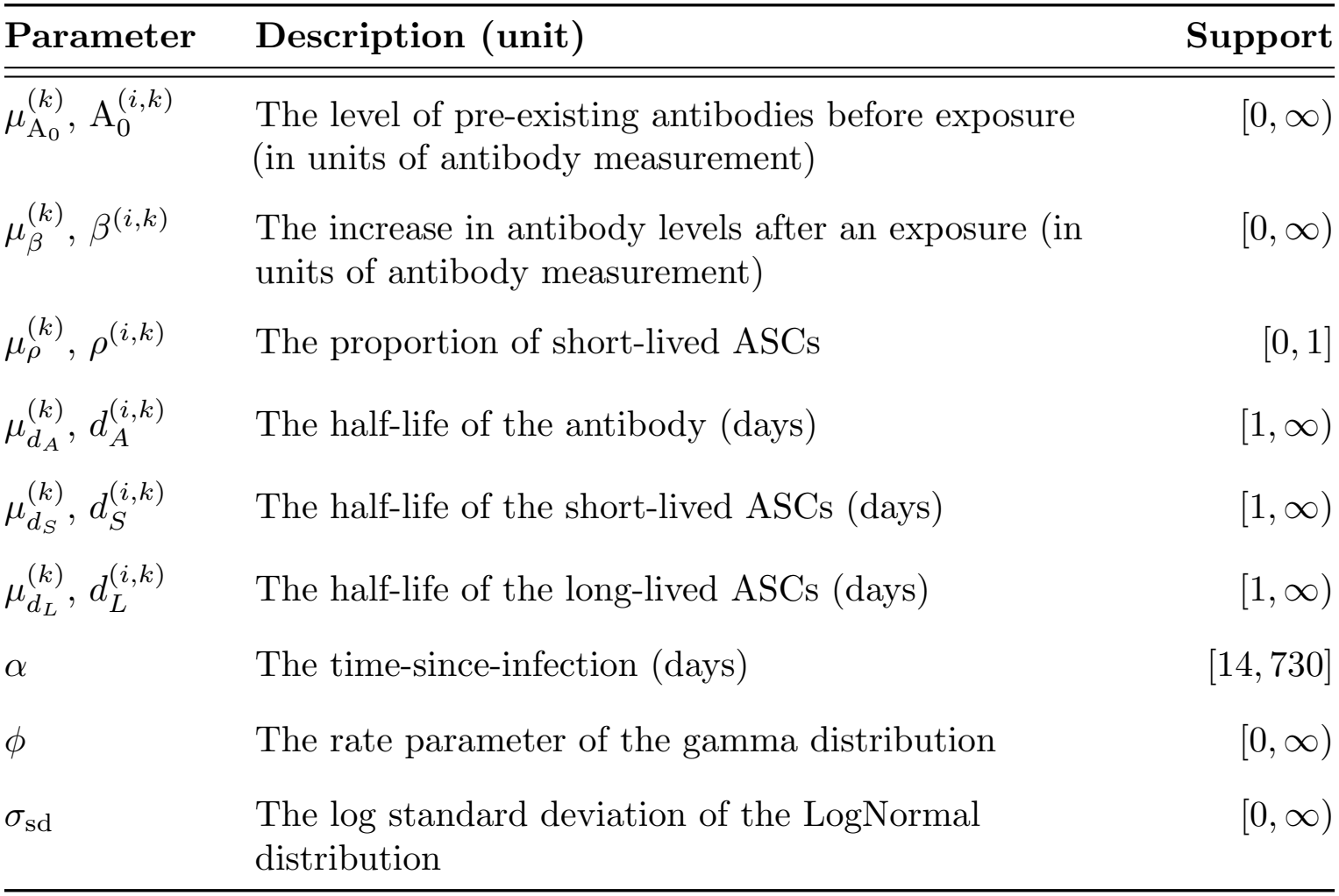
The description and support for all bi-phasic decay model parameters. Note that descriptions and support for each parameter remain the same at both a population and individual-level.

| **Parameter** | **Description (unit)** | **Support** |
|---|---|---|
| *μ*<sub>A<sub>0</sub></sub><sup>(*k*)</sup>, A<sub>0</sub><sup>(*i*,*k*)</sup> | The level of pre-existing antibodies before exposure (in units of antibody measurement) | [0, ∞) |
| *μ*<sub>*β*</sub><sup>(*k*)</sup>, *β*<sup>(*i*,*k*)</sup> | The increase in antibody levels after an exposure (in units of antibody measurement) | [0, ∞) |
| *μ*<sub>*ρ*</sub><sup>(*k*)</sup>, *ρ*<sup>(*i*,*k*)</sup> | The proportion of short-lived ASCs | [0, 1] |
| *μ*<sub>*d*<sub>*A*</sub></sub><sup>(*k*)</sup>, *d*<sub>*A*</sub><sup>(*i*,*k*)</sup> | The half-life of the antibody (days) | [1, ∞) |
| *μ*<sub>*d*<sub>*S*</sub></sub><sup>(*k*)</sup>, *d*<sub>*S*</sub><sup>(*i*,*k*)</sup> | The half-life of the short-lived ASCs (days) | [1, ∞) |
| *μ*<sub>*d*<sub>*L*</sub></sub><sup>(*k*)</sup>, *d*<sub>*L*</sub><sup>(*i*,*k*)</sup> | The half-life of the long-lived ASCs (days) | [1, ∞) |
| *α* | The time-since-infection (days) | [14, 730] |
| *ϕ* | The rate parameter of the gamma distribution | [0, ∞) |
| *σ*<sub>sd</sub> | The log standard deviation of the LogNormal distribution | [0, ∞) |

**S6 Table.** The number of model runs for each antigen combination along with summary model diagnostics for the *Plasmodium falciparum* primary infected cohort.

| **Number of antigens** | **Number of combinations** | **Median computational time (minutes)** | **Minimum ESS for** *α* | **Maximum** $\hat{R}$ |
|---|---|---|---|---|
| 1 | 364 | 1.24 | 54756.31 | 1.01 |
| 2 | 2184 | 2.41 | 38198.5 | 1.01 |
| 4 | 9660 | 5.62 | 23586.05 | 1.01 |
| 6 | 6244 | 8.92 | 11068.75 | 1.01 |
| 8 | 2856 | 12.58 | 40493.67 | 1.01 |
| 10 | 1008 | 15.92 | 46800.65 | 1.01 |
| 12 | 364 | 24.08 | 43762.72 | 1.01 |
| 13 | 28 | 30.37 | 45413.78 | 1.01 |

**S7 Table.** The number of model runs for each antigen combination along with summary model diagnostics for the *Plasmodium falciparum* previously exposed cohort.

| **Number of antigens** | **Number of combinations** | **Median computational time (minutes)** | **Minimum ESS for** *α* | **Maximum** $\hat{R}$ |
|---|---|---|---|---|
| 1 | 624 | 1.93 | 50508.46 | 1.01 |
| 2 | 3744 | 2.94 | 32818.82 | 1.01 |
| 4 | 15840 | 8.28 | 5540.688 | 1.01 |
| 6 | 9648 | 18.41 | 6278.33 | 1.01 |
| 8 | 5328 | 19.77 | 25056.11 | 1.01 |
| 10 | 2352 | 25 | 37587.89 | 1.01 |
| 12 | 624 | 33.45 | 39992.89 | 1.01 |
| 13 | 48 | 51.86 | 36272.01 | 1.01 |

**S8 Table.**
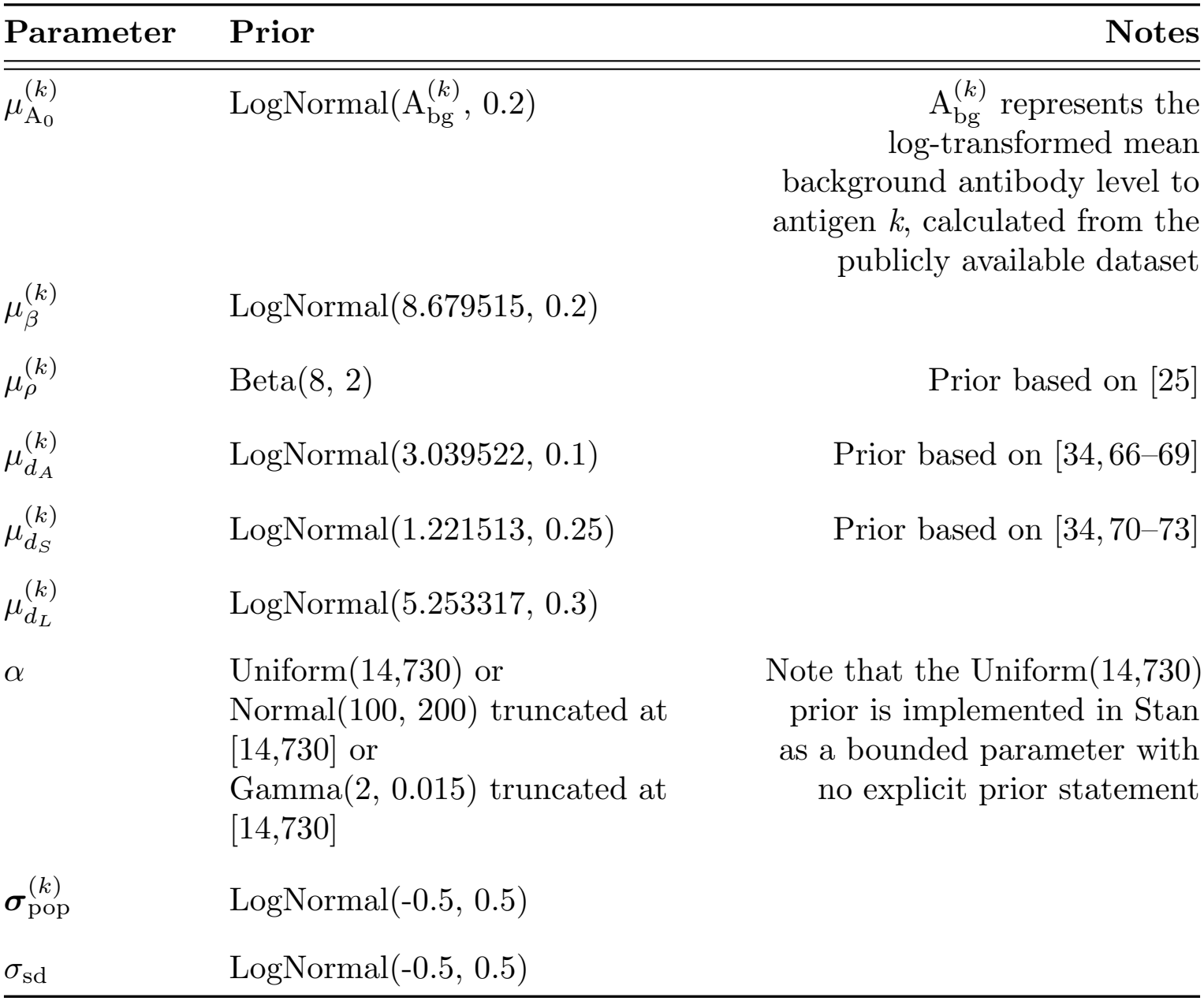
The priors for all population-level bi-phasic decay model parameters for the *P. falciparum* data.

| **Parameter** | **Prior** | **Notes** |
|---|---|---|
| *μ*<sub>A<sub>0</sub></sub><sup>(*k*)</sup> | LogNormal(A<sub>bg</sub><sup>(*k*)</sup>, 0.2) | A<sub>bg</sub><sup>(*k*)</sup> represents the log-transformed mean background antibody level to antigen *k*, calculated from the publicly available dataset |
| *μ*<sub>*β*</sub><sup>(*k*)</sup> | LogNormal(8.679515, 0.2) |  |
| *μ*<sub>*ρ*</sub><sup>(*k*)</sup> | Beta(8, 2) | Prior based on [25] |
| *μ*<sub>*d*<sub>*A*</sub></sub><sup>(*k*)</sup> | LogNormal(3.039522, 0.1) | Prior based on [34, 66–69] |
| *μ*<sub>*d*<sub>*S*</sub></sub><sup>(*k*)</sup> | LogNormal(1.221513, 0.25) | Prior based on [34, 70–73] |
| *μ*<sub>*d*<sub>*L*</sub></sub><sup>(*k*)</sup> | LogNormal(5.253317, 0.3) |  |
| *α* | Uniform(14,730) or<br>Normal(100, 200) truncated at [14,730] or<br>Gamma(2, 0.015) truncated at [14,730] | Note that the Uniform(14,730) prior is implemented in Stan as a bounded parameter with no explicit prior statement |
| ***σ***<sub>pop</sub><sup>(*k*)</sup> | LogNormal(-0.5, 0.5) |  |
| *σ*<sub>sd</sub> | LogNormal(-0.5, 0.5) |  |

**S9 Table.**
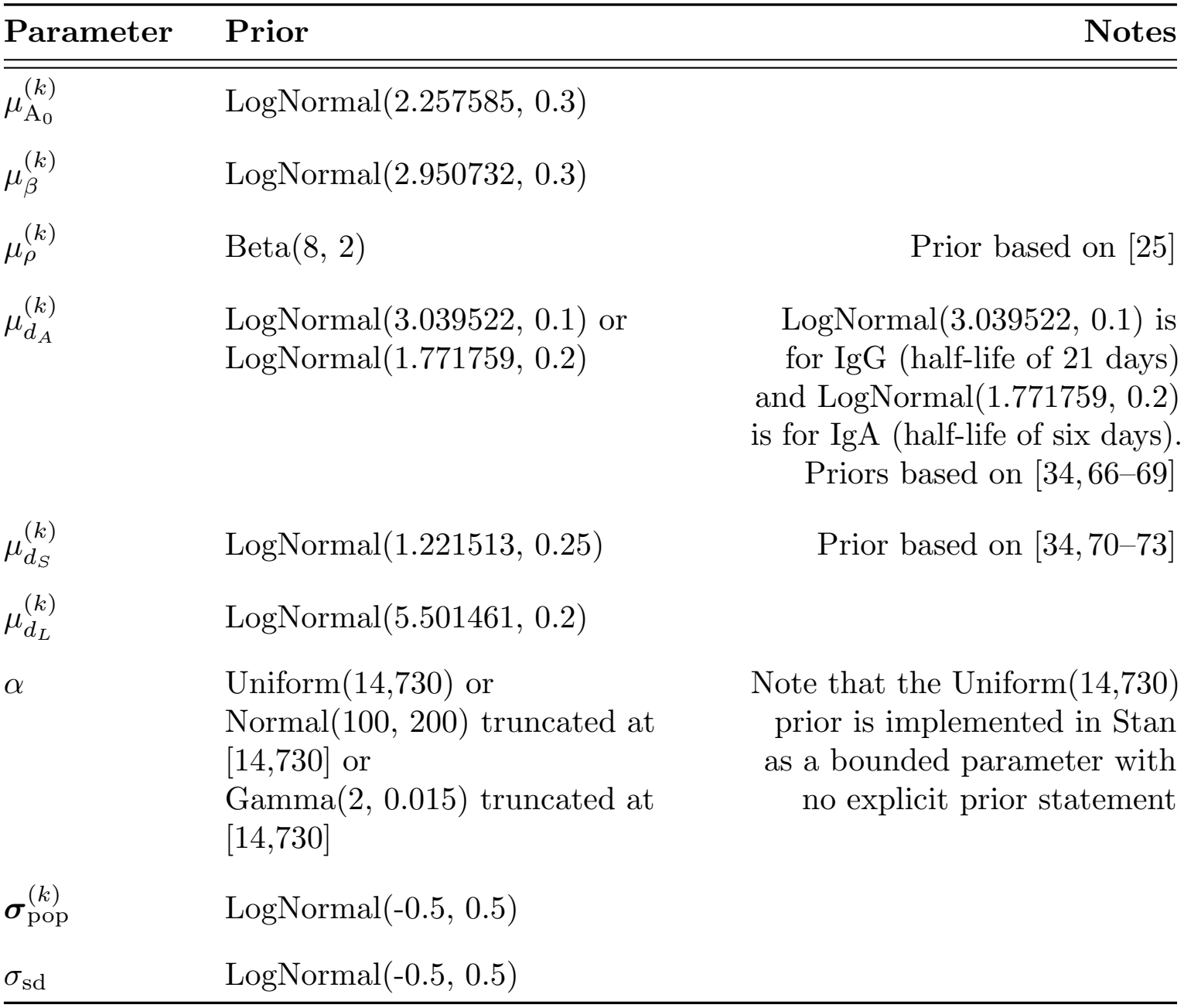
The priors for all population-level bi-phasic decay model parameters for the typhoid data.

| **Parameter** | **Prior** | **Notes** |
|---|---|---|
| *μ*<sub>A<sub>0</sub></sub><sup>(*k*)</sup> | LogNormal(2.257585, 0.3) |  |
| *μ*<sub>*β*</sub><sup>(*k*)</sup> | LogNormal(2.950732, 0.3) |  |
| *μ*<sub>*ρ*</sub><sup>(*k*)</sup> | Beta(8, 2) | Prior based on [25] |
| *μ*<sub>*d*<sub>*A*</sub></sub><sup>(*k*)</sup> | LogNormal(3.039522, 0.1) or LogNormal(1.771759, 0.2) | LogNormal(3.039522, 0.1) is for IgG (half-life of 21 days) and LogNormal(1.771759, 0.2) is for IgA (half-life of six days). Priors based on [34, 66–69] |
| *μ*<sub>*d*<sub>*S*</sub></sub><sup>(*k*)</sup> | LogNormal(1.221513, 0.25) | Prior based on [34, 70–73] |
| *μ*<sub>*d*<sub>*L*</sub></sub><sup>(*k*)</sup> | LogNormal(5.501461, 0.2) |  |
| *α* | Uniform(14,730) or<br>Normal(100, 200) truncated at [14,730] or<br>Gamma(2, 0.015) truncated at [14,730] | Note that the Uniform(14,730) prior is implemented in Stan as a bounded parameter with no explicit prior statement |
| ***σ***<sub>pop</sub><sup>(*k*)</sup> | LogNormal(-0.5, 0.5) |  |
| *σ*<sub>sd</sub> | LogNormal(-0.5, 0.5) |  |

**S10 Table.** A summary of the probability distributions used to simulate infection days for individuals during each outbreak wave.

|  | **Scenario 1<br>(narrow wave)** | **Scenario 2<br>(moderate wave)** | **Scenario 3<br>(wide wave)** |
|---|---|---|---|
| Wave 1 | Normal(100, 10) | Normal(100, 20) | Normal(100, 40) |
| Wave 2 | Normal(400, 15) | Normal(400, 35) | Normal(400, 60) |

**S11 Table.** The top antigen combinations based on their performance at estimating the TSI for the *P. falciparum* primary infected cohort using a single serological sample with an uninformative prior for TSI.

| **Number of antigens** | **Top antigen combination** | **Absolute error: median [5% quantile, 95% quantile]** |
|---|---|---|
| 1 | PFSEA1 | 122.45 [7.48, 451.18] |
| 2 | PFSEA1 + PTEX150 | 80.93 [4.96, 341.18] |
| 4 | PFSEA1 + PTEX150 + MSP1_19 + MSP10 | 56.8 [3.64, 303.37] |
| 6 | PFSEA1 + PTEX150 + MSP1_19 + MSP10 + ASP + MSRP4 | 50.87 [3.45, 272.64] |
| 8 | PFSEA1 + PTEX150 + MSP1_19 + MSP10 + ASP + MSRP4 + AMA1 + PF10_0166 | 49.11 [3.36, 259.92] |
| 10 | PFSEA1 + PTEX150 + MSP1_19 + MSP10 + ASP + MSRP4 + AMA1 + PF10_0166 + EBA175 + PF3D7_0206200 | 49.21 [3.45, 253.32] |
| 12 | PFSEA1 + PTEX150 + MSP1_19 + MSP10 + ASP + MSRP4 + AMA1 + PF10_0166 + EBA175 + PF3D7_0206200 + GAMA + PF3D7_1136200 | 52.16 [3.95, 253.63] |
| 13 | NA | 52.95 [4.13, 254.65] |

**S12 Table.** The top antigen combinations based on their performance at estimating the TSI for the *P. falciparum* previously exposed cohort using a single serological sample with an uninformative prior for TSI.

| **Number of antigens** | **Top antigen combination** | **Absolute error: median [5% quantile, 95% quantile]** |
|---|---|---|
| 1 | GAMA | 145.28 [9.89, 472.28] |
| 2 | GAMA + PTEX150 | 105.1 [6.84, 398.96] |
| 4 | GAMA + PTEX150 + MSP10 + PF3D7_1136200 | 80.74 [5.43, 348.6] |
| 6 | GAMA + PTEX150 + MSP10 + PF3D7_1136200 + MSP1_19 + MSP8 | 73.95 [5.01, 331.6737] |
| 8 | GAMA + PTEX150 + MSP10 + PF3D7_1136200 + MSP1_19 + MSP8 + MSRP4 + PF3D7_0206200 | 72.77 [4.89, 322.17] |
| 10 | GAMA + PTEX150 + MSP10 + PF3D7_1136200 + MSP1_19 + MSP8 + MSRP4 + PF3D7_0206200 + PF10_0166 + PFSEA1 | 72.23 [4.79, 320.29] |
| 12 | GAMA + PTEX150 + MSP10 + PF3D7_1136200 + MSP1_19 + MSP8 + MSRP4 + PF3D7_0206200 + PF10_0166 + PFSEA1 + AMA1 + ASP | 73.5 [4.93, 321.25] |
| 13 | NA | 74.34 [4.96, 325.24] |

**S13 Table.** The continuous ranked probability score and bias score, averaged across all individuals and samples, for the different priors placed on *α* when estimating samples with a true TSI within 12 months or over 12 months. Scores were calculated based on whether a single serological sample or two samples were used to infer TSI.

| **True time-since-infection** | **Data used to estimate TSI** | **Uninformative prior** | **Normal prior** | **Gamma prior** |
|---|---|---|---|---|
| *Continuous ranked probability score* |  |  |  |  |
| < 12 months | One sample | 40.2 | 33.34 | 35.31 |
|  | Two samples | 33.38 | 28.11 | 25.17 |
| ≥ 12 months | One sample | 51.59 | 69.6 | 105.39 |
|  | Two samples | 35.48 | 37.76 | 51.09 |
| *Bias* |  |  |  |  |
| < 12 months | One sample | 0.163 | 0.02 | -0.22 |
|  | Two samples | 0.25 | 0.18 | 0.003 |
| ≥ 12 months | One sample | -0.12 | -0.6 | -0.78 |
|  | Two samples | 0.005 | -0.2 | -0.44 |

## References

1. Cutts FT, Hanson M. Seroepidemiology: an underused tool for designing and monitoring vaccination programmes in low- and middle-income countries. Tropical Medicine & International Health. 2016;21(9):1086–1098. doi:10.1111/tmi.12737.

2. Wilson SE, Deeks SL, Hatchette TF, Crowcroft NS. The role of seroepidemiology in the comprehensive surveillance of vaccine-preventable diseases. CMAJ. 2012;184(1):E70–E76. doi:10.1503/cmaj.110506.

3. Byrne I, Wu L, Drakeley C. Sero-epidemiology: The Use of Population-Based Antibody Measures to Inform Disease Dynamics. In: Field N, Oeser C, Coltart CEM, Bailey H, Shahmanesh M, editors. Molecular Epidemiology for Infectious Diseases: An Introduction to Understanding and Interpreting Molecular Epidemiology. Cham: Springer Nature Switzerland; 2025. p. 147–181. Available from: 10.1007/978-3-031-76448-6_6.

4. World Health Organization, others. Manual for the laboratory diagnosis of measles and rubella virus infection. World Health Organization; 2007.

5. Schillie S, Murphy TV, Sawyer M, Ly K, Hughes E, Jiles R, et al. CDC guidance for evaluating health-care personnel for hepatitis B virus protection and for administering postexposure management. MMWR Recommendations and reports: Morbidity and mortality weekly report Recommendations and reports. 2013;62(RR-10):1–19.

6. Katz JM, Hancock K, Xu X. Serologic assays for influenza surveillance, diagnosis and vaccine evaluation. Expert Review of Anti-infective Therapy. 2011;9(6):669–683. doi:10.1586/eri.11.51.

7. CDC. Laboratory Testing for Epstein-Barr Virus (EBV); 2024. Available from: https://www.cdc.gov/epstein-barr/php/laboratories/index.html.

8. Chan Y, Fornace K, Wu L, Arnold BF, Priest JW, Martin DL, et al. Determining seropositivity—A review of approaches to define population seroprevalence when using multiplex bead assays to assess burden of tropical diseases. PLoS Neglected Tropical Diseases. 2021;15(6):e0009457. doi:10.1371/journal.pntd.0009457.

9. White MT, Baudemont G, Donnadieu F, Diatta AS, Sarr I, Diagne A, et al. Whose Line Is it Anyway? Defining Seropositivity Cutoffs for Infectious Disease Surveillance. The Journal of Infectious Diseases. 2025; p. jiaf537. doi:10.1093/infdis/jiaf537.

10. Usuf E, Roca A. Seroprevalence surveys in sub-Saharan Africa: what do they tell us? The Lancet Global Health. 2021;9(6):e724–e725.doi:10.1016/S2214-109X(21)00092-9.

11. Bouman JA, Riou J, Bonhoeffer S, Regoes RR. Estimating the cumulative incidence of SARS-CoV-2 with imperfect serological tests: Exploiting cutoff-free approaches. PLoS Computational Biology. 2021;17(2):e1008728. doi:10.1371/journal.pcbi.1008728.

12. Burgess S, Ponsford MJ, Gill D. Are we underestimating seroprevalence of SARS-CoV-2? BMJ. 2020;370:m3364. doi:10.1136/bmj.m3364.

13. Bangoura ST, Sidibé S, Kaba L, Mbaye A, Hounmenou CG, Diallo A, et al. Seroprevalence of seven arboviruses of public health importance in sub-Saharan Africa: a systematic review and meta-analysis. BMJ Global Health. 2024;9(10). doi:10.1136/bmjgh-2024-016589.

14. Hay JA, Minter A, Ainslie KEC, Lessler J, Yang B, Cummings DAT, et al. An open source tool to infer epidemiological and immunological dynamics from serological data: serosolver. PLOS Computational Biology. 2020;16(5):e1007840. doi:10.1371/journal.pcbi.1007840.

15. Longley RJ, White MT, Takashima E, Brewster J, Morita M, Harbers M, et al. Development and validation of serological markers for detecting recent Plasmodium vivax infection. Nature Medicine. 2020;26(5):741–749. doi:10.1038/s41591-020-0841-4.

16. Pelleau S, Woudenberg T, Rosado J, Donnadieu F, Garcia L, Obadia T, et al. Kinetics of the Severe Acute Respiratory Syndrome Coronavirus 2 Antibody Response and Serological Estimation of Time Since Infection. The Journal of Infectious Diseases. 2021;224(9):1489–1499. doi:10.1093/infdis/jiab375.

17. Rosado J, White MT, Longley RJ, Lacerda M, Monteiro W, Brewster J, et al. Heterogeneity in response to serological exposure markers of recent Plasmodium vivax infections in contrasting epidemiological contexts. PLOS Neglected Tropical Diseases. 2021;15(2):e0009165. doi:10.1371/journal.pntd.0009165.

18. Yman V, Tuju J, White MT, Kamuyu G, Mwai K, Kibinge N, et al. Distinct kinetics of antibodies to 111 Plasmodium falciparum proteins identifies markers of recent malaria exposure. Nature Communications. 2022;13(1):331. doi:10.1038/s41467-021-27863-8.

19. Jones FK, Bhuiyan TR, Muise RE, Khan AI, Slater DM, Hutt Vater KR, et al. Identifying Recent Cholera Infections Using a Multiplex Bead Serological Assay. mBio. 2022;13(6):e01900–22. doi:10.1128/mbio.01900-22.

20. Simonsen J, Mølbak K, Falkenhorst G, Krogfelt KA, Linneberg A, Teunis PFM. Estimation of incidences of infectious diseases based on antibody measurements. Statistics in Medicine. 2009;28(14):1882–1895. doi:10.1002/sim.3592.

21. Hodgson D, Hay J, Jarju S, Jobe D, Wenlock R, Silva TId, et al. serojump: A Bayesian tool for inferring infection timing and antibody kinetics from longitudinal serological data. PLOS Computational Biology. 2025;21(9):e1013467. doi:10.1371/journal.pcbi.1013467.

22. Boni MF, Mølbak K, Krogfelt KA. Inferring the Time of Infection from Serological Data. In: Handbook of Infectious Disease Data Analysis. Chapman and Hall/CRC; 2019.

23. Pepin KM, Kay SL, Golas BD, Shriner SS, Gilbert AT, Miller RS, et al. Inferring infection hazard in wildlife populations by linking data across individual and population scales. Ecology Letters. 2017;20(3):275–292. doi:10.1111/ele.12732.

24. Borremans B, Mummah RO, Guglielmino AH, Galloway RL, Hens N, Prager KC, et al. Inferring time of infection from field data using dynamic models of antibody decay. Methods in Ecology and Evolution. 2023;14(10):2654–2667. doi:10.1111/2041-210X.14165.

25. Rosado J, Pelleau S, Cockram C, Merkling SH, Nekkab N, Demeret C, et al. Multiplex assays for the identification of serological signatures of SARS-CoV-2 infection: an antibody-based diagnostic and machine learning study. The Lancet Microbe. 2021;2(2):e60–e69. doi:10.1016/S2666-5247(20)30197-X.

26. Wiens KE, Iyer AS, Bhuiyan TR, Lu LL, Cizmeci D, Gorman MJ, et al. Predicting Vibrio cholerae infection and symptomatic disease: a systems serology study. The Lancet Microbe. 2023;4(4):e228–e235.doi:10.1016/S2666-5247(22)00391-3.

27. Noviyanti R, Utami RAS, Smith L, Trianty L, Ekawati L, Sutanto E, et al. Serological Markers Predict Plasmodium vivax Relapses in Returning Indonesian Soldier Cohorts; 2026. Available from: https://www.medrxiv.org/content/10.64898/2026.06.08.26355218v1.

28. Salman HA, Kalakech A, Steiti A. Random Forest Algorithm Overview. Babylonian Journal of Machine Learning. 2024;2024:69–79. doi:10.58496/BJML/2024/007.

29. Schonlau M, Zou RY. The random forest algorithm for statistical learning. The Stata Journal. 2020;20(1):3–29. doi:10.1177/1536867X20909688.

30. Teunis P, van Eijkeren J, Ang C, van Duynhoven Y, Simonsen J, Strid M, et al. Biomarker dynamics: estimating infection rates from serological data. Statistics in Medicine. 2012;31(20):2240–2248. doi:10.1002/sim.5322.

31. Salje H, Cummings DAT, Rodriguez-Barraquer I, Katzelnick LC, Lessler J, Klungthong C, et al. Reconstruction of antibody dynamics and infection histories to evaluate dengue risk. Nature. 2018;557(7707):719–723.doi:10.1038/s41586-018-0157-4.

32. Tsang TK, Perera RAPM, Fang VJ, Wong JY, Shiu EY, So HC, et al. Reconstructing antibody dynamics to estimate the risk of influenza virus infection. Nature Communications. 2022;13(1):1557. doi:10.1038/s41467-022-29310-8.

33. Kretzschmar M, Teunis PFM, Pebody RG. Incidence and Reproduction Numbers of Pertussis: Estimates from Serological and Social Contact Data in Five European Countries. PLOS Medicine. 2010;7(6):e1000291. doi:10.1371/journal.pmed.1000291.

34. Murphy K, Weaver C. Janeway’s Immunobiology. Garland Science; 2016.

35. Xiong W, Tsang TK, Perera RAPM, Leung NHL, Fang VJ, Barr IG, et al. Biphasic Waning of Hemagglutination Inhibition Antibody Titers After Influenza Vaccination in Children. The Journal of Infectious Diseases. 2022;226(6):1022–1026. doi:10.1093/infdis/jiac117.

36. Halperin BA, Morris A, MacKinnon-Cameron D, Mutch J, Langley JM, McNeil SA, et al. Kinetics of the Antibody Response to Tetanus-Diphtheria-Acellular Pertussis Vaccine in Women of Childbearing Age and Postpartum Women. Clinical Infectious Diseases. 2011;53(9):885–892. doi:10.1093/cid/cir538.

37. Pitisuttithum P, Dhitavat J, Sirivichayakul C, Pitisuthitham A, Sabmee Y, Chinwangso P, et al. Antibody persistence 2 and 3 years after booster vaccination of adolescents with recombinant acellular pertussis monovalent aPgen or combined TdaPgen vaccines. EClinicalMedicine. 2021;37:100976. doi:10.1016/j.eclinm.2021.100976.

38. Giardina F, Romero-Severson EO, Axelsson M, Svedhem V, Leitner T, Britton T, et al. Getting more from heterogeneous HIV-1 surveillance data in a high immigration country: estimation of incidence and undiagnosed population size using multiple biomarkers. International Journal of Epidemiology. 2019;48(6):1795–1803. doi:10.1093/ije/dyz100.

39. Simonsen J, Strid M Mølbak K, Krogfelt K Linneberg A, Teunis P. Sero-epidemiology as a tool to study the incidence of Salmonella infections in humans. Epidemiology and Infection. 2008;136(7):895–902. doi:10.1017/S0950268807009314.

40. Brilleman SL, Crowther MJ, Moreno-Betancur M, Buros Novik J, Dunyak J, Al-Huniti N, et al. Joint longitudinal and time-to-event models for multilevel hierarchical data. Statistical Methods in Medical Research. 2019;28(12):3502–3515. doi:10.1177/0962280218808821.

41. Henderson R, Diggle P, Dobson A. Joint modelling of longitudinal measurements and event time data. Biostatistics. 2000;1(4):465–480. doi:10.1093/biostatistics/1.4.465.

42. Stan Development Team. RStan: the R interface to Stan; 2024. Available from: https://mc-stan.org/.

43. Yman V, White MT, Asghar M, Sundling C, Sondén K, Draper SJ, et al. Antibody responses to merozoite antigens after natural Plasmodium falciparum infection: kinetics and longevity in absence of re-exposure. BMC Medicine. 2019;17(1):22. doi:10.1186/s12916-019-1255-3.

44. Aiemjoy K, Seidman JC, Saha S, Munira SJ, Islam Sajib MS, Sium SMA, et al. Estimating typhoid incidence from community-based serosurveys: a multicohort study. The Lancet Microbe. 2022;3(8):e578–e587.doi:10.1016/S2666-5247(22)00114-8.

45. White MT, Griffin JT, Akpogheneta O, Conway DJ, Koram KA, Riley EM, et al. Dynamics of the Antibody Response to Plasmodium falciparum Infection in African Children. The Journal of Infectious Diseases. 2014;210(7):1115–1122. doi:10.1093/infdis/jiu219.

46. Liu ZSJ, Sattabongkot J, White M, Chotirat S, Kumpitak C, Takashima E, et al. Naturally acquired antibody kinetics against Plasmodium vivax antigens in people from a low malaria transmission region in western Thailand. BMC Medicine. 2022;20(1):89. doi:10.1186/s12916-022-02281-9.

47. Bongiovanni F, Conway E, Smith L, Cumming J, Mazhari R, Kiernan-Walker N, et al. Quantification of the IgG antibody response half-life for hybrid immunity to SARS-CoV-2. BMC Medicine. 2025;23(1):705. doi:10.1186/s12916-025-04490-4.

48. Kamuyu G, Tuju J, Kimathi R, Mwai K, Mburu J, Kibinge N, et al. KILchip v1.0: A Novel Plasmodium falciparum Merozoite Protein Microarray to Facilitate Malaria Vaccine Candidate Prioritization. Frontiers in Immunology. 2018;9. doi:10.3389/fimmu.2018.02866.

49. Naung MT, Martin E, Munro J, Mehra S, Guy AJ, Laman M, et al. Global diversity and balancing selection of 23 leading Plasmodium falciparum candidate vaccine antigens. PLOS Computational Biology. 2022;18(2):e1009801. doi:10.1371/journal.pcbi.1009801.

50. Barry AE, Arnott A. Strategies for Designing and Monitoring Malaria Vaccines Targeting Diverse Antigens. Frontiers in Immunology. 2014;5. doi:10.3389/fimmu.2014.00359.

51. Tajudeen YA, Oladipo HJ, Yusuff SI, Abimbola SO, Abdulkadir M, Oladunjoye IO, et al. A landscape review of malaria vaccine candidates in the pipeline. Tropical Diseases, Travel Medicine and Vaccines. 2024;10(1):19. doi:10.1186/s40794-024-00222-3.

52. Ellis RD, Sagara I, Doumbo O, Wu Y. Blood stage vaccines for Plasmodium falciparum: Current status and the way forward. Human Vaccines. 2010;6(8):627–634. doi:10.4161/hv.6.8.11446.

53. Simon AK, Hollander GA, McMichael A. Evolution of the immune system in humans from infancy to old age. Proceedings of the Royal Society B: Biological Sciences. 2015;282(1821):20143085. doi:10.1098/rspb.2014.3085.

54. Duchamp M, Sterlin D, Diabate A, Uring-Lambert B, Khourouj VGE, Mauff BL, et al. B-cell subpopulations in children: National reference values. Immunity, Inflammation and Disease. 2014;2(3):131–140. doi:10.1002/iid3.26.

55. Brito-de Sousa JP, Lima-Silva ML, Costa-Rocha IAd, Júnior LRAdO,Campi-Azevedo AC, Peruhype-Magalhães V, et al. Rhythmic profile of memory T and B-cells along childhood and adolescence. Scientific Reports. 2023;13(1):20978. doi:10.1038/s41598-023-48115-3.

56. Laurie KL, Huston P, Riley S, Katz JM, Willison DJ, Tam JS, et al. Influenza serological studies to inform public health action: best practices to optimise timing, quality and reporting. Influenza and Other Respiratory Viruses. 2013;7(2):211–224. doi:10.1111/j.1750-2659.2012.0370a.x.

57. Kateb G. type [; 2026]Available from:https://papers.ssrn.com/abstract=7629842.

58. Menezes A, Takahashi S, Routledge I, Metcalf CJE, Graham AL, Hay JA. serosim: An R package for simulating serological data arising from vaccination, epidemiological and antibody kinetics processes. PLOS Computational Biology. 2023;19(8):e1011384. doi:10.1371/journal.pcbi.1011384.

59. Ryu H, Wong WK. Design Evaluation and Optimization of Population Pharmacokinetics Model Using an R Package PopED. Mathematics. 2023;11(21):4407. doi:10.3390/math11214407.

60. Retout S, Comets E, Bazzoli C, Mentré F. Design Optimization in Nonlinear Mixed Effects Models Using Cost Functions: Application to a Joint Model of Infliximab and Methotrexate Pharmacokinetics. Communications in Statistics -Theory and Methods. 2009;38(18):3351–3368. doi:10.1080/03610920902833511.

61. Burman CF, Hamrén B, Olsson P. Modelling and simulation to improve decision-making in clinical development. Pharmaceutical Statistics. 2005;4(1):47–58. doi:10.1002/pst.153.

62. Hay JA, Routledge I, Takahashi S. Serodynamics: A primer and synthetic review of methods for epidemiological inference using serological data. Epidemics. 2024;49:100806. doi:10.1016/j.epidem.2024.100806.

63. Hay JA, Kennedy-Shaffer L, Kanjilal S, Lennon NJ, Gabriel SB, Lipsitch M, et al. Estimating epidemiologic dynamics from cross-sectional viral load distributions. Science. 2021;373(6552):eabh0635. doi:10.1126/science.abh0635.

64. Goldstein E, Dushoff J, Ma J, Plotkin JB, Earn DJD, Lipsitch M. Reconstructing influenza incidence by deconvolution of daily mortality time series. Proceedings of the National Academy of Sciences. 2009;106(51):21825–21829. doi:10.1073/pnas.0902958106.

65. Miller AC, Hannah LA, Futoma J, Foti NJ, Fox EB, D’Amour A, et al. Statistical Deconvolution for Inference of Infection Time Series. Epidemiology (Cambridge, Mass). 2022;33(4):470–479. doi:10.1097/EDE.0000000000001495.

66. Foss S, Sakya SA, Aguinagalde L, Lustig M, Shaughnessy J, Cruz AR, et al. Human IgG Fc-engineering for enhanced plasma half-life, mucosal distribution and killing of cancer cells and bacteria. Nature Communications. 2024;15(1):2007. doi:10.1038/s41467-024-46321-9.

67. Saxena A, Wu D. Advances in Therapeutic Fc Engineering – Modulation of IgG-Associated Effector Functions and Serum Half-life. Frontiers in Immunology. 2016;7. doi:10.3389/fimmu.2016.00580.

68. Morell A, Terry WD, Waldmann TA. Metabolic properties of IgG subclasses in man. The Journal of Clinical Investigation. 1970;49(4):673–680. doi:10.1172/JCI106279.

69. Grevys A, Frick R, Mester S, Flem-Karlsen K, Nilsen J, Foss S, et al. Antibody variable sequences have a pronounced effect on cellular transport and plasma half-life. iScience. 2022;25(2):103746. doi:10.1016/j.isci.2022.103746.

70. Hammarlund E, Thomas A, Amanna IJ, Holden LA, Slayden OD, Park B, et al. Plasma cell survival in the absence of B cell memory. Nature Communications. 2017;8(1):1781. doi:10.1038/s41467-017-01901-w.

71. Wilmore JR, Allman D. Here, There, and Anywhere? Arguments for and against the Physical Plasma Cell Survival Niche. The Journal of Immunology. 2017;199(3):839–845. doi:10.4049/jimmunol.1700461.

72. Moser K, Muehlinghaus G, Manz R, Mei H, Voigt C, Yoshida T, et al. Long-lived plasma cells in immunity and immunopathology. Immunology Letters. 2006;103(2):83–85. doi:10.1016/j.imlet.2005.09.009.

73. Cocco M, Stephenson S, Care MA, Newton D, Barnes NA, Davison A, et al. In Vitro Generation of Long-lived Human Plasma Cells. The Journal of Immunology. 2012;189(12):5773–5785. doi:10.4049/jimmunol.1103720.

